# Convergent evidence implicates 2-arachidonoylglycerol (2-AG) dysregulation in bipolar disorder

**DOI:** 10.64898/2026.12.14.26370444

**Authors:** Pavel Powlowski, Jaehyoung Choi, Lindsay Melhuish Beaupré, Courtney Irwin, Sofia E. Perfetto, Sadia S. Sultani, Si Won Ryoo, Mikaela K. Dimick, Alysha A. Sultan, Chiara C. Bortolasci, Bruna Panizzutti, Jérémy Bernard, Bruno Aouizerate, David Szekely, Philippe Courtet, Caroline Dubertret, Bruno Etain, Vincent Hennion, Frank Bellivier, Emmanuel Haffen, Antoine Lefrere, Emilie Olié, Mircea Polosan, Raymund Schwan, Ludovic Samalin, Paul Roux, Pierre-Michel Llorca, Januel Dominique, Romain Rey, Florian Stephan, Antoine Yrondi, FondaMental Advanced Centers of Expertise In Bipolar Disorders (FACE-BD) Collaborators, Karun K. Singh, Peter L. Carlen, Mark A. Frye, Joanna M. Biernacka, Walter Swardfager, Ameer Y. Taha, Ken Walder, Michael Berk, Marion Leboyer, Benjamin I. Goldstein, Ruth A. Ross, Ana C. Andreazza

**Affiliations:** Department of Pharmacology & Toxicology, Faculty of Medicine, University of Toronto, Toronto, Ontario, Canada; Quantitative Health Sciences, Mayo Clinic, Rochester, MN, United States of America; Department of Laboratory Medicine & Pathobiology, Temerty Faculty of Medicine, University of Toronto, Toronto, Ontario, Canada; Krembil Research Institute, University Health Network, Toronto, Ontario, Canada; Department of Pharmacology & Toxicology, University of Toronto, Ontario, Canada; Sunnybrook Research Institute, Toronto, Ontario, Canada; Department of Food Science and Technology, College of Agriculture and Environmental Sciences, University of California, Davis, California, USA; Sunnybrook Health Sciences Centre, 2075 Bayview Ave, North York, Toronto, Ontario, Canada; Centre for Youth Bipolar Disorder, Centre for Addiction and Mental Health, Toronto, ON, Canada; Deakin Institute for Mental and Physical Health and Clinical Translation (Deakin IMPACT), School of Medicine, Deakin University, Australia; Université Paris Est Créteil, INSERM U955, IMRB, Translational NeuroPsychiatry Laboratory, Créteil, France; Fondation FondaMental, Creteil, France; Centre Hospitalier Charles Perrens, Laboratoire NutriNeuro (UMR INRA 1286), Université de Bordeaux, Bordeaux, France; Pôle de Psychiatrie, Centre Hospitalier Princesse Grace, Monaco, Monaco; Department of Emergency Psychiatry and Acute Care, CHU Montpellier, IGF, Univ. Montpellier, CNRS, INSERM, Montpellier, France; 1AP-HP, Groupe Hospitalo-Universitaire AP-HP Nord, DMU ESPRIT, Service de Psychiatrie et Addictologie, Hôpital Louis Mourier, Colombes, France; Université de Paris, Inserm UMR1266, Sorbonne Paris Cité, Faculté de Médecine, Paris, France; Université Paris Cité, INSERM UMR-S 1144, Optimisation Thérapeutique en Neuropharmacologie OTeN, Paris, France; AP-HP, Groupe Hospitalo-Universitaire AP-HP Nord, DMU Neurosciences, Hôpital Fernand Widal, Département de Psychiatrie et de Médecine Addictologique, Paris, France; Département de Psychiatrie et de Médecine Addictologique, Hôpitaux Lariboisière-Fernand Widal, DMU Neurosciences, AP-HP.Nord, Université Paris Cité, Paris, France; Service de Psychiatrie de l’Adulte, CIC-1431 INSERM, CHU de Besançon, Laboratoire de Neurosciences, UFC, UBFC, Besançon, France; Pôle de Psychiatrie, Assistance Publique Hôpitaux de Marseille, Marseille, France; Université Grenoble Alpes, Inserm, U1216, CHU Grenoble Alpes, Grenoble Institut Neurosciences, Grenoble, France; Université de Lorraine, Centre Psychothérapique de Nancy, Inserm U1254, Nancy, France; Centre Hospitalier et Universitaire, Département de Psychiatrie, Université Clermont Auvergne, INSERM, Neuro-dol, UMR 1107, Clermont-Ferrand, France; Centre Hospitalier de Versailles, Service Universitaire de Psychiatrie d’Adulte et d’Addictologie, Le Chesnay, France; DisAP, MOODS team, INSERM UMR1018, CESP, Université de Versailles Saint-Quentin-En-Yvelines, Le Chesnay, France; Unité de Recherche Clinique, EPS Ville-Evrard, 93332 Neuilly-sur-Marne, France; INSERM U1028, CNRS UMR5292, Centre de Recherche en Neurosciences de Lyon, Université Claude Bernard Lyon 1, Equipe PSYR2, Centre Hospitalier Le Vinatier, Pole Est, 95 bd Pinel, BP 30039, 69678 Bron Cedex, France; Service Hospitalo-Universitaire de Psychiatrie Générale et de Réhabilitation Psycho Sociale 29G01 et 29G02, CHRU de Brest, Hôpital de Bohars, Brest, France; Department of Psychiatry, Toulouse University Hospital (CHU), Treatment Resistant Depression and Bipolar Disorder Expert Center, FondaMental Toulouse, Toulouse University, Inserm, France; Psychiatry and Psychology, Mayo Clinic, Rochester, MN, United States of America; West Coast Metabolomics Center, Genome Center, University of California Davis, Davis, CA, USA; Center for Neuroscience, University of California Davis, Davis, CA, USA; Mental Health Drug and Alcohol Services, Barwon Health, University Hospital Geelong, Geelong, Australia; AP-HP, Hôpitaux Universitaires Henri Mondor, Département Médico-Universitaire de Psychiatrie et d’Addictologie (DMUIMPACT), Créteil, France

**Author notes:** These authors contributed equally to this work (Ruth A. Ross, Ana C. Andreazza).

**Keywords:** 2-arachidonoylglycerol (2-AG), stem cells, dopamine, calcium, bipolar disorder

## Abstract

Novel targets for the treatment of bipolar disorder (BD) remain elusive. Dysregulated dopamine and calcium signaling is implicated in BD. The endocannabinoid system, an endogenous lipid signaling pathway, is a key hub which can regulate dopamine and calcium signaling. We present convergent genetic and molecular evidence from patient populations and induced pluripotent stem cell (iPSC)-derived dopaminergic neurons implicating 2-arachidonoylglycerol (2-AG), a source of unesterified arachidonic acid in dopaminergic neurons, in BD. In a cohort of youth diagnosed with BD, we demonstrate that plasma 2-AG is elevated in BD-I. Additionally, in a cohort of stable, medicated adults diagnosed with BD, we show that GWAS-derived variants in *DAGLA* (2-AG synthesis) are associated with more lifetime manic episodes. In dopamine neurons, 2-AG is elevated and accompanied by dysregulation of cannabinoid type 1 (CB1) receptor expression and mitochondrial calcium buffering downstream of CB1. Targeting 2-AG may be a viable option to modulate multiple important molecular pathways in BD.

**Teaser:** Bipolar disorder genetics, patient plasma, and iPSC-derived dopamine neuron phenotypes suggest 2-AG plays a key role in BD pathophysiology.

**Graphical Abstract:** 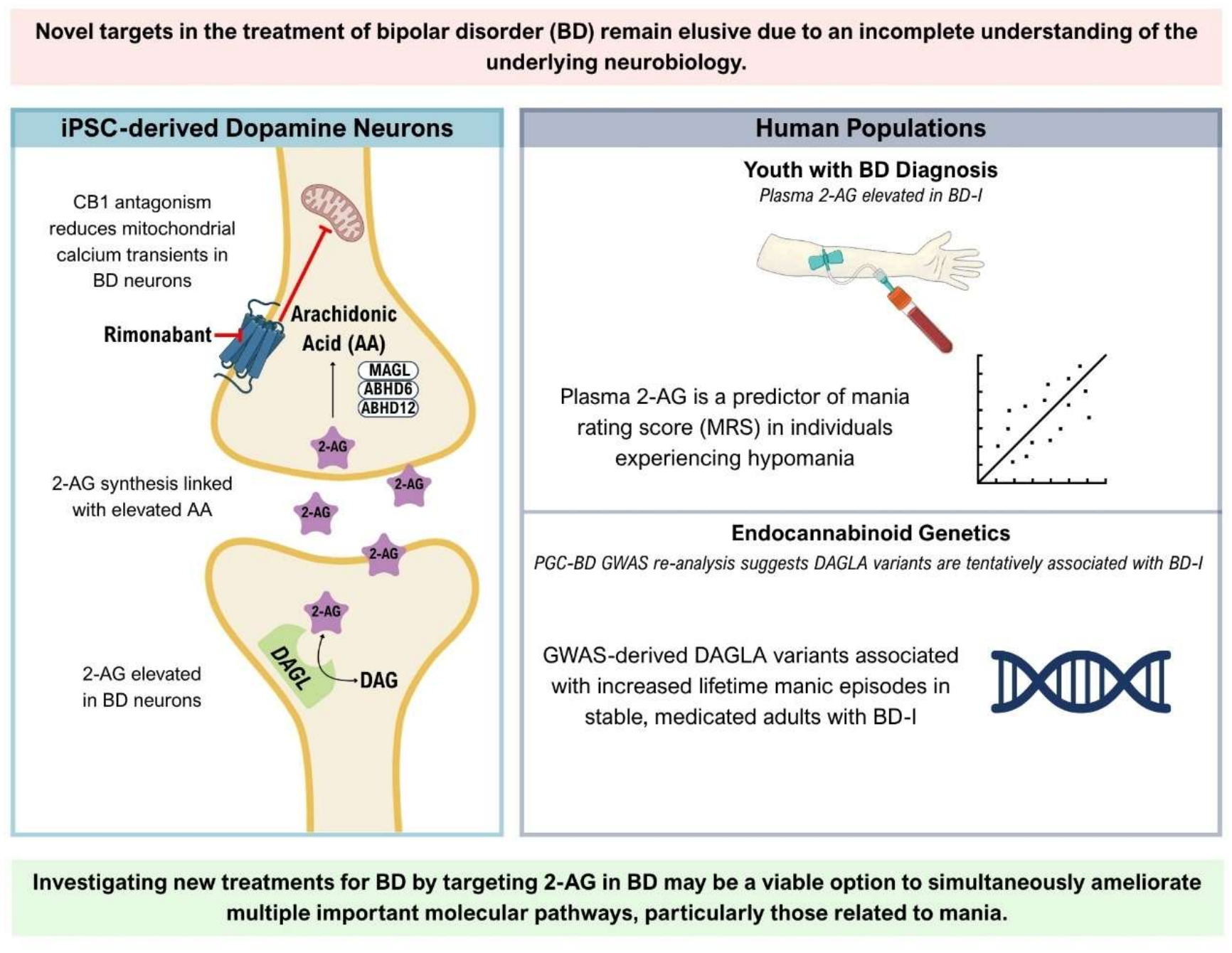

## Introduction

Bipolar disorder (BD) is a lifelong mental health condition characterized by cycles of mania/hypomania and depression (*1*). BD is categorized depending on symptoms, with the two primary diagnoses of BD-I and BD-II; BD-I involves manic episodes, or manic and depressive episodes, BD-II involves hypomanic and depressive episodes (*2*). Current treatment largely relies on lithium, anticonvulsant mood stabilizers and antipsychotics, with some use of antidepressants. However, achieving long-term remission from mood cycling remains challenging, often involving 3 or more medications (*3*). These medications are known to cause side-effects that can impact adherence (*4*). In order to further improve quality of life for individuals with BD, the development of more efficacious treatments continues to be a key priority. Ideally, a new pharmacotherapeutic approach to ameliorate mood cycling would be aimed at addressing identified neurochemical imbalances that are core to the biology of BD. Here, we demonstrate that disruption of the endocannabinoid system, specifically, 2-arachidonoylglycerol (2-AG) and its synthesizing enzyme diacylglycerol lipase α (DAGLα), forms a mechanistic link between BD genetics, dopaminergic neuron function, and calcium homeostasis that might offer a critical insight into BD biology and treatment.

One prominent theory of the neurobiology of BD is the dopaminergic hypothesis (*5, 6*). Some of the supporting evidence includes post-mortem studies of the dorsolateral prefrontal cortex (dlPFC) in humans that have reported upregulated dopamine D2 receptor mRNA expression (*6*). Human brain imaging studies have revealed an upregulation of D2 receptor density in the caudate and putamen of individuals with BD and psychosis (*6*). Vesicular monoamine transporter 2 (VMAT2) is upregulated in the thalamus and ventral brainstem of individuals with BD-I who have experienced psychosis during mania (*7*), and sex-specific changes in homovanillic acid (a dopamine metabolite) in cerebrospinal fluid have been reported across mood states (*8*).

Drugs that influence dopaminergic neurotransmission have also been associated with mania-like symptoms. Amphetamines can induce manic symptoms in a dose-dependent manner (*9*), as can other dopaminergic drugs including levodopa, the precursor to dopamine (*10*). For a long time, amphetamines were considered the gold-standard for modeling mania in rodents (*11*). Furthermore, antipsychotics which share a mechanism of action as antagonists of the D2/D3 receptor are common treatments for BD. Haloperidol, risperidone and olanzapine have larger effect sizes in treating acute mania than lithium and the mood stabilizers carbamazepine and valproate (*12*), although risperidone and olanzapine are atypical antipsychotics that also have appreciable affinity for serotonin receptors (*13, 14*). There is an accumulating evidence base suggesting that pharmacotherapeutic agents that act directly on dopamine receptors or inhibit dopamine transporter are useful in the treatment of bipolar depression (*15–17*)

Novel molecular targets for treating BD have been investigated using a combination of genetic, biochemical and molecular investigations of patient samples (blood cells, post-mortem brains) as well as brain imaging studies. One such target implicated across multiple approaches is disrupted calcium signaling. A multitude of studies in platelets, lymphocytes and lymphoblasts have demonstrated that intracellular calcium is elevated in BD (*18*). The role for disrupted calcium signaling in BD is further strengthened by genome wide association study (GWAS) hits for *CACNA1C* and *CACNB2* (*19*), genes which encode subunits of the L-type voltage-gated calcium channel (*20*), as well as identification of Gene Ontology (GO) gene sets perturbed in BD that are involved in calcium signaling (*19, 21*). Examination of post-mortem PFC from individuals with BD has also found decreased expression of genes related to calcium signaling, including *CACNA1A* and metabotropic glutamate receptor 1 (*GRM1*) (*22*). Despite this promising evidence, the use of L-type calcium channel blockers has not been particularly successful in treating BD (*23, 24*). Mitochondria, the organelle most well-known for its role in producing cellular energy in the form of adenosine triphosphate (ATP), has also been implicated in the pathophysiology of BD (*25, 26*). Interestingly, mitochondria are important reservoirs and regulators of calcium in the cell, and a finely-tuned regulation of mitochondrial calcium levels can favour efficient ATP production or cell death, depending on the level (*27*).

The endocannabinoid system (ECS) is an integral signaling hub which could connect the well reported dopaminergic dysfunction and calcium signaling dysregulation in BD. The ECS is comprised of lipid signaling molecules, biosynthesis/degradation enzymes, and receptors, which contribute to the regulation of multiple important physiological processes including cognition, memory, anxiety and more (*28*). The ECS is well-known as the molecular target for the primary psychoactive constituent of cannabis, Δ9-tetrahydrocannabinol (THC), a known risk factor in the development of psychosis (*29*). Endocannabinoids are endogenous lipids, the levels of which are maintained in a precise homeostatic balance contributing to the regulation of synaptic activity. 2-AG and anandamide (AEA) are the most well-studied endocannabinoids. 2-AG is the most abundant endocannabinoid in the brain, present in approximately 1000-fold higher concentrations than AEA (*30*), although synaptic 2-AG and AEA levels are more similar than levels seen in the whole brain (*31*).

The role of the ECS, in particular the cannabinoid type 1 (CB1) receptor, in modulating dopaminergic neurotransmission has been extensively studied. The CB1 receptor is a G protein coupled receptor expressed on various neuronal populations in the brain and is coupled primarily to G_i/o_ proteins, the activation of which results in an inhibition of adenylyl cyclase and specific voltage-gated calcium channels (*32*). Endogenous modulation of midbrain dopamine neuron activity occurs primarily through 2-AG, whereby activation of dopamine neurons induces calcium influx and mGluR activation, consequently leading to DAGL activation at the post-synapse and 2-AG production. Resultant 2-AG travels to the pre-synapse and inhibits further synaptic input to the post-synapse in a mechanism called ‘retrograde synaptic transmission’ (*33*). Beyond its role as a modulator of synaptic transmission, 2-AG is a source of arachidonic acid and related metabolites in the brain. The degradation of 2-AG by monoacylglycerol lipase (MAGL) produces unesterified arachidonic acid (*34*), which is a key precursor of neuroinflammatory prostaglandins.

The ECS has previously been implicated in BD. Early iterations of the Psychiatric Genomics Consortium (PGC) BD GWAS identified the involvement of the Kyoto Encyclopedia of Genes and Genomes (KEGG) retrograde endocannabinoid signaling pathway in BD (*35*), and a cross-disorder GWAS meta-analysis implicated *DAGLA* in BD (*36*). The protein produced by BD risk gene *ANK3*, ankyrinG, has been shown to play a role in stabilizing DAGLα at the synapse in primary cortical neurons, pointing to a clear relevant link in BD pathology (*37*). Furthermore, individuals with BD have high cannabis use disorder rates (*38*), and cannabis use in BD is associated with a decreased age of onset (*39*). There is also extensive data on the interactions between inflammation and oxidative stress, both implicated in BD, on the endocannabinoid system, and the pathophysiology of BD (*40*). Recent data in BD suggests that circulating endocannabinoids (including 2-AG) may be a state-transition biomarker from mania to euthymia (*41*). Despite these convincing leads, little is known about how endocannabinoid levels are altered in BD in the brain, and how this may affect dopamine neurobiology and calcium signaling.

In this study, we used a combined approach, which started with identifying *DAGLA* as a gene of interest by re-analyzing wave 3 PGC-BD GWAS data. We measured peripheral endocannabinoid levels in a cohort of youth diagnosed with BD, demonstrating that 2-AG is increased in individuals with BD-I, compared to both a healthy control group and individuals with BD-II. We also investigated the role of *DAGLA* variants on clinical features of medicated, clinically stable adults diagnosed with BD to understand how GWAS-derived variants impact clinical features across BD subtypes. Further, we used induced pluripotent stem cells (iPSCs) from healthy controls and individuals with BD to generate midbrain dopamine neurons and characterized neuronal identity, calcium signaling and electrical firing activity. These neurons showed differential expression of genes implicated in BD, suggesting that they are a representative model of BD neurobiology. 2-AG levels were markedly higher in iPSCs derived from BD patients, accompanied by differential carrier status of *DAGLA* variants as compared to healthy controls. We investigated how the altered ECS in BD dopamine neurons impacts arachidonic acid metabolites, as arachidonic acid levels are known to be perturbed in BD (*42*), and cyclooxygenase-2 (COX-2) is upregulated in post-mortem brains from individuals with BD (*43*). Our results provide compelling evidence that dysregulated neuronal 2-AG is a target of interest in BD, linking dopamine neurotransmission, lipid dysregulation and calcium dysfunction in the brain.

## Results

### PGC-GWAS data suggests DAGLA is implicated in BD

To investigate genetic factors related to the ECS and potentially involved in BD, we accessed summary statistics from wave 3 of the PGC-BD GWAS (*19*) to determine whether endocannabinoid-related genes were associated with BD using Multi-marker analysis of genomic annotation (MAGMA) software (Table 1). While the KEGG retrograde endocannabinoid signaling pathway was previously implicated with BD (*35*), the KEGG pathway encompasses multiple genes related to endocannabinoid synthesis and degradation. Therefore, the goal with this re-analysis was to determine which genes, if any, of the ECS are associated with BD. The GWAS dataset consists of *n* = 41 917 BD cases and *n* = 371 549 controls of European ancestry. While no genes reached the genome-wide threshold for statistical significance (*p* = 2.714*10^-6^), *DAGLA*, which encodes the alpha isoform of DAGL responsible for synthesizing 2-AG, had the strongest evidence for association with the BD phenotype of all tested genes (*p* = 2*10^-5^). This association is significant when correcting the threshold of significance for the number of genes tested (*p* = 5*10^-3^). The BD-related *DAGLA* variants were extracted and are shown in Table 1. The detected BD-associated *DAGLA* variants are intronic or located in the 3′UTR, suggesting that their functional impact may be regulatory, potentially altering DAGLα mRNA stability, splicing, or subcellular localization. Furthermore, a sub-phenotype analysis of the association of *DAGLA* with either the BD-I or BD-II phenotype was conducted. Although neither test reached the threshold for statistical significance after correction for comparison with 19 253 genes (*p* = 2.597 *10^-6^) the findings revealed that *DAGLA* variants appear to be related specifically to BD-I (*n* = 25 060 BD-I, *n* = 449 978 controls, *p* = 8.5 *10^-6^), but not BD-II (*n* = 6781 BD-II, *n* = 364 075 controls, *p* = 0.23). Taken together, these findings supported the hypothesis that the 2-AG pathway may play a role in BD, and that 2-AG dysregulation may be relevant in BD-I rather than BD-II.

**Table 1.** MAGMA results for endocannabinoid genes from Mullins et al. PGC-BD GWAS. The genome-wide threshold for significance in this analysis was set at *p* = 2.714 * 10^-6^, following a stringent multiple-testing correction for 18 426 genes across the genome. The threshold for significance after testing across 10 endocannabinoid-related genes tested is *p* = 5*10^-3^. *n* = 41 917 BD, 371 549 HC. *PTGS2* is COX-2, *MGLL* is MAGL. chr = chromosome. The second half of the table contains the top BD-related variants. MAF = minor allele frequency, gwasP = p-value associated with the specific variant in the parent GWAS study, OR = odds ratio, SE = standard error of OR, R2 = the squared correlation coefficient of the SNP with one of the independent significant SNPs, IndSigSNP = independent significant SNP associated with candidate SNP, Location = type of variant, CADD = combined annotation dependent depletion score.

| **Gene** | **chr** | **start** | **stop** | **# of SNPs** | **p-value** |  |  |  |  |  |
|---|---|---|---|---|---|---|---|---|---|---|
| **ABHD12** | 20 | 25265379 | 25381619 | 289 | 0.9361 |  |  |  |  |  |
| **ABHD6** | 3 | 58213233 | 58291420 | 283 | 0.0568 |  |  |  |  |  |
| **CNR1** | 6 | 88839583 | 88886078 | 116 | 0.5395 |  |  |  |  |  |
| **CNR2** | 1 | 24187016 | 24295549 | 223 | 0.5396 |  |  |  |  |  |
| **DAGLA** | 11 | 61437905 | 61524473 | 175 | **2.00 \* 10<sup>-5</sup>** |  |  |  |  |  |
| **DAGLB** | 7 | 6438757 | 6558821 | 446 | 0.2256 |  |  |  |  |  |
| **FAAH** | 1 | 46849937 | 46889520 | 96 | 0.0369 |  |  |  |  |  |
| **MGLL** | 3 | 1.27E+08 | 1.28E+08 | 433 | 0.0297 |  |  |  |  |  |
| **NAPEPLD** | 7 | 1.03E+08 | 1.03E+08 | 133 | 0.6561 |  |  |  |  |  |
| **PTGS2** | 1 | 1.87E+08 | 1.87E+08 | 97 | 0.6022 |  |  |  |  |  |
| **rsID** | **Ref** | **Alt** | **MAF** | **gwasP** | **OR** | **SE** | **R2** | **IndSig SNP** | **Location** | **CADD** |
| rs12805732 | G | A | 0.2903 | 1.36 * 10<sup>-5</sup> | 1.06 | 0.013 | 0.60 | rs198470 | intronic | 15.11 |
| rs198457 | C | T | 0.1909 | 2.31 * 10<sup>-6</sup> | 1.08 | 0.016 | 0.77 | rs198459 | intronic | 1.03 |
| rs2017861 | G | A | 0.2893 | 8.20 * 10<sup>-6</sup> | 1.06 | 0.013 | 0.60 | rs198470 | intronic | 3.98 |
| rs198426 | C | T | 0.3300 | 7.70 * 10<sup>-6</sup> | 1.06 | 0.012 | 0.76 | rs198470 | intronic | 0.31 |
| rs438274 | G | A | 0.3320 | 8.99 * 10<sup>-6</sup> | 1.06 | 0.012 | 0.77 | rs198470 | intronic | 1.28 |
| rs420957 | G | T | 0.3320 | 9.09 * 10<sup>-6</sup> | 1.06 | 0.012 | 0.77 | rs198470 | intronic | 1.64 |
| rs198441 | A | G | 0.3330 | 4.82 * 10<sup>-6</sup> | 1.06 | 0.012 | 0.77 | rs198470 | intronic | 3.59 |
| rs198439 | G | C | 0.3539 | 2.72 * 10<sup>-5</sup> | 0.95 | 0.012 | 0.67 | rs198470 | intronic | 2.45 |
| rs198424 | A | G | 0.3390 | 4.97 * 10<sup>-6</sup> | 1.06 | 0.012 | 0.77 | rs198470 | 3’-UTR | 6.14 |

### Peripheral endocannabinoid levels are altered in youth with a diagnosis of BD

While the observed association of *DAGLA* with the BD phenotype provides an interesting clue suggesting that 2-AG may be relevant to BD biology, investigating peripheral endocannabinoid levels in BD provides further hypothesis-generating insight into how the ECS is disrupted compared to healthy controls (HC), and across BD subtypes. We set out to investigate peripheral endocannabinoid levels in plasma samples from youth with a diagnosis of BD-I, BD-II or other specified bipolar and related disorders (OSBRD), and samples collected from HC. 2-AG, AEA and docosohexaenoyl ethanolamide (DHEA) were measured by mass-spectrometry. Demographics of the study sample, including 76 HC and 79 individuals with BD, are in Table 2. The BD group had more participants who identified as white, had a higher mean body mass index (BMI), and a higher median stage of pubertal development (Tanner stage). Endocannabinoid levels (measured in nanomolar; nM) were not normally distributed, so all endocannabinoid levels were log transformed, which marginally improved the distribution of data, although levels were still not normally distributed.

**Table 2.** Demographics of youth BD study sample.

|  | **Groups** |  | **Statistics** |  |  |
|  | Healthy Control (*n*=76) | BD Diagnosis<br>(*n*=79) | Test statistic (t/χ<sup>2</sup>/U*)* | Effect size | *p value* |
|---|---|---|---|---|---|
| Age in years<sup>†</sup> | 16.86 ± 2.00 | 17.22 ± 1.66 | 3321.5<sup>a</sup> | 0.093 | 0.25 |
| Sex (% female) | 55.3% | 65.8% | 1.810 | 0.108 | 0.18 |
| Socioeconomic status<sup>f</sup> | 54.5 ± 9.96 | 51.92 ±12.55 | 2760.5<sup>a</sup> | 0.070 | 0.39 |
| Race (% Caucasian) | 53.9% | 73.4% | 6.364 | 0.203 | **0.012** |
| Intact family<sup>g</sup> | 68.4% | 64.6% | 0.259 | 0.041 | 0.61 |
| BMI | 22.62 ± 4.96 | 24.19 ± 4.50 | 3852.5<sup>a</sup> | 0.244 | **0.002** |
| Tanner stage (1-5)<sup>b</sup> | 4.19 ± 0.73 | 4.45 ± 0.70 | 3529<sup>a</sup> | 0.196 | **0.015** |
| Tried cannabis<sup>c</sup> | 16(22.5%) | 33(56%) | 15.303<sup>**a**</sup> | 0.343 | **<0.001** |
| Lifetime cannabis use disorder<sup>d</sup> | 1(1.3%) | 8(11.1%) | NA | NA | **0.016** |
| Current cannabis use disorder<sup>e</sup> | 0(0%) | 4(5.4%) | NA | NA | 0.057 |
| **Bipolar Disorder Cohort Clinical Characteristics** |  |  |  |  |  |
| **Clinical Characteristics** |  |  |  |  |  |
| BDI/BDII/OSBRD | 31(39.2%)/21(26.6%)/27(34.2%) |  |  |  |  |
| Age of bipolar disorder onset ‡ | 15.19 ± 2.55 |  |  |  |  |
| **Lifetime Co-Morbidities** |  |  |  |  |  |
| Smoking (Yes/No) | 34(43%) |  |  |  |  |
| Major depressive disorder | 66(83.5%) |  |  |  |  |
| ADHD | 34(43%) |  |  |  |  |
| Oppositional defiant disorder | 24(30.4%) |  |  |  |  |
| Conduct disorder | 2(2.5%) |  |  |  |  |
| PTSD | 8(10.1%) |  |  |  |  |
| OCD | 18(22.8%) |  |  |  |  |
| Any anxiety<sup>h</sup> | 64(81%) |  |  |  |  |
| Substance use disorder<sup>i</sup> | 20(25.3%) |  |  |  |  |
| Any eating disorder<sup>j</sup> | 28(35.4%) |  |  |  |  |
| **Mood Symptom Severity** |  |  |  |  |  |
| Current manic symptoms | 9.57 ± 11.28 |  |  |  |  |
| Current depression symptoms | 16.52 ± 10.81 |  |  |  |  |
| Most severe lifetime manic symptoms ⁂ | 32.35 ± 8.97 |  |  |  |  |
| Most severe lifetime depressive symptoms ⁑ | 29.92 ± 11.10 |  |  |  |  |
| **Lifetime Treatment History**<sup>k</sup> |  |  |  |  |  |
| SGA | 61(77.2%) |  |  |  |  |
| Lithium | 21(26.6%) |  |  |  |  |
| Divalproex | 4(5.1%) |  |  |  |  |
| Lamotrigine | 21(26.6%) |  |  |  |  |
| SSRI antidepressants | 37(46.8%) |  |  |  |  |
| Non-SSRI antidepressants | 15(19%) |  |  |  |  |
| Stimulants | 19(24.1%) |  |  |  |  |
| Psychiatric hospitalization | 39(49.4%) |  |  |  |  |

<sup>**a**</sup> Mann-Whitney U test used as the assumption of normality was violated.
<sup>**b**</sup> n = 75 for HC, n = 78 for BD
<sup>**c**</sup> n = 71 for HC, n = 59 for BD
<sup>**d**</sup> n = 72 for BD
<sup>**e**</sup> n = 74 for BD
<sup>f</sup> Higher values for socioeconomic status (Hollingshead-Redlich scale) indicate higher educational level and occupation.
<sup>g</sup> Intact family is defined as living with both natural parents.
<sup>h</sup> Any anxiety disorder includes generalized anxiety disorder, social phobia, separation anxiety disorder, agoraphobia, panic disorder, and/or anxiety disorder not otherwise specified.
<sup>i</sup> Substance use disorders includes recreational alcohol/drug abuse/dependence, and prescription medication abuse/dependence.
<sup>j</sup> Any eating disorder includes anorexia nervosa, bulimia nervosa, and/or eating disorder not otherwise specified.
<sup>k</sup> Numbers do not sum to the sample size because participants could be taking more than 1 class of medication.
† Significant difference between BD-II and OSBRD (comparison between BD-I, BD-II, BD-OSBRD)
‡ Significant difference between BD-I and OSBRD (comparison between BD-I, BD-II, BD-OSBRD)
⁂ Significant difference between BD-I and BD-II/OSBRD (comparison between BD-I, BD-II, BD-OSBRD
⁑ Significant difference between BD-I and BD-II
Note: Values for all continuous variables are written as mean ± SD, categorical variables are written as *n* (% within group). Effect sizes are shown as Cohen’s d for independent sample t test, Cramer’s V for chi-squared test, correlation coefficient (r) for Mann-Whitney U test. Group comparisons with “NA” for test statistic and effect size were compared using Fisher’s exact test due to small sample size.
BD=bipolar disorder; OSBDR=other specified bipolar and related disorders; SD=standard deviation; SES=socioeconomic status; ADHD=attention deficit hyperactivity disorder; PTSD=post-traumatic stress disorder; OCD=obsessive-compulsive disorder; SSRI=selective serotonin reuptake inhibitor; SGA=second-generation antipsychotic.

An unadjusted comparison of endocannabinoid levels between HC and BD revealed no significant differences in DHEA levels between groups (HC: mean rank = 72.41, BD: mean rank = 80.38, *p* = 0.279) (Fig. 1A); however, AEA was significantly lower in BD (HC: mean rank = 85.72, BD: mean rank = 70.57, *, *p* = 0.021) (Fig. 1B), and 2-AG was significantly higher in BD (HC: mean rank = 68.30, BD: mean rank = 87.33, **, *p* = 0.008) (Fig. 1C). To further stratify the study population, an analysis of covariance (ANCOVA) was used to investigate endocannabinoid levels across HC versus each BD subtype, taking age, sex, BMI and tanner stage into account as covariates. Age, sex and BMI were covariates determined *a priori*, as they are known to influence peripheral endocannabinoid levels (*44–46*). The inclusion of Tanner stage as a covariate was based on the difference in pubertal stage between the HC and BD participants and known changes in the endocannabinoid system during development(*47*). A Quade nonparametric ANCOVA was used for DHEA and AEA subtype analysis, as ANCOVA residuals violated the assumption of normality, and adjusting DHEA levels for BMI violated the assumption of homoscedasticity (Table S1).

**Figure 1.**
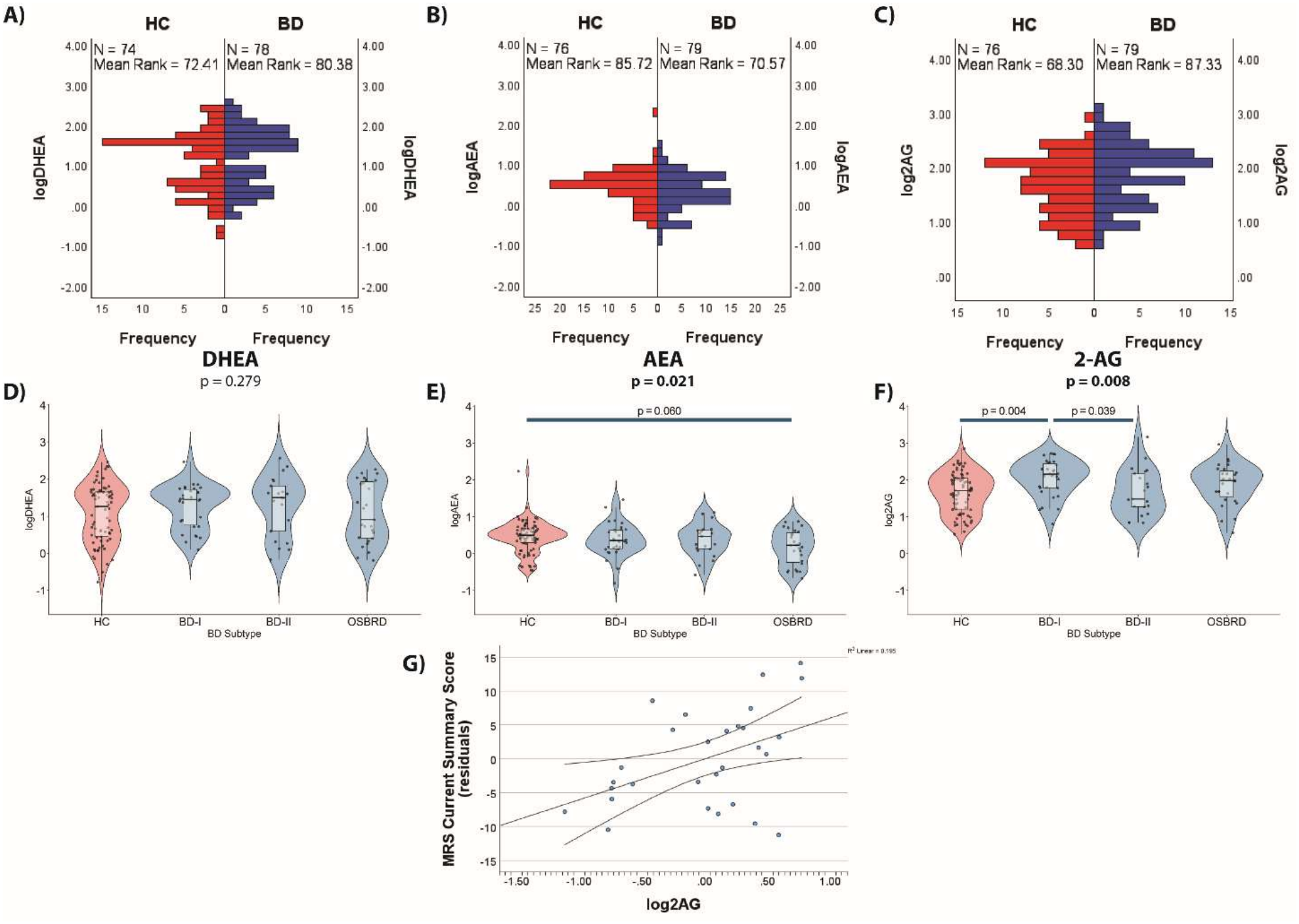
Endocannabinoid levels in youth with a diagnosis of BD as compared to HC. Comparison of endocannabinoid levels in plasma of HC and individuals with a diagnosis of BD. **A)** log-DHEA levels in HC vs. BD. **B)** log-AEA levels in HC vs. BD. **C)** log-2-AG levels in HC vs. BD. As plasma endocannabinoid levels were not normally distributed, a Mann-Whitney U test was used to evaluate differences between groups. Data is presented as a frequency histogram indicating the number of individuals with each range of plasma endocannabinoid levels. **D)** log-DHEA levels across HC and BD subtypes. **E)** log-AEA levels across HC and BD subtypes. **F)** log-2-AG levels across HC and BD subtypes. Data for BD subtype analysis is shown here according to raw log transformed nanomolar (nM) plasma endocannabinoid concentrations within each subgroup, i.e. not estimated marginal means. p-values indicated in D,E are derived from a Quade non-parametric ANCOVA followed by post-hoc pairwise comparisons using Bonferroni correction, and p-values in F are derived from a one-way ANCOVA followed by post-hoc pairwise comparisons using Bonferroni correction, after adjustment for age, sex, BMI, and Tanner stage. n = 3 individuals were removed from DHEA analysis as plasma levels were below the limit of detection. **G)** Partial regression plot representing relationship between current MRS score residuals after adjusting for age, sex and BMI and log-2-AG levels in n = 28 individuals experiencing clinically significant manic symptoms at the time of blood sampling (MRS ≥12). Confidence bands represent the 95% confidence interval for the predicted mean MRS value.

There was no statistically significant difference in DHEA levels across BD subtypes (F(3,146) = 0.226, *p* = 0.878) (Fig. 1D). There was no statistically significant difference in AEA levels across BD subtypes (F(3,149) = 2.250, *p* = 0.085), however a post-hoc pairwise comparison revealed that AEA was lower in OSBRD compared to HC (t = 2.594, *, *p* = 0.01), although this effect did not survive Bonferroni correction (*p*_Bonferroni_ = 0.060) (Fig. 1E). 2-AG levels were significantly different across groups (F(3, 145) = 5.287, **, *p* = 0.002), and Bonferroni-corrected pairwise comparisons revealed that 2-AG levels were higher in BD-I as compared to HC and BD-II (HC vs. BD-I: **, *p* = 0.004, BD-I vs. BD-II: *, *p* = 0.039) (Fig. 1F). As race was significantly different between HC and BD groups, 2-AG levels were adjusted for race (white vs. non-white) alongside age, sex, BMI and tanner status, and revealed that there was still a statistically significant difference in 2-AG levels across BD subtype (F(3, 144) = 5.204, **, *p* = 0.002), with Bonferroni corrected pairwise comparisons confirming a difference between HC and BD-I (**, *p* = 0.004), and BD-I and BD-II (*, *p* = 0.041). Adjusting AEA levels for race as an added covariate did not result in statistically significant changes across BD subtypes (F(3,149) = 1.372, *p* = 0.254), although the difference between HC and OSBRD was marginally smaller (t = 1.990, *p* = 0.048, p_Bonferroni_ = 0.288). DHEA levels were not statistically different across BD subtypes after adjusting for race (F(3,146) = 0.330, *p* = 0.803). No outliers were removed from plasma endocannabinoid analysis, however difference in fits (DFFITS) was used to identify influential points for each endocannabinoid within the whole study cohort following adjustment for age, sex, BMI and tanner stage. Sensitivity testing was conducted by removing influential points and re-analyzing group differences (Fig. S1). The trends for DHEA (F(3,140) = 0.634, *p* = 0.594) and AEA (F(3,140) = 2.404, *p* = 0.07) remained the same, while 2-AG (F(3, 139) = 7.800, *p* < 0.001) was significantly higher in BD-I as compared to HC (*p* < 0.001) and BD-II (*p* = 0.001), and 2-AG levels in OSBRD were significantly higher than BD-II (*p* = 0.044)(Fig. S1F). Within the BD group, there were also no significant differences in DHEA, AEA, or 2-AG levels between individuals without a history of ever using cannabis, or those who reported using cannabis within their lifetime (Fig. S2). Subtype differences were generally stable following sensitivity analysis for the inclusion of covariates (Table S1, S2).

In individuals who were currently experiencing clinically significant manic symptoms (Mania Rating Score (MRS) ≥ 12, *n* = 28), a linear regression model was used to assess the relationship between 2-AG and MRS. Log-2-AG was a significant predictor of MRS (unstandardized B = 5.13, standardized beta = 0.436, *t* = 2.519, *, *p* = 0.018), and this relationship was intact in a model including age, sex, BMI and log-2-AG levels as predictors of MRS (unstandardized B = 6.601, standardized beta = 0.543, *t* = 2.439, *, *p* = 0.023), suggesting that higher peripheral 2-AG levels are associated with higher MRS scores. This relationship is represented through a partial regression of current MRS after adjusting for age, sex and BMI versus log-2-AG levels (Fig. 1G). This effect was lost when including tanner stage as an additional predictor (log-2-AG unstandardized B = 3.626, standardized beta = 0.318, *t* = 1.328, *p* = 0.198). While the inclusion of four predictors for MRS risks overfitting the relationship between predictors and the dependent variable, log-2-AG was a significant predictor of current MRS scores with the inclusion of age and sex as covariates (log-2-AG unstandardized B = 6.043, standardized beta = 0.514, *t* = 2.439, *, *p* = 0.022) or with the inclusion of age and BMI as covariates (log-2-AG unstandardized B = 5.267, standardized beta = 0.448, *t* = 2.161, *p* = 0.04). log-AEA levels were not a significant predictor of current MRS in individuals experiencing hypomania at the time of blood sampling. Sensitivity testing for the inclusion of covariates for linear regression analysis is seen in Table S3.

### Genetic variants in DAGLA are associated with a higher number of lifetime manic episodes

Given the evidence gathered so far on 2-AG perturbations associated with BD, we were interested in determining if *DAGLA* variants that were associated with BD were also associated with any markers of severity in BD subtypes. Clinical data from a cohort of stable, medicated adults with a diagnosis of BD (*n* = 307 BD-I, *n* = 310 BD-II, *n* = 41 BD-not otherwise specified [BD-NOS]) from France (FACE-BD network, France) was accessed to evaluate the association of genotype for each of the *DAGLA* variants (0, 1 or 2 copies of the alternative allele) and BD subtype with number of lifetime manic episodes, number of lifetime depressive episodes, number of lifetime mixed episodes, number of lifetime hypomanic episodes, age of onset of symptoms, Young Mania Rating Scale (YMRS) at time of clinic admission, or Montgomery Åsberg Depression Rating Scale (MADRS) at time of clinic admission. Covariates for each endpoint were determined by assessing demographic differences across groups, and by evaluating independent variables which correlated with the endpoint of interest. Demographics of the study cohort are listed in Table 3, and included covariates for each endpoint are in Table S4. Linear regression models were generated with each dependent variable (clinical outcome) as a function of the genotype under an additive genetic inheritance model, and the included covariates. The association between genotype and dependent variables were evaluated separately within each BD group (BD-I, BD-II, BD-NOS), and p-values for all 24 SNP * type comparisons within each clinical endpoint were adjusted for multiple comparisons using Benjamini Hochberg FDR correction. Two individuals in the BD-I subtype group had >20 manic episodes in a lifetime and were removed from further analysis. These values were top-coded in the database, and may reflect a unique BD phenotype (rapid cycling).

**Table 3.** FACE-BD cohort demographics.

|  | **Groups** |  |  | **Statistics** |  |  |
|  | **BD-I<br>(n = 307)** | **BD-II<br>(n = 310)** | **BD-NOS<br>(n = 41)** | **Test Statistic (H/χ<sup>2</sup>)** | **Effect Size** | **p-value** |
|---|---|---|---|---|---|---|
| **Age in years<sup>a, b</sup>** | 34.0 ± 10.9 | 33.9 ± 11.8 | 35.2 ± 13.2 | 0.467 | -0.002 | 0.792 |
| **Sex (% female)<sup>c</sup>** | 58.63% | 65.80% | 63.41% | 3.807 | 0.076 | 0.149 |
| **BMI<sup>a,d</sup>** | 25.8 ± 5.12 | 25.1 ± 5.21 | 24.3 ± 5.51 | 6.893 | 0.008 | **0.032** |
| **Clinical Characteristics** |  |  |  |  |  |  |
| **Age of Onset<sup>a,e</sup>** | 21.9 ± 7.61 | 21.5 ± 8.51 | 23.3 ± 11.3 | 2.66 | 0.001 | 0.265 |
| **Disease Years<sup>a,e</sup>** | 12.1 ± 9.37 | 12.7 ± 9.77 | 11.1 ± 8.88 | 1.276 | -0.001 | 0.529 |
| **Tried Cannabis<sup>f</sup>** | 80<br>(28.9%) | 60<br>(22.1%) | 6<br>(17.1%) | 4.632 | 0.089 | 0.099 |
| **Smoking (Yes/No)<sup>g</sup>** | 178<br>(61.6%) | 167<br>(55.3%) | 18<br>(50%) | 3.376 | 0.073 | 0.185 |
| **Mood Symptom Severity** |  |  |  |  |  |  |
| **Current YMRS<sup>a,h</sup>** | 2.20 ± 3.52 | 2.46 ± 3.55 | 2.12 ± 2.16 | 4.793 | 0.004 | 0.091 |
| **Current MADRS<sup>a,i</sup>** | 8.48 ± 7.98 | 12.7 ± 9.91 | 9.51 ± 9.14 | 30.079 | 0.043 | **2.94\* 10<sup>-7</sup>** |

**<sup>a</sup>** A kruskal-wallis test was used as the assumption of normality was violated.
**<sup>b</sup>** n = 307 for BD-I, n = 309 for BD-II
**<sup>c</sup>** n = 308 for for BD-II
**<sup>d</sup>** n = 293 for BD-I, n = 305 for BD-II, n = 38 for BD-NOS
**<sup>e</sup>** n = 296 for BD-I, n = 295 for BD-II, n = 38 for BD-NOS
**<sup>f</sup>** n = 277 for BD-I, n = 272 for BD-II, n = 35 for BD-NOS
**<sup>g</sup>** n = 289 for BD-I, n = 302 for BD-II, n = 36 for BD-NOS
**<sup>h</sup>** n = 306 for BD-I, n = 306 for BD-II, n = 41 for BD-NOS
**<sup>i</sup>** n = 306 for BD-I, n = 308 for BD-II, n = 41 for BD-NOS
Note: Values for all continuous variables are written as mean ± SD, categorical variables are written as *n* (% within group). Effect sizes are shown as η<sup>2</sup> for Kruskal-wallis test, Cramer’s V for chi-squared test.
BD=bipolar disorder; BD-NOS =bipolar disorder not otherwise specified; SD=standard deviation.

rs12805732 was positively associated with the number of manic episodes in a lifetime in BD-I (β = 0.354, 95% CI = 0.115 – 0.594, *p* = 0.0038, FDR-adjusted *p* = 0.031). A similar trend was observed for rs198441 (β = 0.374, 95% CI = 0.146 – 0.601, *p* = 0.0013, FDR-adjusted *p* = 0.024) and rs198426 (β = 0.355, 95% CI = 0.130 – 0.580, *p* = 0.002, FDR-adjusted *p* = 0.024) (Fig. 2). The number of years of disease duration (current age – age of onset), sex and BMI were used as covariates for lifetime manic episodes. Full results from linear modeling of the association of *DAGLA* variants with lifetime manic across BD subtypes are available in Table S5. All individuals included in the FACE-BD cohort are of European ancestry, thus SNP associations were not adjusted for the potential confounding effect of ancestry (Fig S3). No other markers of severity were associated with *DAGLA* genotype.

**Figure 2.**
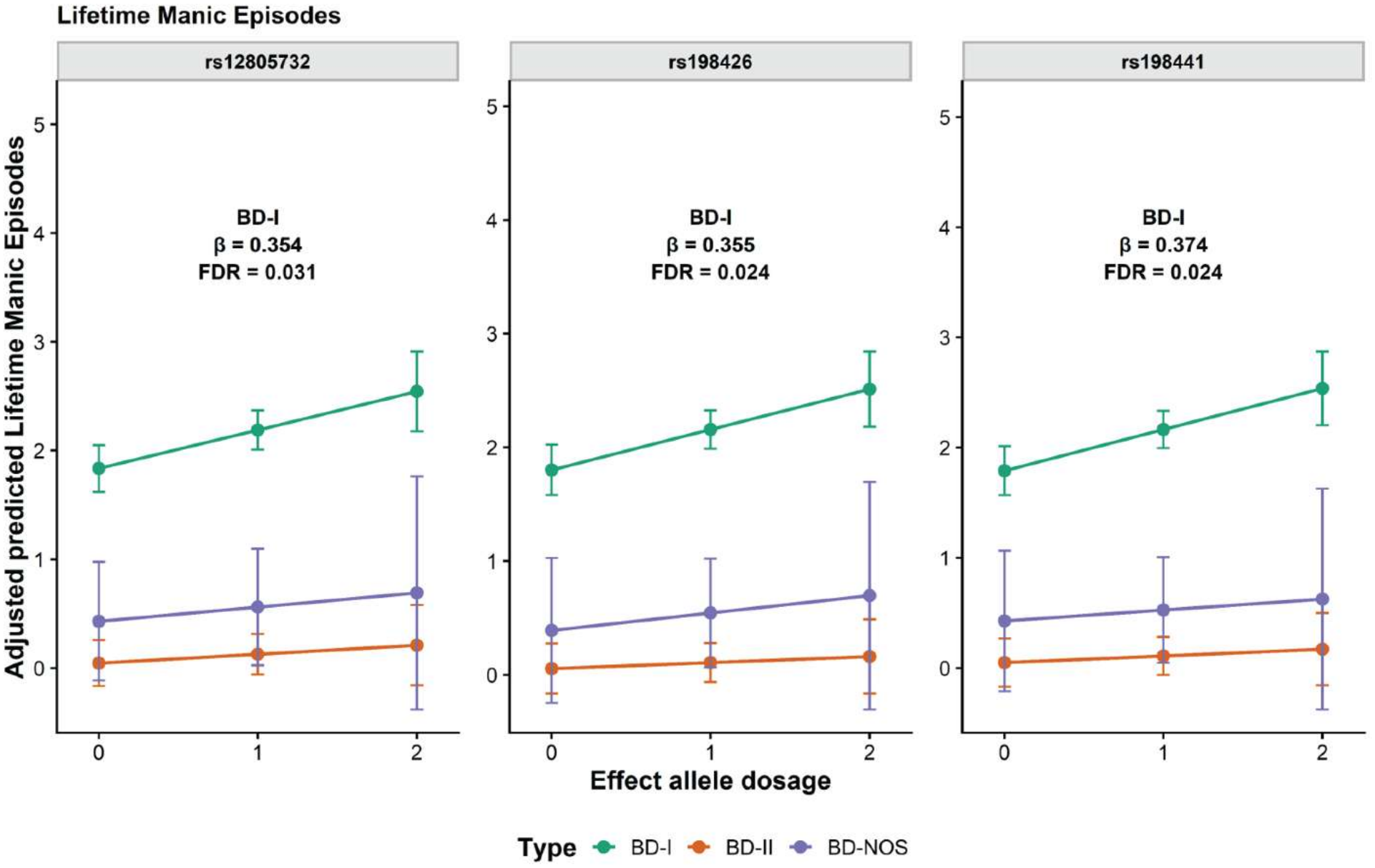
Identification of GWAS-derived *DAGLA* variants associated with lifetime manic episodes in FACE-BD cohort. Variants with a significant association between alternative allele carrier status and number of lifetime manic episodes. Data is represented as estimated marginal means after accounting for disease duration (current age – age of onset), sex and BMI as covariates. *n* = 268 complete cases for BD-I, *n* = 264 complete cases for BD-II (n = 263 for rs12805732), *n* = 35 complete cases for BD-NOS. Points represent adjusted predicted mean lifetime manic episodes with 95% confidence intervals. Two individuals with >20 manic episodes in a lifetime were removed from further analysis from the BD-I subtype group.

### iPSC-derived dopaminergic neurons recapitulate known BD gene expression changes

In order to explore the neurobiology of the ECS in dopaminergic neurons, a set of *n* = 3 iPSC lines from individuals with BD and *n* = 3 iPSC lines from HC were employed to generate dopaminergic neurons. All iPSC lines used were generated from age-matched female donors. Two BD iPSC lines were from individuals with a diagnosis of BD-I, and one line was from an individual with a diagnosis of BD-II. Patient demographics for iPSC lines used in experiments are available in Table S6. Patients were recruited through the IMPACT Institute (Deakin University and Barwon Health, Geelong, Australia) by Dr. Michael Berk and Dr. Ken Walder. These iPSC lines have been used in other work done by our research group (*48*).

Whole genome sequencing data was used to verify the presence of *DAGLA* variants in the patient samples used to generate iPSCs (Table S7). In the initial patient sample set, two healthy control lines (HC 2 and HC 3) carried two copies of the alternative allele at rs198439, while one healthy control line (HC 4) carried one copy of the alternative allele of all nine *DAGLA* variants. One of the BD lines (BD 1) carried two copies of the alternative allele for all variants except rs198439. One line (BD 2) carried a mixture of one and two copies of the alternative allele for all variants except rs198439. The final line (BD 3) carried one copy of the alternative allele for all nine *DAGLA* variants. Despite passing quality control measurements, HC 3 did not differentiate into neuronal lineages well, and was therefore not included in iPSC experiments. HC 3 was replaced with another HC line generated from commercially-available PBMCs from an anonymous female donor (HC 1), although whole genome sequencing was not available to validate variant carrier status for this line.

Dopaminergic neurons were generated using a modified small molecule protocol (*49*). Neurons were matured to day in-vitro (DIV) 30, and the expression of midbrain markers NURR1 and FOXA2 (Fig. 3A) was quantified using immunofluorescence. Although FOXA2 expression was relatively weak at this maturation stage, NURR1 expression was robust. Quantification of NURR1 expression revealed no differences between HC and BD neurons (Fig. 3B), and there was likewise no difference in the number of neurons co-expressing NURR1 and FOXA2 (Fig. 3C). At DIV50, expression of TH, VGLUT2 and NEUN (Fig. 3D) was quantified in dopaminergic neurons. Nearly 100% of cells expressed NEUN, a marker of post-mitotic neurons (Fig. 3E). Neurons also robustly expressed VGLUT2 and TH. TH and VGLUT2 co-expression in NEUN-positive cells was not significantly different between HC and BD (Fig. 3F). The number of NEUN-positive cells expressing only TH (Fig. 3G) or VGLUT2 (Fig. 3H) was higher in HC neurons, although these increases were not significantly different compared to BD neurons. Representative images for positive neuron characterization are in Figure S4 and Figure S5. There were no significant differences in the percentage of neurons expressing low, mid, or high levels of TH (Fig. S5D).

**Figure 3.**
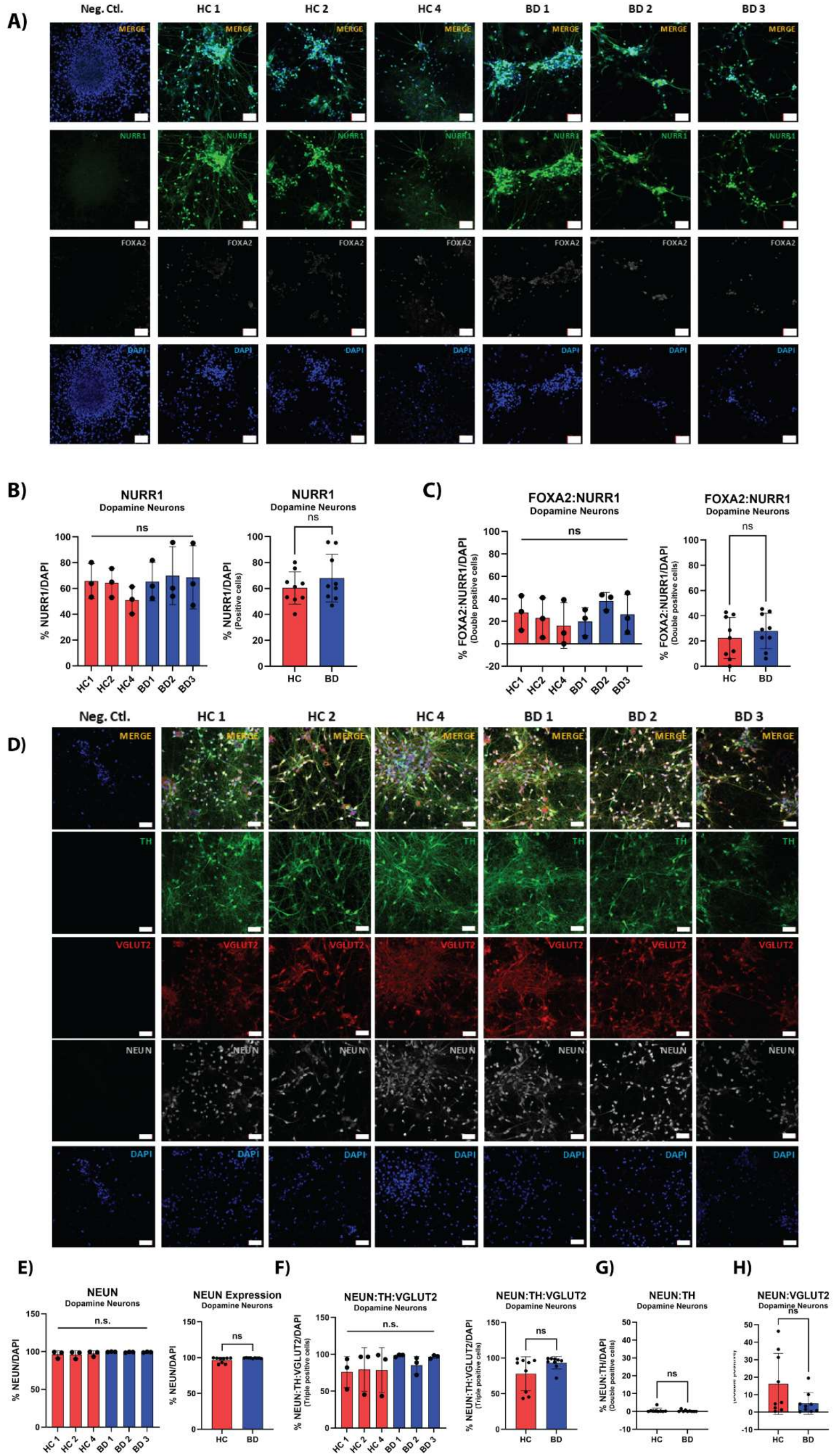
Dopamine neuron marker characterization. Dopaminergic neurons were fixed at ∼ DIV 30 and stained for FOXA2 and NURR1 expression, or ∼ DIV 50 and stained for TH, VGLUT2 and NEUN expression. **A)** Representative images of NURR1 and FOXA2 from each iPSC line, scale bar represents 50 μm. **B)** Quantified percent cells expressing NURR1, as a ratio of NURR1 detection to number of nuclei (DAPI) in individual cell lines, and as a grouped HC vs. BD comparison. **C)** Quantified percent cells co-expressing FOXA2 and NURR1, as a ratio of FOXA2 and NURR1 co-detection to the number of nuclei in individual cell lines, and as a grouped HC vs. BD comparison. **D)** Representative images of TH, VGLUT2 and NEUN staining from each iPSC line. Scale bar represents 50 μm. **E)** Quantified percent cells expressing NEUN, as a ratio of NEUN detection to number of nuclei (DAPI) in individual cell lines, and as a grouped HC vs. BD comparison. **F)** Quantified percent cells co-expressing TH, VGLUT2 and NEUN, as a ratio of TH, VGLUT2 and NEUN co-detection to the number of nuclei in individual cell lines, and as a grouped HC vs. BD comparison. **G)** Quantified percent cells co-expressing TH and NEUN, as a ratio of TH and NEUN co-detection to the number of nuclei in a grouped HC vs. BD comparison. **H)** Quantified percent cells co-expressing VGLUT2 and NEUN, as a ratio of VGLUT2 and NEUN co-detection to the number of nuclei in a grouped HC vs. BD comparison. Each point represents the average of *n* = 3 images of one independent neuronal differentiation plated on one coverslip (*n* = 1 biological replicate) across *n* = 3 biological replicates per iPSC line. Negative controls represent secondary antibody-only staining. Individual cell line comparisons were tested for differences using a one-way ANOVA. HC vs. BD cell line comparisons were tested for differences using an unpaired t-test. Error bars represent mean ± S.D.

Electrical activity of neuronal cultures was assessed using a multi-electrode array (MEA) between DIV 42-55. Measurements were made in regular neuronal culture media without supplementation to enhance firing rates, or co-culture with glial cells. The weighted mean firing rate (normalized to the number of active electrodes per well) was not significantly different between HC and BD neurons (Fig. 4A). The inter-spike interval coefficient of variation (ISI CV), a metric which evaluates the regularity of recorded spikes, was significantly lower in BD neurons than in HC neurons (Fig. 4B, *, *p* < 0.05), suggesting that BD neurons fire at a more regular rate than HC neurons. In neurons where bursting events were recorded, defined as ≥ 5 spikes within a ≤ 100 msec inter-spike interval, the number of spikes per burst was significantly lower in BD neurons than in HC neurons (Fig. 4C, *, *p* < 0.05). There were no significant differences in the number of active electrodes, average burst duration, average burst frequency, average inter-burst interval, or the inter-burst interval coefficient of variance (IBI CV) (Fig. S6). Representative raster plots are seen in Fig. 4D.

**Figure 4.**
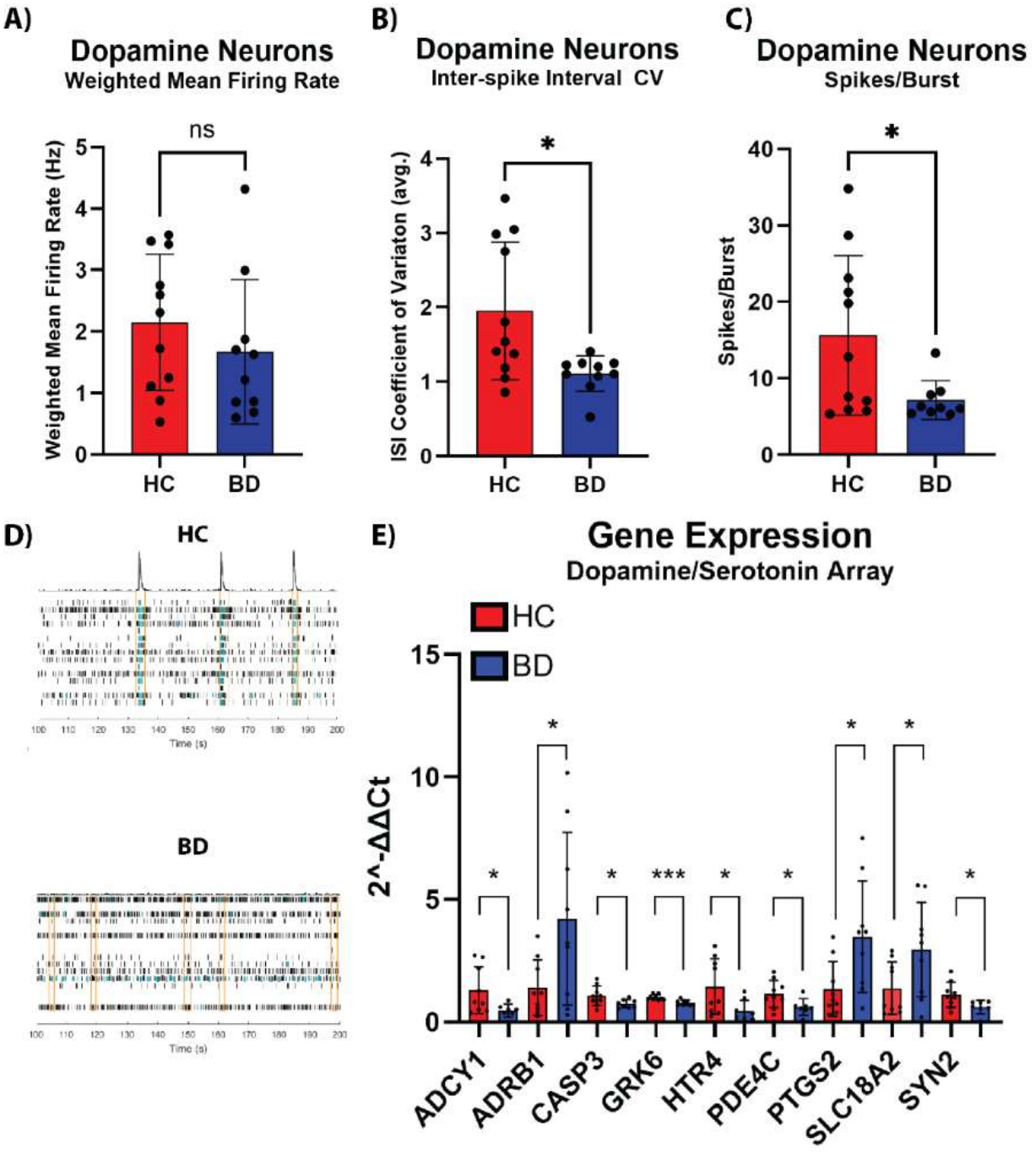
Characterization of electrical firing properties and dopamine/serotonin related gene expression patterns in iPSC-derived dopamine neurons. **A)** Weighted mean firing rate of compiled HC vs. BD dopamine neurons. **B)** Inter-spike interval coefficient of variation (ISI CV) of compiled HC vs. BD dopamine neurons. **C)** Number of spikes per burst of compiled HC vs. BD dopamine neurons in wells where bursting was recorded, defined as ≥ 5 bursts with a ≤ 100 msec inter-spike interval. Each data point for MEA represents the average values of *n* = 3 – 9 technical replicates recorded per plate, with a minimum of *n* = 3 independent neuronal differentiations per line (*n* = 5 biological replicates for HC1, *n* = 4 for BD2). Neurons were recorded between DIV 42 – 55. MEA properties were compared using a two-tailed t-test, * = *p* ≤ 0.05. No outliers were removed from MEA data. **D)** Representative raster plots of MEA recording from time +100 to +200 seconds. Yellow boxes indicate synchronous activity across electrodes. Teal dashes indicate recorded bursts. **E)** Gene expression profiles for genes which were significantly differently expressed in a qPCR-based panel of 84 dopamine and serotonin related genes as compared to the expression of five housekeeping genes. Data represents *n* = 1 technical replicate per biological replicate, with *n* = 3 independent neuronal differentiations (biological replicates) per cell line. Data represents mean ± S.D. Outliers for gene expression panel were removed using Rout (Q = 1.0%) following fold-change calculations (2^-ΔΔCt). Gene expression was compared using a two-tailed t-test, * = *p* ≤ 0.05, *** = *p* ≤ 0.001.

Gene expression was measured in dopamine neurons using a Qiagen RT2 profiler array consisting of 84 genes related to dopamine and serotonin biology. Shown here (Fig. 4E) are the genes which were significantly up or down-regulated in BD neurons, with the ΔCt values for all tested genes available in table S8. The genes which were upregulated in BD neurons are *ADRB1* (beta-1 adrenergic receptor) (*p* < 0.05, *), *PTGS2* (cyclooxygenase-2, COX-2) (*p* < 0.05, *), and *SLC18A2* (vesicular monoamine transporter 2, VMAT2) (*p* < 0.05, *). The genes which were downregulated in BD neurons are *ADCY1* (adenylyl cyclase 1) (*p* < 0.05, *), *CASP3* (caspase 3) (*p* < 0.05, *), *GRK6* (G protein-coupled receptor kinase 6) (*p* < 0.001, ***), *HTR4* (5-hydroxytryptamine receptor 4) (*p* < 0.05, *), *PDE4C* (cAMP-specific 3’,5’-cyclic phosphodiesterase 4C) (*p* < 0.05, *), and *SYN2* (synapsin II) (*p* < 0.05, *). These gene expression results suggest that these dopaminergic neurons recapitulate the increased expression of *PTGS2* (COX-2) and *SLC18A2* (VMAT2) associated with BD from human studies (*7, 43*). There were no significant differences in gene expression of markers of dopamine neuron identity, including tyrosine hydroxylase (*TH*), catechol-O-methyltransferase (*COMT*), or *DOPA* decarboxylase (*DDC*).

### 2-AG is increased and CB1 gene expression is decreased in BD neurons

2-AG levels were measured in neuronal culture supernatant using an enzyme-linked immunosorbent assay (ELISA) and normalized to total protein content per well. 2-AG was significantly higher in BD neuron media than in media collected from HC neurons (Fig. 5A, *, *p* < 0.05). To validate these findings, cell pellets were used to measure total 2-AG in neuronal cell bodies via mass spectrometry. 2-AG levels were significantly higher in BD neurons than in HC neurons (Fig. 5B, **, *p* < 0.01). AEA levels were measured in parallel with 2-AG in dopamine neurons using mass spectrometry, however AEA was not present at sufficient levels to be detectable in two million neurons. Notably, this does not reflect an inability to detect AEA, as AEA was successfully measured in human plasma used as a control sample to verify functionality of the technique. Changes to 2-AG levels were not accompanied by alterations to expression of *DAGLA* (Fig. 5C) and *DAGLB* (Fig. 5D), with no significant differences in gene expression observed between BD dopamine neurons and HC. However, expression of *CNR1* (Fig. 5E), the gene encoding the CB1 receptor, was significantly decreased in BD dopamine neurons as compared to HC (**, *p* < 0.01).

**Figure 5.**
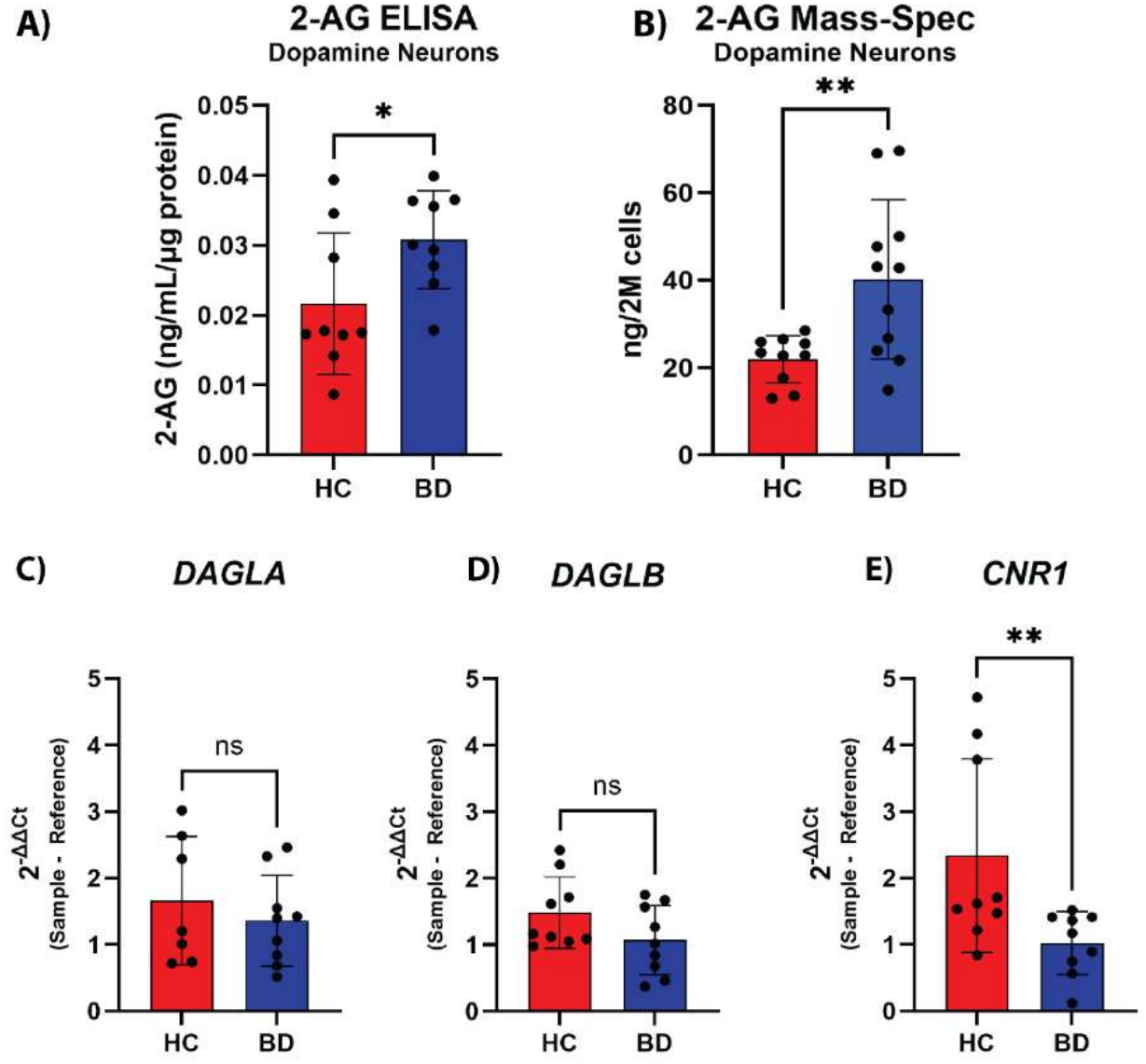
2-AG levels and endocannabinoid gene expression in dopamine neurons. **A)** 2-AG levels in neuronal cell culture media, normalized to the total protein content per well. Each data point represents the average of *n* = 3 technical replicates, with *n* = 3 independent neuronal differentiations (biological replicates) used per cell line. Neurons were assayed between DIV 88 – 113. **B)** 2-AG levels in cell pellets, measured by mass-spectrometry. Each data point represents one independent neuronal differentiation, with ≥ 3 differentiations per cell line. Neurons for mass spectrometry were assayed between DIV 47 – 60. One outlier was removed (Grubbs’, alpha = 0.05). An unpaired two-tailed t-test was used to test significance, * = *p* ≤ 0.05, ** = *p* ≤ 0.01. Error bars indicate mean ± S.D. **C)** *DAGLA* gene expression in dopamine neurons. **D)** *DAGLB* gene expression in dopamine neurons. **E)** *CNR1* gene expression in dopamine neurons. Samples were normalized to the ΔCt value for a reference cDNA sample to account for inter-assay variability. RNA was extracted from neurons at DIV 60 – 73. An unpaired two-tailed t-test was used to test for significance for *DAGLA* and *DAGLB*, a Mann-Whitney test was used to compare *CNR1* expression as the assumption of normality was violated, ** = *p* ≤ 0.01. Two outliers were removed from HC *DAGLA* data (Rout, Q = 1.0%). Each data point represents the average of *n* = 3 technical replicates, with *n* = 3 independent neuronal differentiations tested per cell line. Error bars indicate mean ± S.D.

### Arachidonic acid-related lipids are upregulated in BD dopamine neurons

As 2-AG, a known source for neuronal arachidonic acid *in-vivo*, and COX-2 gene expression were both upregulated in BD neurons, mass spectrometry was used to measure levels of unesterified arachidonic acid and a panel of 140 arachidonic acid-derived lipid mediators in HC and BD dopamine neurons. A heat map was generated using the detected lipids to compare HC and BD neurons (Fig. 6A). The measured lipids which were detected are indicated in table S9. After multiple testing correction (Benjamini Hochberg), it was revealed that 28 lipid mediators, including arachidonic acid, were higher in BD dopamine neurons (*q* < 0.05). Notably, the lipids detected were primarily metabolites of CYP450 metabolism, including the epoxyeicosatrienoic acids (EETs), the hydroxyeicosatetranoic acids (HETEs) and hydroxyeicosapentanoic acids (HEPEs). While PGE2, a metabolite of COX-2, was detected in neurons, levels were very low and there was no difference between HC and BD neurons.

**Figure 6.**
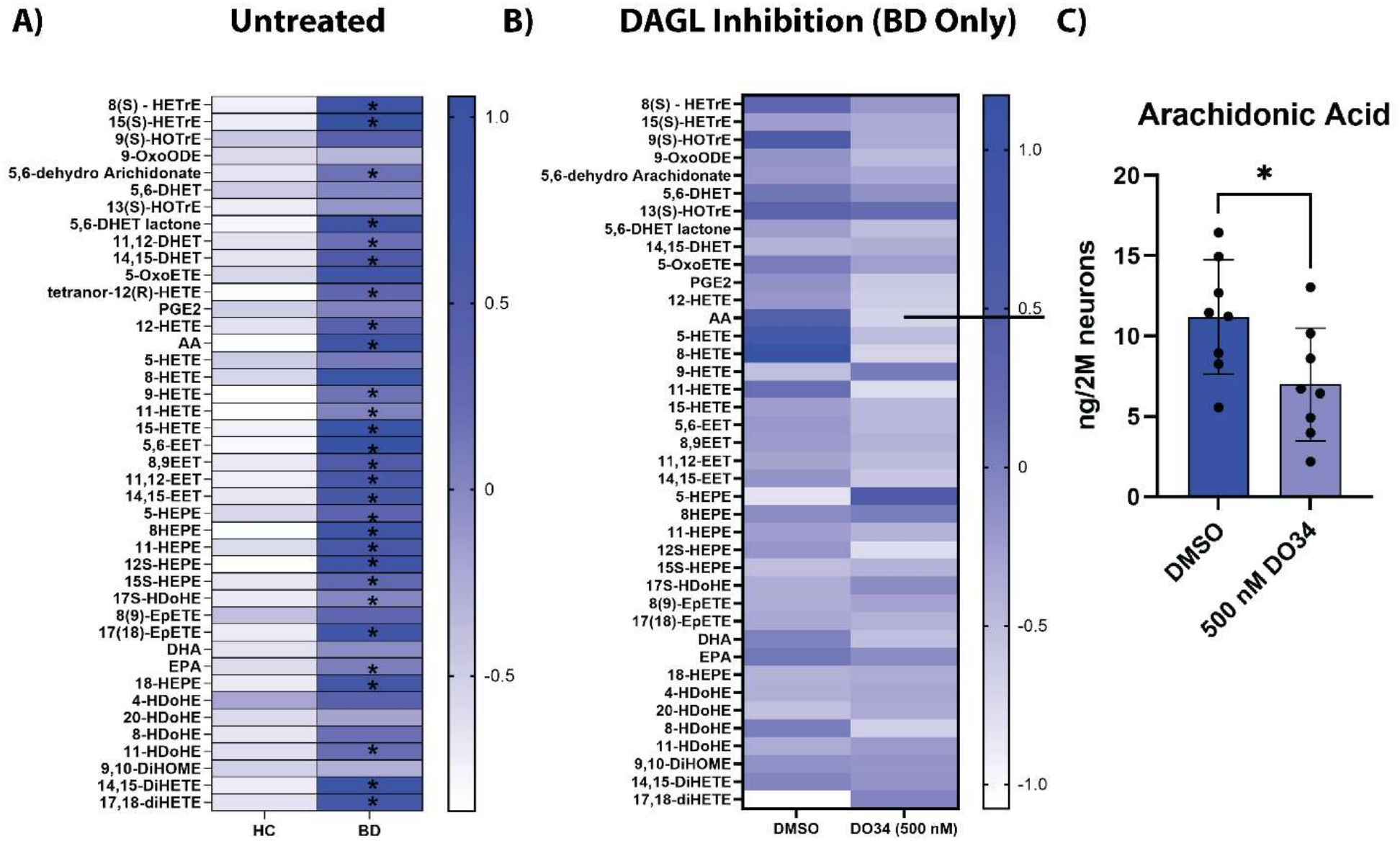
Arachidonic acid-related lipids in dopamine neurons. Mass spectrometry results for a panel of arachidonic acid-related lipids in dopamine neurons. **A)** A comparison of detected arachidonic acid-related lipids in HC (left column) versus BD (right column) dopamine neurons, * = *q < 0.05*. **B)** A comparison of BD neurons treated with 0.1% DMSO (left column) versus 500 nM DO34 (DAGL inhibitor, right column) for 8 hours. Heat maps were generated by calculating a Z-score for each lipid. Data represents *n* = 3 independent neuronal differentiations per cell line and drug condition. Differences in lipid levels were tested using Benjamini Hochberg FDR correction (Q = 0.05) for multiple t-tests. **C)** Arachidonic acid levels in BD neurons treated with 0.1% DMSO and 500 nM DO34. An unpaired two-tailed t-test was used to test for significance, * = *p* < 0.05. One outlier (BD2, replicate 1) was removed from DO34-treated arachidonic acid mediator lipid panel using principal component analysis.

Next, we tested the hypothesis that inhibiting the production of 2-AG by our gene of interest, DAGL, would influence levels of arachidonic acid-derived lipids in BD neurons. BD neurons were exposed to an eight-hour treatment using 500 nM of DO34, an irreversible and selective DAGL inhibitor (*50*), or vehicle (DMSO) (Fig. 6B). Outlier analysis using a principal components analysis (PCA) resulted in the removal of one sample from further analysis (Figure S4). Although there were no lipid changes associated with DO34 treatment that survived multiple testing correction, unesterified arachidonic acid levels were significantly lower in DO34-treated neurons than in vehicle treated neurons (Fig. 6C)(*, *p* < 0.05). 8-HETE was also significantly lower following DO34 treatment (*, *p* < 0.05), however the measured 8-HETE levels ranged from 0.001-0.003ng/2 million cells, resulting in a very small window to accurately detect changes to 8-HETE.

### CB1-mediated mitochondrial calcium buffering is altered in BD

To determine if dysregulation of 2-AG levels could affect mitochondrial physiology, mitochondrial calcium was measured using Rhod-2, a mitochondrial calcium indicator dye, in live neurons. Neurons were treated with either vehicle (DMSO) or with 1 μM of rimonabant (rim), a CB1 receptor inverse agonist, for 30 min and a baseline recording was taken. Neurons were then treated with vehicle or 200 nM 2-AG for 5 min, and a second recording was taken (Fig. 7). A two-way ANOVA was used to compare the effects of health status and drug treatment condition on mitochondrial calcium content, calculated as area under the curve (AUC) of the F/F_0_ trace, where F_0_ represents the second minute of the baseline recording. There was a statistically significant interaction between the effects of health status (HC or BD) and drug treatment condition (F(2,627)= 7.009, *p* = 0.001). Main effects analysis revealed that health status (*p* <0.0001) and drug treatment condition (*p* = 0.0108) were associated with mitochondrial calcium content. Post-hoc comparisons revealed that mitochondrial calcium content following rimonabant treatment and exposure to 2-AG was increased in HC neurons (*p* < 0.001), but not in BD neurons as compared to the DMSO condition (Fig. 7A). 2-AG treatment by itself did not significantly reduce mitochondrial calcium content. Between-groups, the mitochondrial calcium content was higher in DMSO treated HC neurons than BD neurons (*p* < 0.05), while the rim + 2-AG mitochondrial calcium content was also higher in HC neurons as compared to BD rim + 2-AG treated neurons (p < 0.0001).

**Figure 7.**
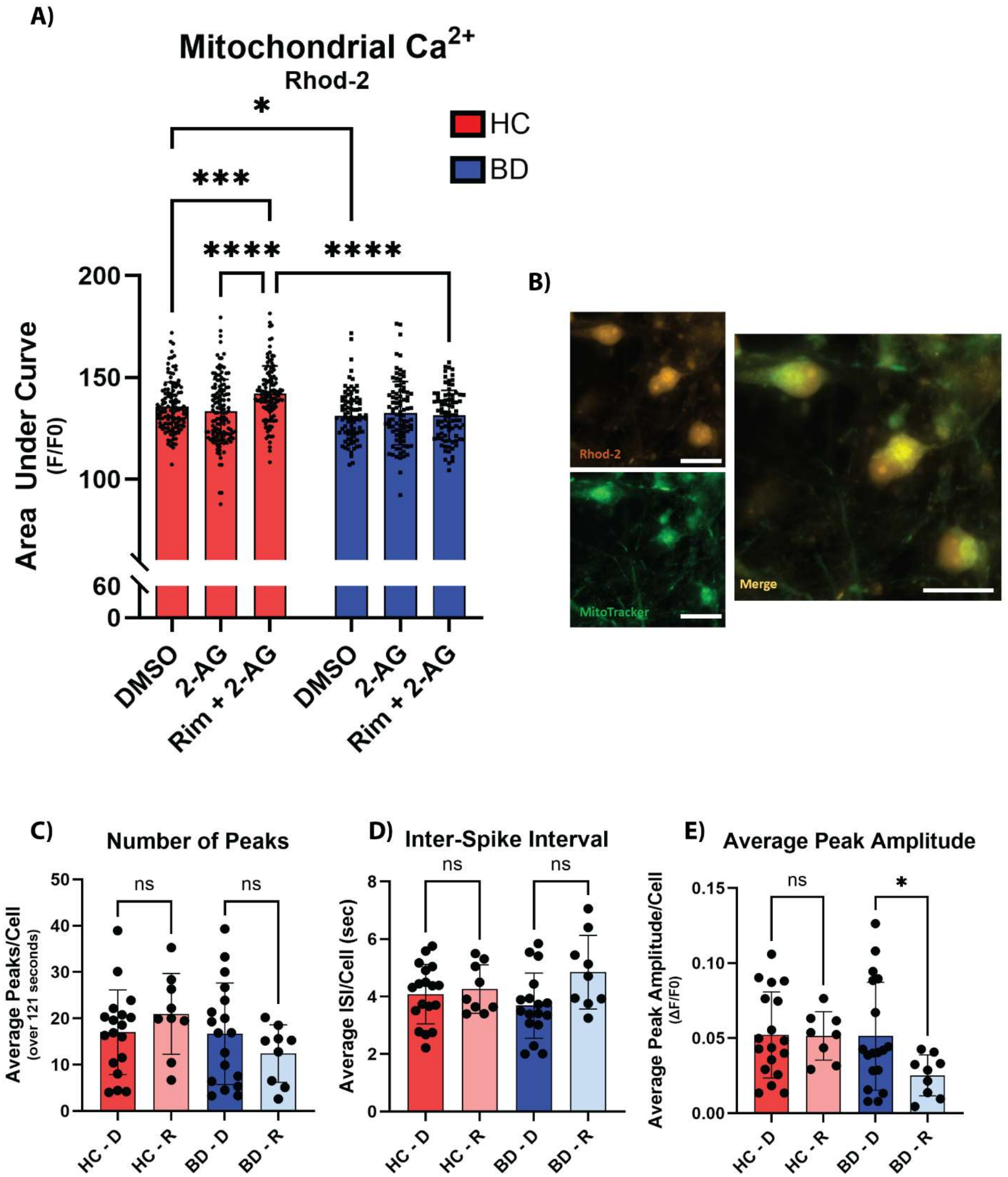
Mitochondrial calcium signaling in HC and BD dopamine neurons. Mitochondrial calcium was measured by loading neurons with Rhod-2-AM. **A)** Area under the curve (AUC) of mitochondrial calcium levels following drug addition normalized to the second minute of the baseline recording (F_0_) taken before adding DMSO or 2-AG. A two-way ANOVA was performed followed by Sidak’s multiple comparisons test, * = *p* < 0.05, *** = *p* < 0.001, **** = *p* < 0.0001. Each point represents F/F_0_ from one neuron, with a total of *n* = 3 neuronal differentiations per treatment condition. **B)** Dopamine neurons co-labelled with MitoTracker Green and Rhod-2. Scale bar represents 20 μm. **C)** Average number of peaks per dopamine neuron prior to 2-AG treatment, as measured from a ΔF/F_0_ calcium trace. Each point represents the average of all neurons recorded on one coverslip. **D)** Average inter-spike interval (ISI) per dopamine neuron prior to 2-AG treatment, as measured from a ΔF/F_0_ calcium trace. Each point represents the average of all neurons recorded on one coverslip. **E)** Average peak amplitude per dopamine neuron prior to 2-AG treatment, as measured from a ΔF/F_0_ calcium trace. Each point represents the average of all neurons recorded on one coverslip. HC-D indicates healthy control neurons incubated with DMSO, HC-R indicates healthy control neurons incubated with 1 μM rimonabant. BD-D and BD-R are the same drug conditions in bipolar disorder neurons. Outliers were removed using Grubbs’ test (α = 0.05). One outlier was removed from HC-R for amplitude, one outlier was removed from BD-D for ISI. Significance in C, D and E was tested using a one-way ANOVA followed by Sidak’s multiple comparisons test, or Welch’s ANOVA followed by Dunnett’s multiple comparisons test, * = *p* < 0.05. Calcium imaging was conducted at DIV 50. Data represents mean ± S.D.

To determine if rimonabant had an effect independently of 2-AG, calcium traces were generated from the recordings taken during the baseline Rhod-2 measurement (pre-drug addition), in which neurons had been treated either with DMSO or 1 μM rimonabant. A one-way ANOVA was used to compare the effects of drug treatment on the number of peaks (Fig. 7C) (F(3,50) = 1.256, *p* = 0.299), or the inter-spike interval (Fig.7D) (F(3,48) = 1.959, *p* = 0.133), which were not affected by rimonabant treatment. Due to unequal variance, Welch’s ANOVA was used to compare the effect of drug treatment on peak amplitude (Fig. 7E) (W(3, 24.68) = 6.210, *p* = 0.0027). Post-hoc comparison revealed that rimonabant reduced the average spike amplitude in BD neurons (*, *p* < 0.05), but not in HC neurons. These results suggest that, rather than BD neurons being unresponsive to rimonabant treatment as compared to HC neurons, rimonabant actively decreases the amplitude of calcium transients in BD neuron mitochondria. By extension, this implicates ongoing CB1 signaling (either via ligand activation of CB1 or receptor pre-coupling to the G protein) in enhancing calcium spike amplitude in BD neurons.

## Discussion

The molecular underpinnings of bipolar disorder remain enigmatic, limiting the development of treatments that target operative disease biology rather than downstream symptoms. Here, by integrating patient genetic associations, plasma endocannabinoid levels and iPSC-derived dopaminergic neurons, we identify dysregulation of the 2-AG/DAGLα axis as a convergent biological feature of BD and potential pharmacological target of interest. GWAS summary statistics indicate that within the ECS, *DAGLA* is a gene of interest, particularly in BD-I. Analysis of plasma samples from a cohort of youth living with BD demonstrates that peripheral 2-AG levels are elevated in BD-I as compared to HC and BD-II. Furthermore, 2-AG is a significant predictor of MRS in individuals experiencing clinically significant symptoms of mania. In stable, medicated adult patients, GWAS-derived *DAGLA* variants rs12805732, rs198441 and rs198426 are associated with increased lifetime manic episodes. iPSC-derived dopaminergic neurons further demonstrate that neuronal 2-AG is elevated in BD, accompanied by a decrease in *CNR1* (CB1) gene expression, and a dysregulation of mitochondrial calcium buffering downstream of CB1 receptor stimulation. Inhibition of 2-AG synthesis is also shown here to be a promising approach to reducing arachidonic acid levels in the brain, a precursor of multiple pro-inflammatory mediators (*51*). Taken together, these findings emphasize that elevated 2-AG is a feature of BD that has a particular importance in BD-I in relation to the development of symptoms of mania.

To identify which components of the endocannabinoid system are most relevant to BD risk, we used MAGMA to interrogate PGC-BD GWAS summary statistics, resulting in a focus specifically on non-coding variants which may have an effect on the regulation of gene transcription or translation that could alter 2-AG synthesis. Although the association of *DAGLA* with BD did not reach the genome-wide threshold for significance, the association of *DAGLA* with BD is significant following a less conservative p-value corrected for testing across ten genes in the endocannabinoid system. Sub-phenotyping suggests that the *DAGLA* association is particularly important for BD-I - a potential mechanistic link to the more severe mania phenotype. Notably, one of the *DAGLA* variants identified here (rs12805732) has independently been identified as a lead variant which confers an increased risk of BD in a cross-disorder GWAS meta-analysis (*36*), further supporting DAGLα as a biologically plausible contributor to disease. *DAGLA* is in a cluster of genes near the genome-wide significant SNP rs174592 (*19*) that includes *FADS1/2/3* encoding fatty acid desaturase enzymes which are important for the production of arachidonic acid, as reported in the parent wave 3 PGC-BD GWAS study re-analyzed here.

To understand the potential direction of dysregulation of 2-AG in BD, peripheral endocannabinoid levels were measured in youth with a diagnosis of BD. We found that 2-AG is elevated in BD-I as compared to HC and BD-II. Although the role of circulating endocannabinoids as a proxy for neuronal endocannabinoid levels is debated (*52*), peripheral endocannabinoids are partially derived from, and contribute to the neuronal pool. The finding that 2-AG levels are a significant predictor of MRS in people experiencing clinically significant manic symptoms at the time of blood sampling suggests that 2-AG in the periphery is a marker of ECS function that reflects onto the severity of symptoms of mania, and is related to ECS activity in the brain. The specific association of elevated 2-AG with BD-I rather than BD-II or BD-NOS aligns with the subtype-stratified GWAS analysis, in which *DAGLA* variants are associated with BD-I and not BD-II. DHEA was not different across any of the groups, while AEA was lower in BD-NOS compared to HC.

GWAS-derived *DAGLA* variants further corroborate an association with more severe outcomes in BD-I, with data from a stable, medicated cohort of adult patients from FACE-BD indicating that carriers of the alternative allele experience more lifetime manic episodes. Taken together with elevated peripheral 2-AG in youth living with BD-I, it suggests that *DAGLA* variants may drive an increase in 2-AG, resulting in a BD-I phenotype with increased episodes of mania. Importantly, there was no association of *DAGLA* variants with an increase in the number of hypomanic, mixed, or depressive episodes, suggesting that 2-AG is particularly important for the development of mania. While YMRS was not associated with *DAGLA* variant carrier status, only *n* = 24 individuals had a YMRS ≥ 12, indicating that the majority of these individuals were relatively stable at the time of assessment. A larger study cohort of participants currently experiencing mania may shed light onto how these variants impact the severity of episodes of mania, aside from experiencing more manic episodes in a lifetime. While three *DAGLA* variants were found to be associated with increased lifetime manic episodes, this region is in relatively high linkage disequilibrium, making it difficult to disentangle a potential lead variant.

Given the prominent role of the ECS in modulating dopaminergic neurotransmission, a recognized target of interest in BD, iPSCs were used to generate midbrain dopaminergic neurons. Dopaminergic neurons were efficiently generated and expressed markers of midbrain neuronal identity, as well as TH and VGLUT2. The co-expression of VGLUT2 and TH has been shown in the ventral tegmental area (VTA) (*53*), a brain region which is important for the regulation of reward and motivation processing, and has been associated with addiction and depression (*54*). While there were no significant changes to weighted mean firing rate, BD dopamine neurons appeared to have a more regular firing rate, as evidenced by the significantly lower ISI CV (close to 1 in BD neurons). Where bursting was recorded, BD neurons had fewer spikes per burst than HC neurons, although this was not accompanied by a difference in burst duration, burst frequency, or inter-burst interval.

Dopaminergic neurons have two distinct firing patterns. Tonic firing describes regular pacemaking activity, while phasic firing describes short bursts of spiking over a brief timespan, which are associated with motivation and learning/reinforcement, respectively (*55*). Thus, these changes to firing consistency may be of consequence in the function of the dopaminergic system in BD, in which changes to reward processing related to dopamine neurotransmission have been observed (*56*). Importantly, gene expression profiles revealed an upregulation of COX-2 (*PTGS2*) and VMAT2 (*SLC18A2*) in BD dopamine neurons, which have also been found to be upregulated in BD in human studies as described previously. While the majority of BD-iPSC modeling in the literature relies on administering lithium and examining which pathways are altered to validate the relevance of the model (predictive validity), the dopaminergic neurons generated here recapitulate relevant gene expression changes observed in human studies (construct validity). This underscores the value of this model for studying the etiology of BD.

2-AG levels were elevated in dopaminergic neurons as measured using two different methods. These results indicate that both released and total 2-AG are higher in BD neurons. There is some evidence to suggest that 2-AG may be sequestered in intracellular pools prior to release (*57*). At this stage of neuronal maturity there was no AEA detected by mass spectrometry conducted in parallel with 2-AG measurements. 2-AG is the most abundant endocannabinoid in the brain, with 2-AG concentrations estimated to be 170 to 1000-fold higher than AEA (*30, 58*), so the present results are not surprising. However, they do eliminate the need to consider AEA as a modulator of the CB1 receptor system in the mitochondrial calcium experiments contained herein. 2-AG synthesis by DAGL is generally considered to be on-demand, and depends on both the availability of its precursor 1-stearoyl-2-arachidonoyl-sn-glycerol and neuronal activation and subsequent calcium influx (*59*). Given that neuronal firing rates were not significantly different as measured by MEA, the increase in 2-AG in BD neurons does not appear to be merely a result of higher neuronal activity driving increased 2-AG synthesis.

Despite the presence of *DAGLA* variants in the iPSC samples used in the present study coupled with higher levels of 2-AG, there were no differences in neuronal gene expression of *DAGLA* or *DAGLB*, another isoform of DAGL which has been shown to be important in midbrain dopaminergic neurons (*60*). Thus, the variants studied here do not appear to cause major changes to *DAGLA* gene expression. However, it is still possible that variants such as rs198424, a 3’UTR variant, could result in alterations to the translation of mRNA localized to specific cellular compartments which would not be captured in a bulk gene expression assay, as 3’UTRs have been shown to play a direct role in regulating compartmentalization in neurons (*61*). In BD dopamine neurons, *CNR1* expression was downregulated, which may be a result of chronically elevated 2-AG. Although literature on the effects of persistently elevated 2-AG is scarce, it is known that recurring stimulation with THC as a result of regular cannabis use downregulates the CB1 receptor in humans (*62*). Notably, significant increases in mouse brain 2-AG levels following persistent pharmacological or genetic inactivation of MAGL have been demonstrated to cause profound CB1 receptor downregulation and desensitization in specific brain regions (*63*).

Measurements of a panel of lipids related to and including arachidonic acid revealed an upregulation of a number of different lipids, including arachidonic acid. Interestingly, most of the lipids detected are the product of CYP450 metabolism (*64*) despite the upregulation of COX-2 (*PTGS2*). However, this finding is perhaps also not surprising, as COX-2 induction in microglia is the hallmark of inflammation, whereas COX-2 appears to play a different role in tuning synaptic transmission in neurons (*65*), and further provides evidence that the derived cell population studied here is neuronal rather than glial. Of the upregulated lipids, in particular the EETs are well documented to play a role as a vasodilatory factor, which increases cerebral blood flow (*66*), which may be associated with changes to cerebral blood flow during mood episodes that has been reported in BD (*67*).

Inhibiting DAGL using DO34 resulted in a significant reduction in arachidonic acid levels, although changes in lipid levels following DO34 treatment did not survive multiple testing correction. It is possible that larger reductions would be observed in arachidonic acid-related lipid levels with repeated treatments using DO34, as the dynamics of DAGL recycling following irreversible inhibition, and the degradation timeline of these lipids is unclear. As mood stabilizing drugs appear to have a shared mechanism in reducing AA turnover (*68*), and COX-2 inhibitors show some efficacy as an adjunct treatment in BD (*69*), targeting AA production by reducing 2-AG synthesis may be a viable alternative to reduce the production of AA and its related metabolites.

Given the role for the CB1 receptor and cannabinoids in altering mitochondrial function (*70*), it was of interest to determine how mitochondrial calcium buffering downstream of the CB1 receptor was impacted by chronically high 2-AG levels. Although there were no significant changes in mitochondrial calcium content induced by 200 nM 2-AG administration, there was a reduction in mitochondrial calcium transient amplitudes induced by treatment with the CB1 receptor blocker, rimonabant (1 μM). The changes in response to rimonabant, which were not present in HC neurons, suggest that sustained CB1 receptor activation via high 2-AG levels contribute to mitochondrial calcium transient regulation and maintenance in BD neurons. Blockade of CB1 receptor stimulation therefore results in reduced peak amplitudes. It’s also notable that rimonabant is an inverse agonist (*71*) as such it may be decreasing calcium transients by acting on constitutively active CB1 receptors that are modulating ongoing baseline calcium transient amplitude.

Taken together, these findings provide a roadmap for the involvement of the endocannabinoid system as a potential regulator of dopamine neuron function in BD. Within the endocannabinoid system in the brain, elevated 2-AG is a target of interest, and may be linked with a dysregulation of the CB1 receptor system and mitochondrial calcium buffering. In rodents, it has been shown that 2-AG is the major endocannabinoid regulator of dopamine neuron firing in the brain (*33*), and in a very simplified view, the primary outcome of 2-AG is reduced GABA input onto dopamine neurons, which increases dopamine neuron firing. Thus, an elevation in 2-AG in a whole brain with appropriate inhibitory inputs and circuitry could contribute to dysregulated dopaminergic neuron firing rates, and consequently influence dopamine levels in the targets of midbrain dopaminergic neurons. This effect of elevated 2-AG on dopamine neurotransmission aligns well with the associations seen with symptoms of mania, whereby elevated 2-AG could lead to increased dopamine release during mania. The particular *DAGLA* variants associated with BD may open a new avenue to stratify individuals who might benefit from a pharmacological or dietary intervention to reduce 2-AG levels. Linoleic acid (LA) is a dietary precursor to arachidonic acid and related endocannabinoids (2-AG and AEA) (*72*), and interestingly, previous work has demonstrated that LA metabolism is altered in individuals with BD (*73*), further supporting the hypothesis that 2-AG production may be altered in BD.

There are limitations to consider in the interpretation of this data. All the iPSC samples used for functional studies in neurons are derived from female cell donors, and as such, it remains to be seen if similar findings would be observed in neurons derived from male donors. BD-I (but not BD-II) is approximately equally prevalent in males and females, although recent evidence suggests BD diagnosis is becoming more prevalent in females (*74*). The use of a sample set of three female healthy control and BD iPSC lines does however assist in concluding that 2-AG is elevated in dopaminergic neurons derived from females with BD, while a mixed-sex study sample could have produced divergent results. Furthermore, by generating a neuronal population, the contribution of glial cells to endocannabinoid metabolism cannot be studied here. Neurons and astrocytes normally coordinate to terminate endocannabinoid signaling (*75*), and thus the dynamics of elevated endocannabinoid tone might be altered in a more complex co-culture model, or an organoid model containing astrocytes. The use of a neuronal monoculture, including neurons representative of those found in one brain region, also does not allow for the determination of how input from other brain regions would impact endocannabinoid neurotransmission. It is possible that elevated 2-AG in dopaminergic neurons would be regulated by afferent input from other brain regions in a whole brain. This of course also sets up a potential mechanism by which mood cycling in BD could be affected by endocannabinoids, whereby upregulated 2-AG levels drive compensatory changes to neuronal plasticity at afferent synapses onto dopaminergic neurons.

Future experiments using organoids will allow for the determination of how a more complex model containing astrocytes alongside neurons might reflect endocannabinoid synthesis and degradation, as well as the interplay between neuronal and astrocyte signaling pathways in responding to elevated 2-AG levels. The presence of astrocytes may also allow for the testing of responses related to inflammation, and how elevated 2-AG and COX-2 influence neuroinflammatory processes. Assembloids, organoid models comprised of multiple fused organoids replicating different brain regions (*76*), could be useful in determining how neural circuits are impacted by persistently elevated 2-AG, and would allow for determining how dopamine release into striatal or cortical regions is influenced by high 2-AG in dopamine neurons.

One important question remaining unanswered here is the specific effect on 2-AG production imparted by these GWAS-derived *DAGLA* variants. The ideal proof of the effect of these variants on 2-AG levels would be through a series of CRISPR-mediated variant repairs. However, the scope of that work is outside this paper. It would require a minimum of nine single-variant repairs per iPSC line, followed by possibly repairing multiple variants in one line as these variants could have additive effects. Nevertheless, the high CADD score associated with rs12805732 suggests that this variant may be particularly deleterious, and could be worth prioritizing in a series of CRISPR-mediated repair experiments.

It must also be clearly stated that the concept of reducing 2-AG levels in BD, particularly through a pharmacological approach, cannot be taken lightly. In wild-type rodent models, 2-AG is upregulated in the PFC and amygdala in response to stress exposure, likely downstream of glucocorticoid hormones (*77*), and is generally considered to be an adaptive response to counterbalance stress. The genetic or pharmacological inhibition of 2-AG synthesis can also cause increased anxiety-like behaviours in mice, and impair conditioned fear-extinction (*77*). Given that stress is a known risk factor which may affect symptom relapse in BD (*74*), reducing 2-AG levels excessively could influence these domains, and hence quality of life. However, while the data from research on wild-type animals is fairly consistent, there is little known about the effects of reducing 2-AG levels which are constitutively high within the context of a mental health condition. Currently available small-molecule inhibitors of DAGL such as DO34 are pre-clinical test compounds, which are irreversible inhibitors. Successfully targeting 2-AG using a pharmacological approach would likely require the development of reversible, partial inhibitors, which would need to be carefully tested to determine appropriate, regionally-selective reductions in 2-AG levels without producing deleterious outcomes. We recently published a commentary, which more extensively describes the potential benefits and risks associated with targeting 2-AG synthesis to indirectly reduce dopamine neurotransmission (*78*).

Together, these findings position the 2-AG/DAGLα axis as a convergent biological signal spanning genetic susceptibility, clinical phenotypes and disease-relevant neuronal function in BD. Establishing whether normalization of this pathway can modify disease-relevant phenotypes will be an important next step toward determining its therapeutic potential. Further research remains essential to determine if reducing 2-AG levels in BD would have negative consequences, and the appropriate time during mood cycling to intervene in the endocannabinoid system.

## Materials and Methods

### Gene analysis using MAGMA from GWAS summary statistics

To analyze endocannabinoid system gene relationships with the BD phenotype, genome-wide summary statistics were obtained from the Psychiatric Genomics Consortium (PGC-BD) wave 3 GWAS (*19*). Briefly, Multi-marker Analysis of Genomic Annotation (MAGMA) (*79*) software was used to test gene-level associations with BD case-control status. Gene coordinates were shifted 35kB upstream and 10kB downstream to include regulatory regions in gene analysis. After accounting for the total number genes tested (18,426), the p-value threshold of significance was set to p = 2.714 * 10^-6^. MAGMA was also used to analyze the relationship between *DAGLA* and BD-I or BD-II case-controls separately. The adjusted threshold for significance was set to p = 2.597 * 10^-6^ in the BD-I and BD-II stratified analysis. As *DAGLA* did not reach genome-wide significance in MAGMA, the p-value threshold was reduced to determine SNPs with possible relevance to the BD phenotype in Functional Mapping and Annotation of Genome-wide Association Studies (FUMA).

### Youth-BD cohort

Youth (age 13-20) with a diagnosis of bipolar disorder were recruited from the Center for Youth Bipolar Disorder, and healthy control subjects were recruited by advertisement in the greater Toronto area. All study participants provided consent prior to the commencement of any study assessments. Participants and their parent(s) were interviewed to determine psychiatric diagnoses. Prior to 2018, DSM-IV was used to determine diagnoses using the Kiddie Schedule for Affective Disorders-Present and Lifetime (K-SADS-PL) version (*80*). Participants recruited in 2018 or later were assessed by the revised K-SADS-PL released in 2016 in accordance with DSM-V guidelines. The diagnosis of other specified bipolar and related disorders (previously termed BD not otherwise specified; BD-NOS) was based on criteria from the Course and Outcome of Bipolar Illness in Youth (COBY) study, including symptom duration (≥ 4 hours/day), and the number of hypomanic days (≥ 4 lifetime days) (*81*), alongside the DSM-V symptom count requirements (≥ 3 symptoms with elation as primary mood; ≥ 4 symptoms with irritability as primary mood). Youth in the HC group were excluded if they had a personal history of major mood disorders, or a 1^st^ or 2^nd^-degree family history of bipolar disorder or other psychotic disorders. In line with DSM-V criteria as of 2014, individuals with a history of substance dependence three months prior to study recruitment were excluded. Research Ethics Board approval was granted from both Sunnybrook Health Sciences Centre (REB#409-2013, #405-2014, and #347-2011), the Centre for Addiction and Mental Health (152/2020, 165/2020, and 170/2020), and the University of Toronto (REB#6235).

Sociodemographics, clinical characteristics and medication history were collected during participant interviews. Body mass index (BMI) was calculated by clinical or study staff using participant height and body mass measurements collected in the clinic, and adjusted for clothing (1.3 kg was subtracted for individuals wearing long pants and a long-sleeved shirt, 1.1 kg was subtracted for short pants or a short-sleeved shirt, and 0.9 kg was subtracted for short pants and a short-sleeved shirt). Pubertal development was evaluated as Tanner stage (*82*) assessed through participant interviews. Symptom scores, determined as the worst week in the last month, were obtained by interviewing both participants and their parents using the K-SADS mania rating scale (MRS) and K-SADS depression rating scale (DRS) (*83, 84*). A MRS score of ≥ 12 was used to determine the presence of clinically significant manic symptoms (*83*).

### Mass-spectrometry: Plasma endocannabinoid levels in youth with a diagnosis of BD

Blood samples were drawn after a 9-hour overnight fast. Blood was centrifuged for 10 minutes at 23°C, and the plasma fraction was separated and stored at −80°C until the time of analysis. All work with plasma samples was blinded as to health status (HC or BD) until final data analysis. Plasma samples were identified only by an anonymized code. Plasma was thawed on ice for 2 hours and vortexed. A mixture of ice-cold methanol (MeOH) containing 0.006% butylated hydroxytoluene (Cayman Chemical, Cat. No. 89910) was prepared, and 300 μL of plasma was added to 600 μL MeOH/BHT mixture, vortexed, and stored at −80°C. At the same time, three negative control samples were prepared, consisting of 300 μL ultrapure Milli-Q water and 600 μL MeOH/BHT mixture.

Lipid extraction and mass spectrometry was performed at the University of California, Davis (Davis, California, USA). Plasma samples were warmed from −80°C on ice, then spiked with 10 μL of a solution containing 2μM surrogate standard d8-2-arachidonoylglycerol (Cayman Chemical, Cat. No. 362160) and d8-arachidonoyl ethanolamide (Cayman Chemical, Cat. No. 390050). 10 μL of antioxidant mix containing 0.2 mg/mL EDTA, 0.2 mg/mL triphenylphosphine (Sigma-Aldrich, Cat. No. 3T84409) and 0.2 mg/mL BHT was added to each sample. The sample volume was completed to 4 mL using solid-phase extraction (SPE) buffer (5% methanol and 0.1% acetic acid in ultrapure Milli-Q water) and centrifuged at 0°C, 21 000 rpm, 5 minutes. Samples were then transferred to a Waters Oasis HLB 3cc SPE column (Waters, Milford, MA, USA, Cat. No. WAT094226) that was pre-washed with 1 volume ethyl acetate, 2 volumes MeOH and 2 volumes SPE buffer. The sample was decanted, and the column was rinsed twice with SPE buffer under 15-20 psi vacuum for 20 minutes. Lipids were eluted using 0.5 mL MeOH and 1.5 mL ethyl acetate, then dried under nitrogen gas, and re-constituted in 100 μL of MeOH and vortexed. The re-constituted sample was placed on a 0.1 μm centrigual Duropore filter (Millipore, Cat. No. UFC30VV00) and centrifuged at 0°C, 13 000 rpm, 2 minutes. Samples were then transferred to amber vials with a glass insert and stored at −80°C.

Ultra-high-pressure liquid chromatography tandem mass-spectrometry (UHPLC-MS/MS) analysis was performed on an Agilent 1290 Infinity (Agilent Corporation, Palo Alto, CA, USA) UHPLC system connected to a 6460 QqQ tandem mass spectrometer (Agilent Technologies, Palo Alto, CA, USA) equipped with an electrospray ionization source (Jet Stream technology), and operated in negative electrospray ionization mode. Peaks were quantified according to external standard curves and corrected for the surrogate standard recovery using MassHunter Wokstation–Quantitative Analysis (Agilent Technologies, Palo Alto, CA, USA).

Plasma endocannabinoid levels were analyzed using IBM SPSS version 31.0.0. Endocannabinoid levels (in nanomolar; nM) were tested for normality, and log transformed as levels were not normally distributed. A Mann-Whitney U test was used to compare endocannabinoid levels between HC and BD groups. Analysis of covariance (ANCOVA) was used to compare endocannabinoid levels between sub-groups, followed by testing for equality of variance (Levene’s test for equality of variances), the presence of heteroskedasticity (Bresuch-Pagan test) and testing residuals for normality. DHEA and AEA subtype analyses were conducted using Quade nonparametric ANCOVA as they violated one or more assumptions for ANCOVA. Linear regression was used to test predictors of MRS in individuals experiencing hypomania at the time of blood draw.

### DAGLA variant analysis in FACE-BD cohort

Permission was obtained from the FondaMental Advanced Center of Expertise-Bipolar Disorder (FACE-BD, France) according to institutional guidelines to analyze patient genome sequences for carriers of *DAGLA* variants of interest derived from PGC-BD GWAS analysis, and their relationship with clinically measured endpoints. Patient identity was anonymized, and referred to only by an identifying code. Genotyping was conducted as described previously (*85*). Briefly, samples were genotyped using Infinium Global Screening Array-24 v2.0 and v3.0 BeadChips and run on an iScan System (Illumina Inc.). SNP data is based on the GRCh37/hg19 human genome assembly. Quality control was conducted as described in the parent publication. The candidate *DAGLA* SNPs were extracted by GRCh37 genomic coordinates in PLINK 2.0. rs438274 and rs420957 were in complete linkage disequilibrium in FACE-BD, as well as in the 1000 genomes project, and were combined as one SNP.

Ancestry of patients within the FACE-BD were assessed using package *bigsnpr* using 1000 Genomes phase 3 reference panel. Single nucleotide variants which were overlapping between the two datasets were extracted for PCA projection. Variants with minor allele frequency < 0.02 were retained, followed by clumping using 250kb window and r^2 threshold of 0.2 were used for PCA. Visual inspection of PC’s 1-5 confirmed the clustering of the FACE-BD patients with the 1KG-EUR superpopulation, where no outliers were detected. Ancestry prediction was further confirmed through *plinkQC* using default parameters and identical input, which predicted all individuals with EUR superpopulation ancestry.

Associations between SNPs and the dependent variable (clinical markers of disease severity: age of onset, number of lifetime manic episodes, number of lifetime hypomanic episodes, number of lifetime depressive episodes, number of lifetime mixed episodes, Young Mania Rating Scale (YMRS), Montgomery-Åsberg Depression Rating Scale (MADRS)) were assessed using multiple linear regression models under an additive genetic inheritance model in R (RStudio, Version 2026.06)(*86*). SNP genotypes were coded as 0,1,2 depending on the number of copies of the effect allele carried by each participant. For each SNP and dependent variable, a separate linear regression model was fitted. Independent variables included SNP carrier status, type (BD-I, BD-II, BD-NOS) and their interaction to investigate whether the association between genotype and the dependent variable differed by type. Different covariates (Table S4) were included for different dependent variables to adjust for potential confounding effects. The SNP dosage effect within each Type was estimated using estimated marginal means trends (*emmeans* package in R). Models were fitted using complete-case analysis. p-values from all 24 SNP x type (8 SNPs * 3 types) comparisons for each dependent variable were adjusted for multiple comparison using Benjamini-Hochberg to control the false discovery rate (FDR). Associations were considered statistically significant at an FDR-adjusted p-value (q-value) < 0.05. Probable covariates for clinical variables were deduced *a priori* (disease duration, age, sex and BMI) and verified by testing correlations between the independent variable (covariate) and dependent variable (clinical outcome) using GraphPad 10 (GraphPad, La Jolla, California). Covariates which were significantly correlated with the clinical outcome of interest were subsequently used as covariates in ANCOVA. Clinical data for each variable was not available for each participant; final sample numbers for each variable are indicated in the figure legend.

### iPSC generation, validation and maintenance

All iPSC work was conducted in accordance with the Declaration of Helsinki, and was approved by the Research Ethics Board at the University of Toronto (Protocol #37359). iPSCs were generated as previously described (*87*). Informed consent was obtained from all sample donors prior to cell collection for iPSC generation. Briefly, peripheral blood mononuclear cells (PBMC) from non-psychiatric controls or BD patients were cultured in StemPro-34 SFM (Gibco, 10639011) supplemented with GlutaMAX (1X, Gibco, 35050061), recombinant human SCF (100 ng/mL, Gibco, PHC2111), recombinant human IL-3 (50 ng/mL, Gibco, PHC0035), and recombinant human GM-CSF (25 ng/mL, Gibco, PHC2015) for 72 h at 37 °C, 5% CO_2_ prior to electroporation. The day before electroporation, cells were spun down and re-suspended in fresh supplemented StemPro-34 media, and placed back into the incubator.

PBMCs were transfected using Epi5 episomal reprogramming kit (Thermo, A15960), containing Oct4, Sox2, Lin28, Klf4, and L-Myc, using a Lonza 4D nucleofector (Lonza, Switzerland) and the accompanying P3 primary cell 4D X kit (Lonza, V4XP-3032). Approximately 200 000 cells were used per electroporation in a 16-well nucleocuvette strip, in a 20 μL reaction containing 1 μL of each Epi5 and EBNA vectors, 16.4 μL P3 primary cell solution, and 3.6 μL nucleofector supplement. The EO-115 program was used to electroporate PBMC. Electroporated PBMCs were then cultured on a reduced-growth factor basement-membrane matrix, 1:50 Geltrex (Gibco, A1413302) in supplemented StemPro-34 for 24 hours. Media was then subsequently transitioned to N2B27 media, containing DMEM:F12 (Gibco, 11330032), N-2 supplement (Gibco, 17502048), B-27 supplement (Gibco, 17504044), 55 μM 2-mercaptoethanol (Gibco, 21985023), 0.5X GlutaMax, 1X MEM non-essential amino acids (Gibco; 11140076), and 100 ng/mL b-FGF (Gibco, PHG0261). Half media changes were conducted every other day until visible colony formation began. Colonies were picked and further cultured in Geltrex-coated plates with mTeSR-Plus media (StemCell Technologies, 100-0276). Colonies were passaged using ReLeSR (StemCell Technologies, 100-0483) on a weekly basis. mTeSR media was changed every other day, with a double volume feed used over weekends (three days between media changes).

Pluripotency was validated as described in (*87*). Alkaline phosphatase (AP) Live Stain (Invitrogen, A14353) was used in accordance with the manufacturer’s instructions. Expression of pluripotency markers (OCT4, SOX2, SSEA4, TRA1-60) was validated using pluripotent Stem Cell 4-Marker Immunocytochemistry Kit (Invitrogen, A24881) according to manufacturer’s instructions. Stained cells were visualized using a Zeiss LSM880 confocal microscope (Zeiss, Germany), equipped with lasers to visualize equipped with lasers to visualize DAPI (405 nm), Alexa Fluor 488 (488 nm) and Alexa Fluor 594 (555 nm). Microscopy was conducted at the Advanced Optical Microscopy Facility (AOMF, University Health Network, Toronto, Canada). G-band karyotyping was conducted at SickKids Hospital (Toronto, ON, Canada), and only lines which were free of chromosomal abnormalities were carried forward. iPSC lines which passed quality control were matured to passage 20 and then used for subsequent experiments. iPSCs were used for downstream experiments between passages 20-35. Cells were routinely controlled for mycoplasma detection using a polymerase chain reaction assay (Applied Biological Materials, G238). iPSC lines derived from samples collected in Australia are registered on hPSCreg (www.hpscreg.eu) as UofTi001-A (HC2), UofTi003-A(HC4), UofTi004-A (BD1), UofTi005-A (BD2), UofTi006-A(BD3). HC1 was not registered on hpsreg, as it was generated from an anonymous donor, with PBMCs obtained through the American Type Culture Collection (ATCC).

### Generation of midbrain dopamine neurons

Midbrain dopamine neurons were generated using a published protocol (*49*), with slight modifications. iPSCs colonies were plated on 1:100 Geltrex (Gibco, A1413302) coated 6-well plates and allowed to grow until approximately 60-70% confluency in mTeSR-Plus, following the regular maintenance feeding schedule. The day before dissociating iPSC colonies, media was changed to 1/2 mTeSR-Plus, and 1/2 knockout-serum DMEM supplemented with 10 μM Y-27632 (Rock Inhibitor) (StemCell Technologies, Cat No. 72308). Knockout-serum DMEM contains Knockout DMEM (Gibco, 10829018), supplemented with 15% knockout serum replacement (Gibco, 10828028), 1X GlutaMax (Gibco, 35050061), 1X MEM non-essential amino acids (Gibco; 11140076), and 55 μM 2-mercaptoethanol (Gibco, 21985023).

The next day (Day −1), cells were washed once with PBS (Gibco, 10010023), and 1 mL of Gentle Cell dissociation reagent was added per well (StemCell Technologies, 100-0485). Cells were placed into the incubator at 37 °C, 5% CO_2_ for 10 minutes, then triturated with a P1000 until single cell suspension was achieved. Cells were spun down at 300 x g, 3 min, then re-suspended in 1 mL of 1/2 mTeSR Plus and 1/2 knockout serum-DMEM, supplemented with with 10 μM ROCKi. Cells were counted, and 3 x 10^6^ cells/well of a 6-well plate were seeded into plates coated with 1:50 Geltrex, containing 1/2 mTeSR Plus and 1/2 knockout serum-DMEM, supplemented with 10 μM ROCKi.

The following day (Day 0), dopamine neuron induction was started in 100% knockout serum-DMEM, using 0.21 mL/cm^2^ of culture surface area (2 mL/well of 6-well plate). From day 0 onward, media changes were conducted by removing approximately 75% of old media from each well and replacing it with 2mL fresh media. Small molecules were added to the media according to the following schedule. **Day 0**: 100 nM LDN193189 (StemCell Technologies, Cat. No. 72147), 10 μM SB431542 (StemCell Technologies, Cat. No. 72234). **Day 1,2**: 100 nM LDN, 10 μM SB, 2 μM purmorphamine (Cayman Chemical, Cat. No. 10009634), 100 ng/mL recombinant mouse sonic hedgehog/Shh (C25II) N-terminus (R&D Systems, Cat. No. 464-SH-CF/200), recombinant fibroblast growth factor 8 (FGF8) (Applied Biological Materials, Cat. No. Z101709). **Day 3,4**: 100 nM LDN, 10 μM SB, 2 μM puromorphamine, 100 ng/mL FGF8, 100 ng/mL SHH, 3 μM CHIR99021 (Cayman Chemical, Cat. No. 13122). **Day 5,6**: 100 nM LDN, 2 μM puromorphamine, 100 ng/mL FGF8, 100 ng/mL SHH, 3 μM CHIR99021. **Day 7,8,9,10**: 100 nM LDN, 100 ng/mL SHH, 3 μM CHIR99021.

From day 5 – 10, media was transitioned from 100% knockout serum-DMEM using a gradient of N2/B27 neurobasal media, containing Neurobasal Plus medium (Gibco, A3582901), 1X B-27 Plus supplement (Gibco, A3582801), 1X N-2 supplement (Gibco, 17502048), 1X GlutaMax (Gibco, 35050061), and 5 U/mL penicillin-streptomycin (Gibco, 15070063). The ratios of media used are listed in Table S10.

On day 11, media was switched to 100% B27 neurobasal, containing Neurobasal Plus medium, 1X B-27 Plus supplement, 1X GlutaMax, and 5 U/mL penicillin-streptomycin. Media was supplemented with the following small molecules. **Day 11,12**: 3 μM CHIR99021, 20 ng/mL recombinant BDNF (PeproTech, Cat. No. 450-02), 20 ng/mL recombinant GDNF (PeproTech, Cat. No. 450-10), 1 ng/mL TGFβ3 (Acro Biosystems, TG3-H5213), 1 mM dibutyryl-cAMP (AdoQ Biosciences, A15914-500), 200 μM ascorbic acid (StemCell Technologies, Cat. No. 72132), 10 μM DAPT (Cayman Chemical, 13197). **Day 13+**: 20 ng/mL recombinant BDNF, 20 ng/mL recombinant GDNF, 1 ng/mL TGFβ3, 1 mM dibutyryl-cAMP, 200 μM ascorbic acid, 10 μM DAPT.

Before replating cells, 12 mm nitric acid-treated glass coverslips (Neuvitro, GG-12-15-Pre) were added to 24-well plates, and 25 mm nitric acid treated glass coverslips (GG-25-Pre) were added to 6-well plates. 0.01% poly-L-ornithine (Sigma, P4597) was added and incubated overnight at 37°C, 5% CO_2_. Wells were washed three times with PBS, and 1 μg/mL of each laminin (Sigma, L2020) and fibronectin (Corning, 356008) diluted in PBS was added to each well, and incubated overnight 37°C, 5% CO_2_. Laminin/fibronectin solution was left in culture vessels until immediately before replating.

Cells were replated on day 21-25 into their final maturation vessels. Cold Accutase (Innovative Cell Technologies, Cat. No. AT104) was added to each well at a volume of 0.15 mL/cm^2^ (1 mL/well of 6-well plate), and incubated at 37°C, 5% CO_2_ for 45 min. Cells were triturated gently with a P1000 pipette and collected for centrifugation. Cells were pelleted at 500 x g, 5 min, supernatant was removed, and cells were resuspended in warm supplemented B27 Neurobasal media as on Day 13+, with the addition of 10 μM ROCKi. An aliquot was removed to count cells, and during counting, cells were kept warm in a water bath at 37°C to help preserve viability. Cells were re-plated into their final vessels in warm supplemented B27 Neurobasal media with ROCKi. Neurons were seeded according to the following densities: for 48-well plates (multi-electrode array), 500K cells/well were plated. For 24-well plates (immunofluorescence), 750K cells/well were plated. For 6-well plates (RNA isolation, mass spectrometry experiments), 2.5-3M cells/well were plated. Media was thereafter changed every 3-4 days by removing ∼75% of cell culture media and adding warm, supplemented B27 Neurobasal media (without ROCKi). Media was further supplemented with 1 μg/mL laminin once per week to promote continued cell adhesion. Cells were matured with regular media changes until ready for experiments.

### Immunofluorescence

12mm coverslips (Neuvitro, GG-12-1.5-Pre) used for immunofluorescence were fixed in 4% paraformaldehyde (ThermoFisher, 28908) for 15 min at room temperature, followed by one wash with PBS. Cells were blocked and permeabilized in a single step, using 0.5% Triton-X100 (BioShop, TRX777.500), 3% bovine serum albumin (BSA) (BioShop, ALB001) and 5% goat serum (Cedarlane, CL1200-100) diluted in PBS for 30 min at room temp. Cells were washed twice with PBS, then primary antibodies were added diluted in 0.5% BSA and 0.1% Triton X-100 and incubated overnight at 4°C. The following day, coverslips were washed three times with PBS, and secondary antibodies were added at a 1:500 dilution in 0.5% BSA and 0.1% Triton X-100, followed by incubation for 2 hrs at room temp. Antibodies used are listed in Table S11. Coverslips were then washed three times with PBS and mounted onto microscopy slides using Fluoromount-G (SouthernBiotech, Cat. No. 0100-01). Negative control coverslips were included for each staining combination, in which cells were treated as described, except without the addition of a primary antibody. Immunofluorescent labeling was visualized using a Zeiss LSM880 confocal microscope (Zeiss, Germany), equipped with lasers to visualize DAPI (405 nm), Alexa Fluor 488 (488 nm), Alexa Fluor 594 (555 nm) and Alexa Fluor 647 (639 nm). Microscopy was conducted at the Advanced Optical Microscopy Facility (AOMF, University Health Network, Toronto, Canada). For image quantification, 3 images were taken per coverslip in regions without large clumps of cells, and the percentage of positive cells for a given stain were quantified using HALO (Indica Labs) HighPlex FL v.5.2.2. Thresholds for a positive cell detection were set based on reasonable detection of positive cells, and validated using negative control stains to ensure detection was not based on background fluorescence. The second batch of FOXA2 staining had a higher background signal than the first batch as compared to the negative control, so a more stringent threshold was used to determine cells positive for FOXA2 expression.

### Multi-electrode array (MEA)

Dopamine neurons were seeded at a density of 500 000 cells per well and cultured on black 48-well cytoview MEA plates (Axion Biosystems, Cat. No. M768-tMEA-48B). Prior to plating, plates were coated with poly-L-ornithine and laminin/fibronectin as previously described. Cells were matured until approximately day in-vitro (DIV) 50 prior to use for MEA recordings. Media changes were conducted as described above. MEA recording was conducted using the MaestroPro system (Axion Biosystems, Atlanta, GA). Plates were placed into the recording chamber at 37°C, 5% CO_2_ for 10 min to allow cells to acclimate prior to recording. Extracellular spontaneous electrical activity was recorded, and spike data was analyzed with the AxIS Navigator software (Axion Biosystems) with a 3 kHz Kaiser Window low pass filter and a 200 Hz IIR High Pass filter. Analyzed data was exported as a CSV file and statistical analysis was performed in GraphPad Prism 10 software. Wells with no active electrodes (defined as ≥ 5 spikes/min) were excluded from analysis. 3-5 wells (technical replicates) were plated per patient line, and technical replicates were averaged together to represent one biological replicate per data point. Bursting was defined as ≥ 5 bursts with a ≤ 100 msec inter-spike interval.

### Gene expression assays

Mature dopamine neurons were dissociated by washing wells with PBS and triturating cells with a P1000 pipettor. Cells were spun down at 500 x g, 5 min, and supernatant was removed. RNA was extracted using RNeasy columns (Qiagen, Cat. No. 74104) according to manufacturer’s instructions for cell pellets, including treatment with RNase-free DNase (Qiagen, Cat. No. 79254). RNA was converted to cDNA using SuperScript IV VILO Master Mix with ezDNAse (ThermoFisher, 11766050). Neuronal cultures used for gene expression assays were matured to DIV 60-73.

Qiagen 384-well RT^2^ profiler PCR human dopamine and serotonin pathway arrays (Qiagen, 330231) were loaded with 400 ng of cDNA, and completed to 10 μL/well as per manufacturer’s recommendations, using RT^2^ SYBR Green qPCR Master Mix (Qiagen, 330502). Plates were set to run on a BioRad CFX384 thermocycler (BioRad, California), according to the following parameters: 10 min hot start at 95°C, followed by 40 cycles of 95°C for 10 sec, then 60°C for 60 sec, with a ramp rate of 1°C/sec between steps, and an image capture at the end of each cycle. Cq values were extracted using BioRad CFX manager software. Gene expression for each cell line was measured in a single technical replicate, and normalized to the expression of 5 housekeeping genes (*ACTB, B2M, GAPDH, HPRT1, RPLP0*). Expression values were calculated as 2^-ΔΔCt^ scores, whereby ΔCt = Ct gene of interest – Ct housekeeping gene average, and ΔΔCt = ΔCt sample – ΔCt healthy control average.

Endocannabinoid genes expression was measured using RT^2^ qPCR primer assays (Qiagen, Cat. No. 330001) for the following targets: *DAGLA* (GeneGlobe ID PPH14872A), *DAGLB* (GeneGlobe ID PPH12132A), *CNR1* (GeneGlobe ID PPH01504A), *ACTB* (GeneGlobe ID PPH00073G), *GAPDH* (GeneGlobe ID PPH00150F). 0.6 ng of cDNA was loaded per reaction, with 0.4 μL RT^2^ qPCR primer, 5 μL RT^2^ SYBR Green qPCR Master Mix (Qiagen, 330502) completed to 10 μL with water in technical triplicates. Plates were set to run on a BioRad CFX384 thermocycler (BioRad, California), according to the following parameters: 10 min hot start at 95°C, followed by 45 cycles of 95°C for 10 sec, then 60°C for 60 sec, with a ramp rate of 1°C/sec between steps, and an image capture at the end of each cycle. Cq values were extracted using BioRad CFX manager software. Within technical triplicates, readings with a Cq value > 1 standard deviation from the mean of the triplicate were removed from analysis. To control for inter-assay variability, a reference sample was made by pooling cDNA from multiple samples and expression of all five genes was measured in the reference sample on each plate. Expression values were calculated as 2^-ΔΔCt^ scores, whereby ΔCt = Ct gene of interest – Ct housekeeping gene average, and ΔΔCt = ΔCt sample – ΔCt reference sample.

### Mitochondrial calcium imaging

Dopamine neurons for mitochondrial calcium imaging were generated according to the same protocol described above with minor modifications, pausing them at the precursor stage according to a published protocol (*88*). Briefly, at day 11, neurons were re-plated by adding room temperature Accutase (Innovative Cell Technologies, Cat. No. AT104) for 15 min, pelleting cells at 500 x g, 5 min, followed by trituration with a P1000 pipettor. Cells were replated at 2/3 density by volume into 1:50 Geltrex (Gibco, A1413302) coated 6-well plates. Replating media consisted of the ratios used for day 10 during the differentiation process (10% Knockout serum DMEM, 90% Neurobasal N2/B27), supplemented with 100 nM LDN193189, 3 μM CHIR99021 and 10 μM ROCKi. Cells were maintained in this supplemented media, minus ROCKi after replating, with daily media changes consisting of alternating half and full media changes. Precursors were passaged three times before use for maturation at ½ density by volume, then cryopreserved in their regular culture media with 10% DMSO (Sigma, D2438), and thawed into 6-well plates when ready for use. Cells were allowed to recover for 48 hours in their regular culture media, then neuronal maturation was continued as described from day 11 in 100% Neurobasal B27 media. On day 21-25, 2 million cells were replated into PDL and laminin/fibronectin-coated imaging dishes (Ibidi, Cat. No. 81156-400) in a culture volume of 2 mL, and matured with media changes every 3-4 days as previously described.

At DIV50, cells were washed once in warm HBSS (Gibco, 14025092), followed by incubation with 1 mL of HBSS containing 0.4 μL of 5 mM Rhod-2, AM in DMSO (Invitrogen, R1244) and either 0.5 μL of DMSO (Sigma, D2438) or 0.5 μL of 2 mM rimonabant in DMSO (Cayman Chemical, 9000484) [final concentration of Rhod-2 was 2 μM, final concentration of rimonabant was 1 μM, final concentration of DMSO was 0.09%) for 30 min at 37°C, 5% CO_2_. Cells were then washed 3 times with warm HBSS, followed by addition of 1 mL of warm HBSS supplemented with 0.1% BSA (BioShop, ALB001) [stock 10% BSA solution filtered with 0.45 μm syringe filter]. Dishes were imaged on a Zeiss AxioObserver 7 microscope (Zeiss, Germany), equipped with a filter set for Cy3 imaging (Ex: 545/25, Em: 605/70) and a live imaging chamber at 37°C, 5% CO_2_. Cells were imaged for 2 min at 1 frame per second with definite focus activated. Without disturbing the imaging dish placement, 500 μL of HBSS with 0.1% BSA containing either 0.5 μL DMSO or 0.5 μL of 600 nM 2-AG in DMSO (Cayman Chemical, 62160) was added to cells [final concentration of 2-AG 200 nM]. Cells were incubated for 5 min, then imaged for 2 min at 1 frame per second. Fluorescence intensity analysis was conducted in Fiji. Cells for analysis were chosen based on cells which showed calcium fluctuation during the baseline imaging period and which appeared well loaded with dye. Regions of interest were drawn around chosen cells, and fluorescence intensity was measured across the imaging time course. The second minute of baseline recording was averaged to obtain F_0_ for each cell, and the fluorescence intensity for those cells was following drug addition and incubation was normalized to their own baseline (F/F_0_). Area under the curve (AUC) was obtained for the post-drug recording using GraphPad 10 (GraphPad, La Jolla, California). Outliers were removed using Rout (Q = 1.0%).

ΔF/F_0_ calcium traces and the average number of peaks were calculated using RStudio (Boston, MA) as described in (*89*). A custom code (available in supplementary text) was used to measure inter-spike interval (ISI) and spike amplitude using the described ΔF/F_0_ calcium trace. The code used to measure ISI and amplitude was generated with assistance from ChatGPT. Each trace was first smoothed with a moving average filter, and the baseline was calculated as the 10th percentile of the smoothed trace. Spikes were identified by detecting segments of the trace exceeding a threshold (0.005 above baseline, except for 3 samples with low spike amplitudes, where the baseline was set to 0.002, approximately half of the spike amplitude), with a refractory period of 1 second applied to prevent multiple detections of the same spike. For each detected spike, the peak amplitude was calculated by identifying the maximum value within a specified window around the spike, subtracting the baseline. The inter-spike interval (ISI) was calculated as the time difference between consecutive spikes.

### 2-AG enzyme-linked immunosorbent assay (ELISA)

Dopamine neuron media was collected from cells cultured in 24-well plates on 12mm glass coverslips and kept on ice while the assay was prepared. Following media collection, cells from each well which media was collected from were lysed using 1X RIPA buffer (Cell Signaling Technology, 9806). Protein levels in lysate were quantified using the Pierce BCA protein assay (ThermoFisher, 23225) to normalize 2-AG levels to the number of cells per well. Media from healthy control neurons was diluted 2:3 in PBS (Gibco, 10010023), while media from BD neurons was diluted 1:2 in PBS. The 2-AG ELISA (Abbexa, abx258337, lot # E2405978J) was performed according to manufacturer’s recommendations. 2-AG levels were interpreted based on a standard curve, and multiplied by their respective dilution factor to obtain the original 2-AG concentration. 2-AG levels per well tested were normalized to the total protein concentration of that well. The assay was performed with n = 3 technical triplicates per well tested, and n = 3 independent differentiations (biological replicates) for each cell line tested. Data points represent the average of technical replicates measured from one well of one cell line. Data was graphed in GraphPad Prism 10 (GraphPad, La Jolla, California).

### Mass-spectrometry: Endocannabinoids and lipid mediators in iPSC-derived neurons

Mass spectrometry was conducted at the SPARC biocentre (SickKids, Toronto, Ontario) as described below. For baseline comparisons of HC and BD neuron lipid levels, cell culture media was removed 72 hours after the last media change, and 1 mL of cold Accutase was added to dopamine neurons cultured in 6 well plate. Cells were incubated at 37°C, 5% CO_2_ for 25 minutes, and re-suspended by pipetting with a P1000 pipettor. Cells were centrifuged for 5 minutes, 500 x g, then re-suspended in PBS and counted. 2 million cells were pelleted, then supernatant was removed and cells were stored at −80°C until analysis.

For BD comparison of DMSO and DO34 treated cells, half of the media was removed, and replaced with 1mL media containing either 0.1% DMSO or 1 μM DO34 (Sigma-Aldrich, Cat. No. SML2732) for a final concentration of 500 nM DO34. 8 hours later, cell culture supernatant was removed and cells were collected as described above.

#### For endocannabinoids

The method for the quantification of arachidonoylethanolamine (AEA) and 2-arachidonoylgycerol (2-AG) was adapted from (*90*). HPLC-grade hexanes, acetonitrile and methanol were purchased from Caledon Laboratories Ltd. (Georgetown, ON). The internal standard, analytical standards and reagents utilized were purchased from Sigma Aldrich (St. Louis, MO). Oasis HLB 1 cc (30 mg) extraction cartridges were purchased from Waters^TM^ (Milford, MA).

2 million cell pellets were resuspended in ultra-pure water. Samples were sonicated for 1 minute on ice using a Fisher Scientific Sonic Dismembrator 550. Following sonication, samples, FAE standards (constituting standard curves) were transferred to set of Eppendorf tubes, brought to a total volume of 1 mL with water, spiked with deuterated internal standard oleoylethanolamine-d4 (OEA-d4), mixed by vortex and centrifuged at 500 g for 10 minutes at 4°C.

Supernatants were loaded onto preconditioned (2 x 1 mL methanol then 2 x 1 mL water) Oasis HLB 1 cc (30 mg) extraction cartridges (Waters). The cartridges were washed twice with 1 mL of 40/60 methanol/water and then compounds were eluted into conical tubes using 2 mL of acetonitrile. The acetonitrile eluates were evaporated under a gentle flow of nitrogen gas and the residues were reconstituted in 150 μL of acetonitrile.

AEA and 2-AG were analyzed by LC-MS/MS. Samples were injected onto a Kinetex XB-C18 50 x 3.0 mm column (Phenomenex, Torrance, CA) on an Agilent 1290 LC system coupled to a Sciex Q-Trap 5500 mass spectrometer (AB Sciex, Concord, ON, Canada) operated in positive electrospray ionization (ESI) mode. Samples were eluted using a gradient of A) 0.1% formic acid and B) 0.1% formic acid in acetonitrile. Analytes were detected in multiple reaction monitoring (MRM) mode using Q1 and Q3 for the following transitions: AEA (m/z 348.3/62.0), 2-AG (m/z 379.3/287.3) and OEA-d4 (m/z 330.25/66.1). Data was collected and analysed using SCIEX Analyst v1.7 by plotting the sample peak area ratios (Analyte peak area/Internal Standard peak area) of individual lipid mediators against their corresponding standard curves generated from calibration mixes.

#### For lipid mediators

All lipid mediators and their related deuterated standards used in this study were purchased from Cayman Chemicals Co. (Ann Arbor, MI). All HPLC-grade solvents and propionic acid were purchased from Caledon Laboratories Ltd (Georgetown, ON). Lipid mediators are partially sensitive to light. Sample preparation was carried out under reduced light conditions under cold conditions (4°C). All glassware used in this protocol was siliconized.

Cell pellets (2 million) were resuspended in 1 mL ultra-pure water. Samples were sonicated for 1 minute on ice using a Fisher Scientific Sonic Dismembrator 550. Following sonication, samples and various point of the standard curves (in 1 mL) were spiked with a mixture (1 ng each) of deuterated analogs of lipid mediators, acidified to pH 3 with 0.1 N HCl and extracted three times with 4 mL ethyl acetate. The ethyl acetate layers were washed to neutrality with water, pooled into a set of siliconized conical tubes and evaporated to dryness under a stream of nitrogen. Residues were reconstituted into 100 µL acetonitrile/water/acetic acid (30/70/0.02) and transferred to siliconized micro-inserts for analysis by LC/MS/MS.

Lipid mediators are measured by liquid chromatography-tandem mass spectrometry using an Agilent 1290 LC system coupled to a Sciex Q-Trap 5500 mass spectrometer (AB Sciex, Concord, ON, Canada) in negative electrospray ionization (ESI) mode by MRM data acquisition with an Agilent 1290 HPLC). Chromatography is performed on a Kinetex C18 column (100 x 4.6 mm, 5 µ particle sizes) (Phenomenex, Torrance, CA). The HPLC flow is maintained at 800 µL/minute with a gradient consisting of: A= Water/Acetonitrile (90/10) + 0.02% acetic acid and B = Acetonitrile/Isopropanol with a total run time of 19 minutes. Quantification was done on Multiquant 3.0.1 software (ABSciex: Framingham, Massachusetts, USA) by plotting the sample peak area ratios (Analyte peak area/Internal Standard peak area) of individual lipid mediators against their corresponding standard curves generated from calibration mixes of lipid mediators from 0.01 ng to 10 ng. For cell pellets that were more or less than 2M cells, ng lipid values were multiplied by a ratio to normalize to the equivalent value in 2M cells. Mass spectrometry data was plotted using GraphPad 10 (GraphPad, La Jolla, California).

### Data analysis and statistics

Data analysis and statistics have been described throughout the methods section within their appropriate methodology. Data was plotted using R Studio, GraphPad 10, or IBM SPSS version 31.0.0. Raster plots were generated using Axion NeuralMetrics tool. Outliers were removed using Rout (Q = 1.0%) within GraphPad software, with the exception of DO34-treated dopamine neurons in which a principal component analysis generated using R Studio was used to identify an outlying sample. All biological replicates for iPSC work consist of independent differentiations from iPSC. Data from youth with a diagnosis of BD was analyzed using SPSS 31.0.0, and DFFITS along with BD subtype endocannabinoid difference plots was generated using R Studio. FACE-BD analysis was conducted in R Studio or GraphPad 10.

## Supporting information

Supplementary Files Merged

## Acknowledgments

The authors would like to thank Dr. Denis Reynaud at the SPARC facility, SickKids Hospital, Toronto, for helpful discussions surrounding mass-spectrometry experimental set-up, including running the assays. AI (ChatGPT) was used in assistance with generating the code to evaluate inter-spike interval and spike amplitude for calcium imaging; the authors take full responsibility for the analyzed data.

## Funding

Toronto Cannabis and Cannabinoid Consortium Fellowship and Professional Development Award (PP)

Ontario Graduate Scholarship (PP)

BranchOut Neurological Foundation Graduate Grant (PP) Canada Research Chairs Program CRC-2024-00213 (WS) Canadian Institutes of Health Research Team Grant 176444 (WS)

Canadian Institutes of Health Research Project Grant PJT-159711 (WS) National Health and Medical Research Council Leadership 3 Investigator grant GNT2017131 (MB)

Canadian Institutes of Health Research Project Grant PJT-173364 (RAR) Canadian Institutes of Health Research Project Grant PJT-203971 (RAR)

Canada Research Chairs Program – Tier 2 – Molecular Pharmacology of Mood Disorders (ACA)

Canadian Institutes of Health Research Project Grant #505547 (ACA)

Brain and Behaviour Research Foundation (NARSAD independent investigator grant) (ACA)

## Author contributions

Conceptualization: PP, RAR, ACA

Methodology: PP, JC, LMB, SEP, SSS, SWR, MKD, AAS, CI, JMB, WS, AYT, BIG

Investigation: PP, JC, LMB, SEP, SSS, SWR, MKD, AAS, CI, JB

Resources: BA, VA, PC, CD, BE, EH, AL, ML, EO, MP, RS, LS, PR, PML, JD,

RR, MW, AY, PLC, KW, MB, BIG

Visualization: PP, RAR, ACA Supervision: RAR, ACA Writing—original draft: PP

Writing—review & editing: JC, LMB, SEP, SSS, SWR, MKD, AAA, CI, JB, BD, VA, PC, CD, BE, EH, AL, ML, EO, MP, RS, LS, PR, PML, JD, RR, MW, AY, KKS, PLC, MAF, JMB, WS, AYT, KW, MB, BIG, RAR, ACA

## Data and materials availability

All data produced in the present study are available upon reasonable request to the authors. Mass-spectrometry data for dopamine neurons, alongside data used in individual figures will be submitted alongside publication of the manuscript, with the exception of patient data due to concerns about patient confidentiality.

## References

1. B. Singh, H. A. Swartz, A. B. Cuellar-Barboza, A. Schaffer, T. Kato, A. Dols, S. H. Sperry, A. B. Vassilev, K. E. Burdick, M. A. Frye, Bipolar disorder. Lancet, (2025).

2. M. L. Phillips, D. J. Kupfer, Bipolar disorder diagnosis: challenges and future directions. Lancet 381, 1663–1671 (2013).

3. V. C. Fung, L. N. Overhage, L. G. Sylvia, N. A. Reilly-Harrington, M. Kamali, K. Gao, R. C. Shelton, T. A. Ketter, W. V. Bobo, M. E. Thase, J. R. Calabrese, M. Tohen, T. Deckersbach, A. A. Nierenberg, Complex polypharmacy in bipolar disorder: Side effect burden, adherence, and response predictors. J Affect Disord 257, 17–22 (2019).

4. A. M. Morsel, M. Morrens, B. Sabbe, An overview of pharmacotherapy for bipolar I disorder. Expert Opin Pharmacother 19, 203–222 (2018).

5. M. Berk, S. Dodd, M. Kauer-Sant’anna, G. S. Malhi, M. Bourin, F. Kapczinski, T. Norman, Dopamine dysregulation syndrome: implications for a dopamine hypothesis of bipolar disorder. Acta Psychiatr Scand Suppl, 41–49 (2007).

6. A. H. Ashok, T. R. Marques, S. Jauhar, M. M. Nour, G. M. Goodwin, A. H. Young, O. D. Howes, The dopamine hypothesis of bipolar affective disorder: the state of the art and implications for treatment. Mol Psychiatry 22, 666–679 (2017).

7. J. K. Zubieta, P. Huguelet, L. E. Ohl, R. A. Koeppe, M. R. Kilbourn, J. M. Carr, B. J. Giordani, K. A. Frey, High vesicular monoamine transporter binding in asymptomatic bipolar I disorder: sex differences and cognitive correlates. Am J Psychiatry 157, 1619–1628 (2000).

8. S. H. Koslow, J. W. Maas, C. L. Bowden, J. M. Davis, I. Hanin, J. Javaid, CSF and urinary biogenic amines and metabolites in depression and mania. A controlled, univariate analysis. Arch Gen Psychiatry 40, 999–1010 (1983).

9. L. V. Moran, J. P. Skinner, A. K. Shinn, K. Nielsen, V. Rao, S. T. Taylor, T. R. Cohen, C. Erkol, J. Merchant, C. A. Mujica, R. H. Perlis, D. Ongur, Risk of Incident Psychosis and Mania With Prescription Amphetamines. Am J Psychiatry 181, 901–909 (2024).

10. M. Peet, S. Peters, Drug-induced mania. Drug Saf 12, 146–153 (1995).

11. R. W. Logan, C. A. McClung, Animal models of bipolar mania: The past, present and future. Neuroscience 321, 163–188 (2016).

12. A. Cipriani, C. Barbui, G. Salanti, J. Rendell, R. Brown, S. Stockton, M. Purgato, L. M. Spineli, G. M. Goodwin, J. R. Geddes, Comparative efficacy and acceptability of antimanic drugs in acute mania: a multiple-treatments meta-analysis. Lancet 378, 1306–1315 (2011).

13. P. Zubiaur, P. Soria-Chacartegui, G. Villapalos-Garcia, J. J. Gordillo-Perdomo, F. Abad-Santos, The pharmacogenetics of treatment with olanzapine. Pharmacogenomics 22, 939–958 (2021).

14. T. C. Chopko, C. W. Lindsley, Classics in Chemical Neuroscience: Risperidone. ACS Chem Neurosci 9, 1520–1529 (2018).

15. M. A. Frye, J. A. Sanchez-Ruiz, D. N. Ali, N. Nunez, K. Lindstrom, V. K. Pazdernik, N. Mori, B. Singh, A. B. Cuellar-Barboza, G. Georgiev, M. Veldic, A. Ozerdem, J. M. Biernacka, S. L. McElroy, Pooled analysis assessing the efficacy and safety of amphetamine derivative adjunctive therapy for bipolar depression. J Affect Disord 414, 122257 (2026).

16. N. A. Nunez, B. Singh, F. Romo-Nava, B. Joseph, M. Veldic, A. Cuellar-Barboza, A. Cabello Arreola, J. L. Vande Voort, P. Croarkin, K. M. Moore, J. Biernacka, S. L. McElroy, M. A. Frye, Efficacy and tolerability of adjunctive modafinil/armodafinil in bipolar depression: A meta-analysis of randomized controlled trials. Bipolar Disord 22, 109–120 (2020).

17. R. H. McAllister-Williams, N. Goudie, L. Azim, V. Bartle, M. Berger, C. Butcher, T. Chadwick, E. Clare, P. Courtney, L. Dixon, N. Duffelen, T. Fouweather, W. Gann, J. Geddes, S. Gupta, B. Hall, T. Helter, P. Hindmarch, E. M. Holstein, W. Lawrence, P. Mawson, I. McKinnon, A. Milne, A. Molloy, A. Moore, R. Morriss, A. Nakulan, J. Simon, D. Smith, B. Stokes-Crossley, P. R. Stokes, A. Swain, A. Taiwo, Z. Walmsley, C. Weetman, A. H. Young, S. Watson, A randomised double-blind, placebo-controlled trial of pramipexole in addition to mood stabilisers for patients with treatment-resistant bipolar depression (the PAX-BD study). J Psychopharmacol 39, 106–120 (2025).

18. P. J. Harrison, N. Hall, A. Mould, N. Al-Juffali, E. M. Tunbridge, Cellular calcium in bipolar disorder: systematic review and meta-analysis. Mol Psychiatry 26, 4106–4116 (2021).

19. N. Mullins, A. J. Forstner, K. S. O’Connell, B. Coombes, J. R. I. Coleman, Z. Qiao, T. D. Als, T. B. Bigdeli, S. Borte, J. Bryois, A. W. Charney, O. K. Drange, M. J. Gandal, S. P. Hagenaars, M. Ikeda, N. Kamitaki, M. Kim, K. Krebs, G. Panagiotaropoulou, B. M. Schilder, L. G. Sloofman, S. Steinberg, V. Trubetskoy, B. S. Winsvold, H. H. Won, L. Abramova, K. Adorjan, E. Agerbo, M. Al Eissa, D. Albani, N. Alliey-Rodriguez, A. Anjorin, V. Antilla, A. Antoniou, S. Awasthi, J. H. Baek, M. Baekvad-Hansen, N. Bass, M. Bauer, E. C. Beins, S. E. Bergen, A. Birner, C. Bocker Pedersen, E. Boen, M. P. Boks, R. Bosch, M. Brum, B. M. Brumpton, N. Brunkhorst-Kanaan, M. Budde, J. Bybjerg-Grauholm, W. Byerley, M. Cairns, M. Casas, P. Cervantes, T. K. Clarke, C. Cruceanu, A. Cuellar-Barboza, J. Cunningham, D. Curtis, P. M. Czerski, A. M. Dale, N. Dalkner, F. S. David, F. Degenhardt, S. Djurovic, A. L. Dobbyn, A. Douzenis, T. Elvsashagen, V. Escott-Price, I. N. Ferrier, A. Fiorentino, T. M. Foroud, L. Forty, J. Frank, O. Frei, N. B. Freimer, L. Frisen, K. Gade, J. Garnham, J. Gelernter, M. Giortz Pedersen, I. R. Gizer, S. D. Gordon, K. Gordon-Smith, T. A. Greenwood, J. Grove, J. Guzman-Parra, K. Ha, M. Haraldsson, M. Hautzinger, U. Heilbronner, D. Hellgren, S. Herms, P. Hoffmann, P. A. Holmans, L. Huckins, S. Jamain, J. S. Johnson, J. L. Kalman, Y. Kamatani, J. L. Kennedy, S. Kittel-Schneider, J. A. Knowles, M. Kogevinas, M. Koromina, T. M. Kranz, H. R. Kranzler, M. Kubo, R. Kupka, S. A. Kushner, C. Lavebratt, J. Lawrence, M. Leber, H. J. Lee, P. H. Lee, S. E. Levy, C. Lewis, C. Liao, S. Lucae, M. Lundberg, D. J. MacIntyre, S. H. Magnusson, W. Maier, A. Maihofer, D. Malaspina, E. Maratou, L. Martinsson, M. Mattheisen, S. A. McCarroll, N. W. McGregor, P. McGuffin, J. D. McKay, H. Medeiros, S. E. Medland, V. Millischer, G. W. Montgomery, J. L. Moran, D. W. Morris, T. W. Muhleisen, N. O’Brien, C. O’Donovan, L. M. Olde Loohuis, L. Oruc, S. Papiol, A. F. Pardinas, A. Perry, A. Pfennig, E. Porichi, J. B. Potash, D. Quested, T. Raj, M. H. Rapaport, J. R. DePaulo, E. J. Regeer, J. P. Rice, F. Rivas, M. Rivera, J. Roth, P. Roussos, D. M. Ruderfer, C. Sanchez-Mora, E. C. Schulte, F. Senner, S. Sharp, P. D. Shilling, E. Sigurdsson, L. Sirignano, C. Slaney, O. B. Smeland, D. J. Smith, J. L. Sobell, C. Soholm Hansen, M. Soler Artigas, A. T. Spijker, D. J. Stein, J. S. Strauss, B. Swiatkowska, C. Terao, T. E. Thorgeirsson, C. Toma, P. Tooney, E. E. Tsermpini, M. P. Vawter, H. Vedder, J. T. R. Walters, S. H. Witt, S. Xi, W. Xu, J. M. K. Yang, A. H. Young, H. Young, P. P. Zandi, H. Zhou, L. Zillich, H. A.-I. Psychiatry, R. Adolfsson, I. Agartz, M. Alda, L. Alfredsson, G. Babadjanova, L. Backlund, B. T. Baune, F. Bellivier, S. Bengesser, W. H. Berrettini, D. H. R. Blackwood, M. Boehnke, A. D. Borglum, G. Breen, V. J. Carr, S. Catts, A. Corvin, N. Craddock, U. Dannlowski, D. Dikeos, T. Esko, B. Etain, P. Ferentinos, M. Frye, J. M. Fullerton, M. Gawlik, E. S. Gershon, F. S. Goes, M. J. Green, M. Grigoroiu-Serbanescu, J. Hauser, F. Henskens, J. Hillert, K. S. Hong, D. M. Hougaard, C. M. Hultman, K. Hveem, N. Iwata, A. V. Jablensky, I. Jones, L. A. Jones, R. S. Kahn, J. R. Kelsoe, G. Kirov, M. Landen, M. Leboyer, C. M. Lewis, Q. S. Li, J. Lissowska, C. Lochner, C. Loughland, N. G. Martin, C. A. Mathews, F. Mayoral, S. L. McElroy, A. M. McIntosh, F. J. McMahon, I. Melle, P. Michie, L. Milani, P. B. Mitchell, G. Morken, O. Mors, P. B. Mortensen, B. Mowry, B. Muller-Myhsok, R. M. Myers, B. M. Neale, C. M. Nievergelt, M. Nordentoft, M. M. Nothen, M. C. O’Donovan, K. J. Oedegaard, T. Olsson, M. J. Owen, S. A. Paciga, C. Pantelis, C. Pato, M. T. Pato, G. P. Patrinos, R. H. Perlis, D. Posthuma, J. A. Ramos-Quiroga, A. Reif, E. Z. Reininghaus, M. Ribases, M. Rietschel, S. Ripke, G. A. Rouleau, T. Saito, U. Schall, M. Schalling, P. R. Schofield, T. G. Schulze, L. J. Scott, R. J. Scott, A. Serretti, C. Shannon Weickert, J. W. Smoller, H. Stefansson, K. Stefansson, E. Stordal, F. Streit, P. F. Sullivan, G. Turecki, A. E. Vaaler, E. Vieta, J. B. Vincent, I. D. Waldman, T. W. Weickert, T. Werge, N. R. Wray, J. A. Zwart, J. M. Biernacka, J. I. Nurnberger, S. Cichon, H. J. Edenberg, E. A. Stahl, A. McQuillin, A. Di Florio, R. A. Ophoff, O. A. Andreassen, Genome-wide association study of more than 40,000 bipolar disorder cases provides new insights into the underlying biology. Nat Genet 53, 817–829 (2021).

20. G. W. Zamponi, J. Striessnig, A. Koschak, A. C. Dolphin, The Physiology, Pathology, and Pharmacology of Voltage-Gated Calcium Channels and Their Future Therapeutic Potential. Pharmacol Rev 67, 821–870 (2015).

21. K. S. O’Connell, M. Koromina, T. van der Veen, T. Boltz, F. S. David, J. M. K. Yang, K. H. Lin, X. Wang, J. R. I. Coleman, B. L. Mitchell, C. C. McGrouther, A. V. Rangan, P. A. Lind, E. Koch, A. Harder, N. Parker, J. Bendl, K. Adorjan, E. Agerbo, D. Albani, S. Alemany, N. Alliey-Rodriguez, T. D. Als, T. F. M. Andlauer, A. Antoniou, H. Ask, N. Bass, M. Bauer, E. C. Beins, T. B. Bigdeli, C. B. Pedersen, M. P. Boks, S. Borte, R. Bosch, M. Brum, B. M. Brumpton, N. Brunkhorst-Kanaan, M. Budde, J. Bybjerg-Grauholm, W. Byerley, J. Cabana-Dominguez, M. J. Cairns, B. Carpiniello, M. Casas, P. Cervantes, C. Chatzinakos, H. C. Chen, T. Clarence, T. K. Clarke, I. Claus, B. Coombes, E. C. Corfield, C. Cruceanu, A. Cuellar-Barboza, P. M. Czerski, K. Dafnas, A. M. Dale, N. Dalkner, F. Degenhardt, J. R. DePaulo, S. Djurovic, O. K. Drange, V. Escott-Price, A. H. Fanous, F. T. Fellendorf, I. N. Ferrier, L. Forty, J. Frank, O. Frei, N. B. Freimer, J. F. Fullard, J. Garnham, I. R. Gizer, S. D. Gordon, K. Gordon-Smith, T. A. Greenwood, J. Grove, J. Guzman-Parra, T. H. Ha, T. Hahn, M. Haraldsson, M. Hautzinger, A. Havdahl, U. Heilbronner, D. Hellgren, S. Herms, I. B. Hickie, P. Hoffmann, P. A. Holmans, M. C. Huang, M. Ikeda, S. Jamain, J. S. Johnson, L. Jonsson, J. L. Kalman, Y. Kamatani, J. L. Kennedy, E. Kim, J. Kim, S. Kittel-Schneider, J. A. Knowles, M. Kogevinas, T. M. Kranz, K. Krebs, S. A. Kushner, C. Lavebratt, J. Lawrence, M. Leber, H. J. Lee, C. Liao, S. Lucae, M. Lundberg, D. J. MacIntyre, W. Maier, A. X. Maihofer, D. Malaspina, M. Manchia, E. Maratou, L. Martinsson, M. Mattheisen, N. W. McGregor, M. G. McInnis, J. D. McKay, H. Medeiros, A. Meyer-Lindenberg, V. Millischer, D. W. Morris, P. Moutsatsou, T. W. Muhleisen, C. O’Donovan, C. M. Olsen, G. Panagiotaropoulou, S. Papiol, A. F. Pardinas, H. Y. Park, A. Perry, A. Pfennig, C. Pisanu, J. B. Potash, D. Quested, M. H. Rapaport, E. J. Regeer, J. P. Rice, M. Rivera, E. C. Schulte, F. Senner, A. Shadrin, P. D. Shilling, E. Sigurdsson, L. Sindermann, L. Sirignano, D. Siskind, C. Slaney, L. G. Sloofman, O. B. Smeland, D. J. Smith, J. L. Sobell, M. Soler Artigas, D. J. Stein, F. Stein, M. H. Su, H. Sung, B. Swiatkowska, C. Terao, M. Tesfaye, M. Tesli, T. E. Thorgeirsson, J. G. Thorp, C. Toma, L. Tondo, P. A. Tooney, S. J. Tsai, E. E. Tsermpini, M. P. Vawter, H. Vedder, A. Vreeker, J. T. R. Walters, B. S. Winsvold, S. H. Witt, H. H. Won, R. Ye, A. H. Young, P. P. Zandi, L. Zillich, T. andMe Research, R. Adolfsson, M. Alda, L. Alfredsson, L. Backlund, B. T. Baune, F. Bellivier, S. Bengesser, W. H. Berrettini, J. M. Biernacka, M. Boehnke, A. D. Borglum, G. Breen, V. J. Carr, S. Catts, S. Cichon, A. Corvin, N. Craddock, U. Dannlowski, D. Dikeos, B. Etain, P. Ferentinos, M. Frye, J. M. Fullerton, M. Gawlik, E. S. Gershon, F. S. Goes, M. J. Green, M. Grigoroiu-Serbanescu, J. Hauser, F. A. Henskens, J. Hjerling-Leffler, D. M. Hougaard, K. Hveem, N. Iwata, I. Jones, L. A. Jones, R. S. Kahn, J. R. Kelsoe, T. Kircher, G. Kirov, P. H. Kuo, M. Landen, M. Leboyer, Q. S. Li, J. Lissowska, C. Lochner, C. Loughland, J. J. Luykx, N. G. Martin, C. A. Mathews, F. Mayoral, S. L. McElroy, A. M. McIntosh, F. J. McMahon, S. E. Medland, I. Melle, L. Milani, P. B. Mitchell, G. Morken, O. Mors, P. B. Mortensen, B. Muller-Myhsok, R. M. Myers, W. Myung, B. M. Neale, C. M. Nievergelt, M. Nordentoft, M. M. Nothen, J. I. Nurnberger, M. C. O’Donovan, K. J. Oedegaard, T. Olsson, M. J. Owen, S. A. Paciga, C. Pantelis, C. N. Pato, M. T. Pato, G. P. Patrinos, J. M. Pawlak, J. A. Ramos-Quiroga, A. Reif, E. Z. Reininghaus, M. Ribases, M. Rietschel, S. Ripke, G. A. Rouleau, P. Roussos, T. Saito, U. Schall, M. Schalling, P. R. Schofield, T. G. Schulze, L. J. Scott, R. J. Scott, A. Serretti, J. W. Smoller, A. Squassina, E. A. Stahl, H. Stefansson, K. Stefansson, E. Stordal, F. Streit, P. F. Sullivan, G. Turecki, A. E. Vaaler, E. Vieta, J. B. Vincent, I. D. Waldman, C. S. Weickert, T. W. Weickert, T. Werge, D. C. Whiteman, J. A. Zwart, H. J. Edenberg, A. McQuillin, A. J. Forstner, N. Mullins, A. Di Florio, R. A. Ophoff, O. A. Andreassen, C. Bipolar Disorder Working Group of the Psychiatric Genomics, Genomics yields biological and phenotypic insights into bipolar disorder. Nature 639, 968–975 (2025).

22. K. Iwamoto, C. Kakiuchi, M. Bundo, K. Ikeda, T. Kato, Molecular characterization of bipolar disorder by comparing gene expression profiles of postmortem brains of major mental disorders. Mol Psychiatry 9, 406–416 (2004).

23. A. Cipriani, K. Saunders, M. J. Attenburrow, J. Stefaniak, P. Panchal, S. Stockton, T. A. Lane, E. M. Tunbridge, J. R. Geddes, P. J. Harrison, A systematic review of calcium channel antagonists in bipolar disorder and some considerations for their future development. Molecular Psychiatry 21, 1324–1332 (2016).

24. S. A. Walton, M. Berk, S. Brook, Superiority of lithium over verapamil in mania: a randomized, controlled, single-blind trial. J Clin Psychiatry 57, 543–546 (1996).

25. Z. Freyberg, A. C. Andreazza, C. A. McClung, M. L. Phillips, Linking Mitochondrial Dysfunction, Neurotransmitter, and Neural Network Abnormalities and Mania: Elucidating Neurobiological Mechanisms of the Therapeutic Effect of the Ketogenic Diet in Bipolar Disorder. Biol Psychiatry Cogn Neurosci Neuroimaging 10, 267–277 (2025).

26. A. Gimenez-Palomo, H. Andreu, O. de Juan, L. Olivier, I. Ochandiano, L. Ilzarbe, M. Valenti, A. Stoppa, C. D. Llach, G. Pacenza, A. C. Andreazza, M. Berk, E. Vieta, I. Pacchiarotti, Mitochondrial Dysfunction as a Biomarker of Illness State in Bipolar Disorder: A Critical Review. Brain Sci 14, (2024).

27. L. L. Walkon, J. O. Strubbe-Rivera, J. N. Bazil, Calcium Overload and Mitochondrial Metabolism. Biomolecules 12, (2022).

28. R. Mechoulam, L. A. Parker, The endocannabinoid system and the brain. Annu Rev Psychol 64, 21–47 (2013).

29. R. M. Murray, A. Englund, A. Abi-Dargham, D. A. Lewis, M. Di Forti, C. Davies, M. Sherif, P. McGuire, D. C. D’Souza, Cannabis-associated psychosis: Neural substrate and clinical impact. Neuropharmacology 124, 89–104 (2017).

30. Z. Justinova, R. A. Mangieri, M. Bortolato, S. I. Chefer, A. G. Mukhin, J. R. Clapper, A. R. King, G. H. Redhi, S. Yasar, D. Piomelli, S. R. Goldberg, Fatty acid amide hydrolase inhibition heightens anandamide signaling without producing reinforcing effects in primates. Biol Psychiatry 64, 930–937 (2008).

31. M. W. Buczynski, L. H. Parsons, Quantification of brain endocannabinoid levels: methods, interpretations and pitfalls. Br J Pharmacol 160, 423–442 (2010).

32. H. C. Lu, K. Mackie, An Introduction to the Endogenous Cannabinoid System. Biol Psychiatry 79, 516–525 (2016).

33. D. P. Covey, Y. Mateo, D. Sulzer, J. F. Cheer, D. M. Lovinger, Endocannabinoid modulation of dopamine neurotransmission. Neuropharmacology 124, 52–61 (2017).

34. D. K. Nomura, B. E. Morrison, J. L. Blankman, J. Z. Long, S. G. Kinsey, M. C. Marcondes, A. M. Ward, Y. K. Hahn, A. H. Lichtman, B. Conti, B. F. Cravatt, Endocannabinoid hydrolysis generates brain prostaglandins that promote neuroinflammation. Science 334, 809–813 (2011).

35. E. A. Stahl, G. Breen, A. J. Forstner, A. McQuillin, S. Ripke, V. Trubetskoy, M. Mattheisen, Y. Wang, J. R. I. Coleman, H. A. Gaspar, C. A. de Leeuw, S. Steinberg, J. M. W. Pavlides, M. Trzaskowski, E. M. Byrne, T. H. Pers, P. A. Holmans, A. L. Richards, L. Abbott, E. Agerbo, H. Akil, D. Albani, N. Alliey-Rodriguez, T. D. Als, A. Anjorin, V. Antilla, S. Awasthi, J. A. Badner, M. Baekvad-Hansen, J. D. Barchas, N. Bass, M. Bauer, R. Belliveau, S. E. Bergen, C. B. Pedersen, E. Boen, M. P. Boks, J. Boocock, M. Budde, W. Bunney, M. Burmeister, J. Bybjerg-Grauholm, W. Byerley, M. Casas, F. Cerrato, P. Cervantes, K. Chambert, A. W. Charney, D. Chen, C. Churchhouse, T. K. Clarke, W. Coryell, D. W. Craig, C. Cruceanu, D. Curtis, P. M. Czerski, A. M. Dale, S. de Jong, F. Degenhardt, J. Del-Favero, J. R. DePaulo, S. Djurovic, A. L. Dobbyn, A. Dumont, T. Elvsashagen, V. Escott-Price, C. C. Fan, S. B. Fischer, M. Flickinger, T. M. Foroud, L. Forty, J. Frank, C. Fraser, N. B. Freimer, L. Frisen, K. Gade, D. Gage, J. Garnham, C. Giambartolomei, M. G. Pedersen, J. Goldstein, S. D. Gordon, K. Gordon-Smith, E. K. Green, M. J. Green, T. A. Greenwood, J. Grove, W. Guan, J. Guzman-Parra, M. L. Hamshere, M. Hautzinger, U. Heilbronner, S. Herms, M. Hipolito, P. Hoffmann, D. Holland, L. Huckins, S. Jamain, J. S. Johnson, A. Jureus, R. Kandaswamy, R. Karlsson, J. L. Kennedy, S. Kittel-Schneider, J. A. Knowles, M. Kogevinas, A. C. Koller, R. Kupka, C. Lavebratt, J. Lawrence, W. B. Lawson, M. Leber, P. H. Lee, S. E. Levy, J. Z. Li, C. Liu, S. Lucae, A. Maaser, D. J. MacIntyre, P. B. Mahon, W. Maier, L. Martinsson, S. McCarroll, P. McGuffin, M. G. McInnis, J. D. McKay, H. Medeiros, S. E. Medland, F. Meng, L. Milani, G. W. Montgomery, D. W. Morris, T. W. Muhleisen, N. Mullins, H. Nguyen, C. M. Nievergelt, A. N. Adolfsson, E. A. Nwulia, C. O’Donovan, L. M. O. Loohuis, A. P. S. Ori, L. Oruc, U. Osby, R. H. Perlis, A. Perry, A. Pfennig, J. B. Potash, S. M. Purcell, E. J. Regeer, A. Reif, C. S. Reinbold, J. P. Rice, F. Rivas, M. Rivera, P. Roussos, D. M. Ruderfer, E. Ryu, C. Sanchez-Mora, A. F. Schatzberg, W. A. Scheftner, N. J. Schork, C. Shannon Weickert, T. Shehktman, P. D. Shilling, E. Sigurdsson, C. Slaney, O. B. Smeland, J. L. Sobell, C. Soholm Hansen, A. T. Spijker, D. St Clair, M. Steffens, J. S. Strauss, F. Streit, J. Strohmaier, S. Szelinger, R. C. Thompson, T. E. Thorgeirsson, J. Treutlein, H. Vedder, W. Wang, S. J. Watson, T. W. Weickert, S. H. Witt, S. Xi, W. Xu, A. H. Young, P. Zandi, P. Zhang, S. Zollner, Q. C. e, B. Consortium, R. Adolfsson, I. Agartz, M. Alda, L. Backlund, B. T. Baune, F. Bellivier, W. H. Berrettini, J. M. Biernacka, D. H. R. Blackwood, M. Boehnke, A. D. Borglum, A. Corvin, N. Craddock, M. J. Daly, U. Dannlowski, T. Esko, B. Etain, M. Frye, J. M. Fullerton, E. S. Gershon, M. Gill, F. Goes, M. Grigoroiu-Serbanescu, J. Hauser, D. M. Hougaard, C. M. Hultman, I. Jones, L. A. Jones, R. S. Kahn, G. Kirov, M. Landen, M. Leboyer, C. M. Lewis, Q. S. Li, J. Lissowska, N. G. Martin, F. Mayoral, S. L. McElroy, A. M. McIntosh, F. J. McMahon, I. Melle, A. Metspalu, P. B. Mitchell, G. Morken, O. Mors, P. B. Mortensen, B. Muller-Myhsok, R. M. Myers, B. M. Neale, V. Nimgaonkar, M. Nordentoft, M. M. Nothen, M. C. O’Donovan, K. J. Oedegaard, M. J. Owen, S. A. Paciga, C. Pato, M. T. Pato, D. Posthuma, J. A. Ramos-Quiroga, M. Ribases, M. Rietschel, G. A. Rouleau, M. Schalling, P. R. Schofield, T. G. Schulze, A. Serretti, J. W. Smoller, H. Stefansson, K. Stefansson, E. Stordal, P. F. Sullivan, G. Turecki, A. E. Vaaler, E. Vieta, J. B. Vincent, T. Werge, J. I. Nurnberger, N. R. Wray, A. Di Florio, H. J. Edenberg, S. Cichon, R. A. Ophoff, L. J. Scott, O. A. Andreassen, J. Kelsoe, P. Sklar, C. Bipolar Disorder Working Group of the Psychiatric Genomics, Genome-wide association study identifies 30 loci associated with bipolar disorder. Nat Genet 51, 793–803 (2019).

36. H. K. Kim, V. F. Goncalves, M. I. Husain, D. J. Muller, B. H. Mulsant, G. Zai, S. Kloiber, Cross-disorder GWAS meta-analysis of endocannabinoid DNA variations in major depressive disorder, bipolar disorder, attention deficit hyperactivity disorder, autism spectrum disorder, and schizophrenia. Psychiatry Res 330, 115563 (2023).

37. S. Yoon, K. Myczek, P. Penzes, cAMP Signaling-Mediated Phosphorylation of Diacylglycerol Lipase alpha Regulates Interaction With Ankyrin-G and Dendritic Spine Morphology. Biol Psychiatry 90, 263–274 (2021).

38. S. Lev-Ran, B. Le Foll, K. McKenzie, T. P. George, J. Rehm, Bipolar disorder and co-occurring cannabis use disorders: characteristics, co-morbidities and clinical correlates. Psychiatry Res 209, 459–465 (2013).

39. T. V. Lagerberg, K. Sundet, S. R. Aminoff, A. O. Berg, P. A. Ringen, O. A. Andreassen, I. Melle, Excessive cannabis use is associated with earlier age at onset in bipolar disorder. Eur Arch Psychiatry Clin Neurosci 261, 397–405 (2011).

40. G. Morris, L. Sominsky, K. R. Walder, M. Berk, W. Marx, A. F. Carvalho, C. C. Bortolasci, M. Maes, B. K. Puri, Inflammation and Nitro-oxidative Stress as Drivers of Endocannabinoid System Aberrations in Mood Disorders and Schizophrenia. Mol Neurobiol 59, 3485–3503 (2022).

41. I. Ochandiano, P. Powlowski, H. Andreu, L. Olivier, G. Cabeza, A. Gimenez-Palomo, M. Guitart-Mampel, G. Garrabou, A. Escelsior, M. Bioque, M. Valenti, M. Berk, A. C. Andreazza, E. Vieta, R. A. Ross, I. Pacchiarotti, Plasma endocannabinoid levels in bipolar disorder: Differences between manic and euthymic states and the impact of cannabis use. J Affect Disord 415, 122483 (2026).

42. T. Ashizawa, T. Saito, T. Okochi, K. Ninomiya, K. Ito, R. Aoki, M. Ikeda, N. Iwata, Association of plasma arachidonic acid levels with a bipolar disorder and the effects of a FADS gene variant. Transl Psychiatry 14, 435 (2024).

43. H. W. Kim, S. I. Rapoport, J. S. Rao, Altered arachidonic acid cascade enzymes in postmortem brain from bipolar disorder patients. Mol Psychiatry 16, 419–428 (2011).

44. A. W. J. Morris, R. L. Mueller, C. Sempio, J. Klawitter, A. D. Bryan, L. C. Bidwell, K. E. Hutchison, Age differences in endocannabinoid tone are ameliorated after recent cannabis use. Sci Rep 16, 3483 (2026).

45. K. Amir Hamzah, L. M. Toms, N. Kucharski, J. Orr, N. P. Turner, P. Hobson, D. S. Nichols, L. J. Ney, Sex-dimorphism in human serum endocannabinoid and n-acyl ethanolamine concentrations across the lifespan. Sci Rep 13, 23059 (2023).

46. N. Mattelaer, B. Van der Schueren, L. Van Oudenhove, N. Weltens, R. Vangoitsenhoven, The circulating and central endocannabinoid system in obesity and weight loss. Int J Obes (Lond) 48, 1363–1382 (2024).

47. A. Bara, J. N. Ferland, G. Rompala, H. Szutorisz, Y. L. Hurd, Cannabis and synaptic reprogramming of the developing brain. Nat Rev Neurosci 22, 423–438 (2021).

48. D. El Soufi El Sabbagh, A. Kolinski Machado, L. Pappis, E. Leigh Beroncal, D. Ji, G. Nader, P. Ravi Chander, J. Choi, A. Duong, H. Jeong, B. Panizzutti, C. C. Bortolasci, A. Szatmari, P. Carlen, M. Hahn, L. Attisano, M. Berk, K. Walder, A. C. Andreazza, iPSC-derived cerebral organoids reveal mitochondrial, inflammatory and neuronal vulnerabilities in bipolar disorder. Transl Psychiatry 15, 315 (2025).

49. S. Kriks, J. W. Shim, J. Piao, Y. M. Ganat, D. R. Wakeman, Z. Xie, L. Carrillo-Reid, G. Auyeung, C. Antonacci, A. Buch, L. Yang, M. F. Beal, D. J. Surmeier, J. H. Kordower, V. Tabar, L. Studer, Dopamine neurons derived from human ES cells efficiently engraft in animal models of Parkinson’s disease. Nature 480, 547–551 (2011).

50. D. Ogasawara, H. Deng, A. Viader, M. P. Baggelaar, A. Breman, H. den Dulk, A. M. van den Nieuwendijk, M. Soethoudt, T. van der Wel, J. Zhou, H. S. Overkleeft, M. Sanchez-Alavez, S. Mori, W. Nguyen, B. Conti, X. Liu, Y. Chen, Q. S. Liu, B. F. Cravatt, M. van der Stelt, Rapid and profound rewiring of brain lipid signaling networks by acute diacylglycerol lipase inhibition. Proc Natl Acad Sci U S A 113, 26–33 (2016).

51. E. Gorica, V. Calderone, Arachidonic Acid Derivatives and Neuroinflammation. CNS Neurol Disord Drug Targets 21, 118–129 (2022).

52. C. J. Hillard, Circulating Endocannabinoids: From Whence Do They Come and Where are They Going? Neuropsychopharmacology 43, 155–172 (2018).

53. D. H. Root, H. L. Wang, B. Liu, D. J. Barker, L. Mod, P. Szocsics, A. C. Silva, Z. Magloczky, M. Morales, Glutamate neurons are intermixed with midbrain dopamine neurons in nonhuman primates and humans. Sci Rep 6, 30615 (2016).

54. S. Lammel, B. K. Lim, R. C. Malenka, Reward and aversion in a heterogeneous midbrain dopamine system. Neuropharmacology 76 **Pt B**, 351–359 (2014).

55. R. A. Wise, M. A. Robble, Dopamine and Addiction. Annu Rev Psychol 71, 79–106 (2020).

56. L. H. Berghorst, P. Kumar, D. N. Greve, T. Deckersbach, D. Ongur, S. J. Dutra, D. A. Pizzagalli, Stress and reward processing in bipolar disorder: a functional magnetic resonance imaging study. Bipolar Disord 18, 602–611 (2016).

57. B. E. Alger, J. Kim, Supply and demand for endocannabinoids. Trends Neurosci 34, 304–315 (2011).

58. N. Stella, P. Schweitzer, D. Piomelli, A second endogenous cannabinoid that modulates long-term potentiation. Nature 388, 773–778 (1997).

59. B. C. Shonesy, D. G. Winder, S. Patel, R. J. Colbran, The initiation of synaptic 2-AG mobilization requires both an increased supply of diacylglycerol precursor and increased postsynaptic calcium. Neuropharmacology 91, 57–62 (2015).

60. Z. Liu, N. Yang, J. Dong, W. Tian, L. Chang, J. Ma, J. Guo, J. Tan, A. Dong, K. He, J. Zhou, R. Cinar, J. Wu, A. G. Salinas, L. Sun, M. Kumar, B. T. Sullivan, B. B. Oldham, V. Pitz, M. B. Makarious, J. Ding, J. Kung, C. Xie, S. L. Hawes, L. Wang, T. Wang, P. Chan, Z. Zhang, W. Le, S. Chen, D. M. Lovinger, C. Blauwendraat, A. B. Singleton, G. Cui, Y. Li, H. Cai, B. Tang, Deficiency in endocannabinoid synthase DAGLB contributes to early onset Parkinsonism and murine nigral dopaminergic neuron dysfunction. Nat Commun 13, 3490 (2022).

61. G. Tushev, C. Glock, M. Heumuller, A. Biever, M. Jovanovic, E. M. Schuman, Alternative 3’ UTRs Modify the Localization, Regulatory Potential, Stability, and Plasticity of mRNAs in Neuronal Compartments. Neuron 98, 495–511 e496 (2018).

62. J. Hirvonen, R. S. Goodwin, C. T. Li, G. E. Terry, S. S. Zoghbi, C. Morse, V. W. Pike, N. D. Volkow, M. A. Huestis, R. B. Innis, Reversible and regionally selective downregulation of brain cannabinoid CB1 receptors in chronic daily cannabis smokers. Mol Psychiatry 17, 642–649 (2012).

63. J. E. Schlosburg, J. L. Blankman, J. Z. Long, D. K. Nomura, B. Pan, S. G. Kinsey, P. T. Nguyen, D. Ramesh, L. Booker, J. J. Burston, E. A. Thomas, D. E. Selley, L. J. Sim-Selley, Q. S. Liu, A. H. Lichtman, B. F. Cravatt, Chronic monoacylglycerol lipase blockade causes functional antagonism of the endocannabinoid system. Nat Neurosci 13, 1113–1119 (2010).

64. B. Wang, L. Wu, J. Chen, L. Dong, C. Chen, Z. Wen, J. Hu, I. Fleming, D. W. Wang, Metabolism pathways of arachidonic acids: mechanisms and potential therapeutic targets. Signal Transduct Target Ther 6, 94 (2021).

65. D. E. Lopez, S. J. Ballaz, The Role of Brain Cyclooxygenase-2 (Cox-2) Beyond Neuroinflammation: Neuronal Homeostasis in Memory and Anxiety. Mol Neurobiol 57, 5167–5176 (2020).

66. L. Wang, G. Luo, L. F. Zhang, H. X. Geng, Neuroprotective effects of epoxyeicosatrienoic acids. Prostaglandins Other Lipid Mediat 138, 9–14 (2018).

67. S. Toma, B. J. MacIntosh, W. Swardfager, B. I. Goldstein, Cerebral blood flow in bipolar disorder: A systematic review. J Affect Disord 241, 505–513 (2018).

68. S. I. Rapoport, Lithium and the other mood stabilizers effective in bipolar disorder target the rat brain arachidonic acid cascade. ACS Chem Neurosci 5, 459–467 (2014).

69. S. I. Rapoport, J. R. Hibbeln, Therapeutic Targeting of Brain Arachidonic Acid Cascade in Bipolar Disorder by Low Dose Aspirin and Celecoxib. Prostaglandins Leukot Essent Fatty Acids 159, 102118 (2020).

70. D. Jimenez-Blasco, A. Busquets-Garcia, E. Hebert-Chatelain, R. Serrat, C. Vicente-Gutierrez, C. Ioannidou, P. Gomez-Sotres, I. Lopez-Fabuel, M. Resch-Beusher, E. Resel, D. Arnouil, D. Saraswat, M. Varilh, A. Cannich, F. Julio-Kalajzic, I. Bonilla-Del Rio, A. Almeida, N. Puente, S. Achicallende, M. L. Lopez-Rodriguez, C. Jolle, N. Deglon, L. Pellerin, C. Josephine, G. Bonvento, A. Panatier, B. Lutz, P. V. Piazza, M. Guzman, L. Bellocchio, A. K. Bouzier-Sore, P. Grandes, J. P. Bolanos, G. Marsicano, Glucose metabolism links astroglial mitochondria to cannabinoid effects. Nature 583, 603–608 (2020).

71. A. M. Erdozain, R. Diez-Alarcia, J. J. Meana, L. F. Callado, The inverse agonist effect of rimonabant on G protein activation is not mediated by the cannabinoid CB1 receptor: evidence from postmortem human brain. Biochem Pharmacol 83, 260–268 (2012).

72. A. R. Alvheim, M. K. Malde, D. Osei-Hyiaman, Y. H. Lin, R. J. Pawlosky, L. Madsen, K. Kristiansen, L. Froyland, J. R. Hibbeln, Dietary linoleic acid elevates endogenous 2-AG and anandamide and induces obesity. Obesity (Silver Spring) 20, 1984–1994 (2012).

73. S. J. Evans, R. N. Ringrose, G. J. Harrington, P. Mancuso, C. F. Burant, M. G. McInnis, Dietary intake and plasma metabolomic analysis of polyunsaturated fatty acids in bipolar subjects reveal dysregulation of linoleic acid metabolism. J Psychiatr Res 57, 58–64 (2014).

74. V. Oliva, G. Fico, M. De Prisco, X. Gonda, A. R. Rosa, E. Vieta, Bipolar disorders: an update on critical aspects. Lancet Reg Health Eur 48, 101135 (2025).

75. A. Viader, J. L. Blankman, P. Zhong, X. Liu, J. E. Schlosburg, C. M. Joslyn, Q. S. Liu, A. J. Tomarchio, A. H. Lichtman, D. E. Selley, L. J. Sim-Selley, B. F. Cravatt, Metabolic Interplay between Astrocytes and Neurons Regulates Endocannabinoid Action. Cell Rep 12, 798–808 (2015).

76. J. I. Kim, K. Imaizumi, O. Jurjut, K. W. Kelley, D. Wang, M. V. Thete, Z. Hudacova, N. D. Amin, R. J. Levy, G. Scherrer, S. P. Pasca, Human assembloid model of the ascending neural sensory pathway. Nature 642, 143–153 (2025).

77. G. Bedse, M. N. Hill, S. Patel, 2-Arachidonoylglycerol Modulation of Anxiety and Stress Adaptation: From Grass Roots to Novel Therapeutics. Biol Psychiatry 88, 520–530 (2020).

78. P. Powlowski, C. A. Mielnik, M. L. Phillips, A. C. Andreazza, R. A. Ross, Reducing 2-AG levels: A therapeutic hypothesis for selected psychiatric conditions. Molecular Psychiatry Accepted.

79. C. A. de Leeuw, J. M. Mooij, T. Heskes, D. Posthuma, MAGMA: generalized gene-set analysis of GWAS data. PLoS Comput Biol 11, e1004219 (2015).

80. J. Kaufman, B. Birmaher, D. Brent, U. Rao, C. Flynn, P. Moreci, D. Williamson, N. Ryan, Schedule for Affective Disorders and Schizophrenia for School-Age Children-Present and Lifetime Version (K-SADS-PL): initial reliability and validity data. J Am Acad Child Adolesc Psychiatry 36, 980–988 (1997).

81. B. Birmaher, D. Axelson, M. Strober, M. K. Gill, S. Valeri, L. Chiappetta, N. Ryan, H. Leonard, J. Hunt, S. Iyengar, M. Keller, Clinical course of children and adolescents with bipolar spectrum disorders. Arch Gen Psychiatry 63, 175–183 (2006).

82. A. C. Petersen, L. Crockett, M. Richards, A. Boxer, A self-report measure of pubertal status: Reliability, validity, and initial norms. J Youth Adolesc 17, 117–133 (1988).

83. D. Axelson, B. J. Birmaher, D. Brent, S. Wassick, C. Hoover, J. Bridge, N. Ryan, A preliminary study of the Kiddie Schedule for Affective Disorders and Schizophrenia for School-Age Children mania rating scale for children and adolescents. J Child Adolesc Psychopharmacol 13, 463–470 (2003).

84. W. J. Chambers, J. Puig-Antich, M. Hirsch, P. Paez, P. J. Ambrosini, M. A. Tabrizi, M. Davies, The assessment of affective disorders in children and adolescents by semistructured interview. Test-retest reliability of the schedule for affective disorders and schizophrenia for school-age children, present episode version. Arch Gen Psychiatry 42, 696–702 (1985).

85. E. Courtois, M. Schmid, O. Wajsbrot, C. Barau, P. Le Corvoisier, B. Aouizerate, F. Bellivier, R. Belzeaux, C. Dubertret, J. P. Kahn, M. Leboyer, E. Olie, C. Passerieux, M. Polosan, B. Etain, S. Jamain, D. and the FondaMental Advanced Centers of Expertise in Bipolar, Contribution of common and rare damaging variants in familial forms of bipolar disorder and phenotypic outcome. Transl Psychiatry 10, 124 (2020).

86. (R Core Team: R Foundation for Statistical Computing, Vienna, Austria., 2023).

87. A. Duong, A. Evstratova, A. Sivitilli, J. J. Hernandez, J. Gosio, A. Wahedi, N. Sondheimer, J. L. Wrana, J. M. Beaulieu, L. Attisano, A. C. Andreazza, Characterization of mitochondrial health from human peripheral blood mononuclear cells to cerebral organoids derived from induced pluripotent stem cells. Sci Rep 11, 4523 (2021).

88. S. Fedele, G. Collo, K. Behr, J. Bischofberger, S. Muller, T. Kunath, K. Christensen, A. L. Gundner, M. Graf, R. Jagasia, V. Taylor, Expansion of human midbrain floor plate progenitors from induced pluripotent stem cells increases dopaminergic neuron differentiation potential. Sci Rep 7, 6036 (2017).

89. M. Pozo-Morales, S. P. Singh, Computational Analysis of Calcium Flux Data Using R. Methods Mol Biol 2861, 275–283 (2025).

90. L. Lin, H. Yang, P. J. Jones, Quantitative analysis of multiple fatty acid ethanolamides using ultra-performance liquid chromatography-tandem mass spectrometry. Prostaglandins Leukot Essent Fatty Acids 87, 189–195 (2012).

