## Supplementary Files Merged for "Convergent evidence implicates 2-arachidonoylglycerol (2-AG) dysregulation in bipolar disorder"

Pavel Powlowski *et al.*

*Ana Cristina Andreazza. Email: ana.andreazza@utoronto.ca
Ruth Alexandra Ross. Email: ruth.ross@utoronto.ca

**This PDF file includes:**

Supplementary Text (FACE-BD Collaborators, calcium analysis code)
Figs. S1 to S7
Tables S1 to S11

**Other Supplementary Materials for this manuscript include the following:**

Data S1

### Supplementary Text

#### FondaMental Advanced Center of Expertise (FACE-BD) collaborators:

FACE-BD Clinical Coordinating Center (Fondation FondaMental)—B. Etain, E. Olié, M. Leboyer, E. Haffen, and P. M. Llorca. FACE-BD Data Coordinating Center (Fondation FondaMental)—V. Barteau, S. Bensalem, O. Godin, H. Laouamri, and K. Souryis. FACE-BD Clinical Sites and Principal Collaborators in France, AP-HP, DHU PePSY, Pôle de Psychiatrie et d'Addictologie des Hôpitaux Universitaires H Mondor, Créteil—S. Hotier, A. Pelletier, L. Wuillaume, and E. Bourdin. AP-HP, GH Saint-Louis–Lariboisière–Fernand Widal, Pôle Neurosciences, Paris—F. Bellivier, B. Etain, V. Hennion, E. Marlinge, P. Lebard. Hôpital C. Perrens, Centre Expert Trouble Bipolaire, Service de Psychiatrie Adulte, Pôle 3-4-7, Bordeaux—B. Aouizerate, A. Desage, S. Gard, A. Jutant, K. Mbailara, I. Minois, and L. Zanouy. Département d'Urgence et Post Urgence Psychiatrique, CHRU Montpellier, Montpellier—C. Abettan, L. Bardin, A. Cazals, P. Courtet, B. Deffinis, D. Ducasse, M. Gachet, A. Henrion, E. Martinerie, F. Molière, B. Noisette, E. Olié, and G. Tarquini. Pôle de Psychiatrie, addictologie et pédopsychiatrie, Hôpital Sainte Marguerite, Marseille—M. Cermolacce, N. Correard, J. L. Consoloni, F. Groppi, L. Lescalier, J. Montant, M. Rebattu, and N. Viglianese. Service de Psychiatrie et Psychologie Clinique, CHU de Nancy, Hôpitaux de Brabois, Vandoeuvre Les Nancy—R. Cohen, G. Gross, R. Schwan, T. Schwitzer, and O. Wajsbrot-Elgrabli. Service Universitaire de Psychiatrie, CHU de Grenoble et des Alpes, Grenoble—T. Bougerol, B. Fredembach, Q. Denoual, A. Bertrand, A. Pouchon, and M. Polosan. Centre Hospitalier de Versailles, Service Universitaire de Psychiatrie d'adultes, Le Chesnay—G. Bonny, L Brehon, L Durand, V Feuga, A. M. Galliot, N. Kayser, C. Passerieux, and P. Roux. Service de Psychiatrie, Centre Hospitalier Princesse Grace, Monaco—V. Aubin, I. Cussac, M. A Dupont, J. Loftus, and I. Medecin. AHPH, Departement de Psychiatrie, Hospital Louis Mourier, Colombes, France—C. Dubertret, N. Mazer, C. Portalier. C. Dubertret, Pauline Laurent. Service de Psychiatrie d'adultes B, Centre Expert Trouble Bipolaire, CHU de Clermont-Ferrand, Clermont-Ferrand, France—C. Beal, O. Blanc, T. Bonnet, D. Lacelle, P. M. Llorca, M. Mennetrier, L. Samalin, M. Vayssié

#### Code used in R to calculate inter-spike interval (ISI) and spike amplitude for calcium imaging:

```r
# --- PARAMETERS ---
sampling_rate <- 1  # Hz (samples per second)
threshold <- 0.005  # Threshold above baseline for spike detection
refractory_period <- 1  # Seconds

# --- INPUT ---
calcium_matrix <- ca.trace
```

```
# --- STEP 1: Function to Detect Spikes ---
detect_spikes <- function(calcium_trace, threshold, sampling_rate, refractory_period) {

  smoothed_trace <- stats::filter(calcium_trace, rep(1/5, 5), sides = 2)

  baseline <- quantile(smoothed_trace, 0.1, na.rm = TRUE)
  trace_above_baseline <- smoothed_trace - baseline

  # Detect spikes
  spike_indices <- which(trace_above_baseline > threshold)

  # Apply refractory period
  if (length(spike_indices) > 1) {
    spike_times <- spike_indices[1]

    for (i in 2:length(spike_indices)) {
      if ((spike_indices[i] - spike_times[length(spike_times)]) / sampling_rate > refractory_period) {
        spike_times <- c(spike_times, spike_indices[i])
      }
    }
  } else {
    spike_times <- spike_indices
  }

  # Calculate Inter-Spike Intervals (ISI) in seconds
  spike_times_sec <- spike_times / sampling_rate

  if (length(spike_times_sec) > 1) {
```

```
    isi <- diff(spike_times_sec)
  } else {
    isi <- NA
  }

  # Calculate peak amplitude for each spike
  spike_amplitudes <- sapply(spike_times, function(spike_idx) {

    window_size <- 20

    start_idx <- max(1, spike_idx - window_size)
    end_idx <- min(length(calcium_trace), spike_idx + window_size)

    spike_window <- calcium_trace[start_idx:end_idx]

    spike_amplitude <- max(spike_window, na.rm = TRUE) - baseline

    return(spike_amplitude)
  })

  return(list(
    isi = isi,
    spike_amplitudes = spike_amplitudes
  ))
}

# --- STEP 2: Apply Function to Each Cell ---
avg_spike_results <- apply(calcium_matrix, 2, function(col) {
```

```
detection_results <- detect_spikes(
  col,
  threshold,
  sampling_rate,
  refractory_period
)

isi <- detection_results$isi
spike_amplitudes <- detection_results$spike_amplitudes

# Calculate mean ISI
avg_isi <- if (length(isi) > 0 && !all(is.na(isi))) {
  mean(isi, na.rm = TRUE)
} else {
  NA
}

# Calculate mean spike amplitude
avg_amplitude <- if (length(spike_amplitudes) > 0) {
  mean(spike_amplitudes, na.rm = TRUE)
} else {
  NA
}

# Count whether cell had detected spikes
spike_count <- length(spike_amplitudes)

return(list(
  avg_isi = avg_isi,
```

```
    avg_amplitude = avg_amplitude,
    spike_count = spike_count
  ))
})

# --- STEP 3: Calculate Overall Means and Cell Count ---

# Number of cells with at least one detected spike
valid_cells <- sum(sapply(avg_spike_results, function(x) x$spike_count > 0))

# Mean ISI across cells
mean_isi <- mean(
  sapply(avg_spike_results, function(x) x$avg_isi),
  na.rm = TRUE
)

# Mean spike amplitude across cells
mean_amplitude <- mean(
  sapply(avg_spike_results, function(x) x$avg_amplitude),
  na.rm = TRUE
)

# --- STEP 4: Create Data Frame for Export ---

summary_df <- data.frame(
  Mean_Avg_ISI_Seconds = mean_isi,
  Mean_Avg_Spike_Amplitude = mean_amplitude,
  Number_of_Cells_Used = valid_cells
)
```

```
# --- STEP 5: Output Results ---

print("Mean of Average ISI (seconds):")
print(mean_isi)

print("Mean of Average Spike Amplitude:")
print(mean_amplitude)

print("Number of Cells Used:")
print(valid_cells)
```

**Fig. S1. DFFITS testing for influential points in endocannabinoid analysis from youth BD cohort.**

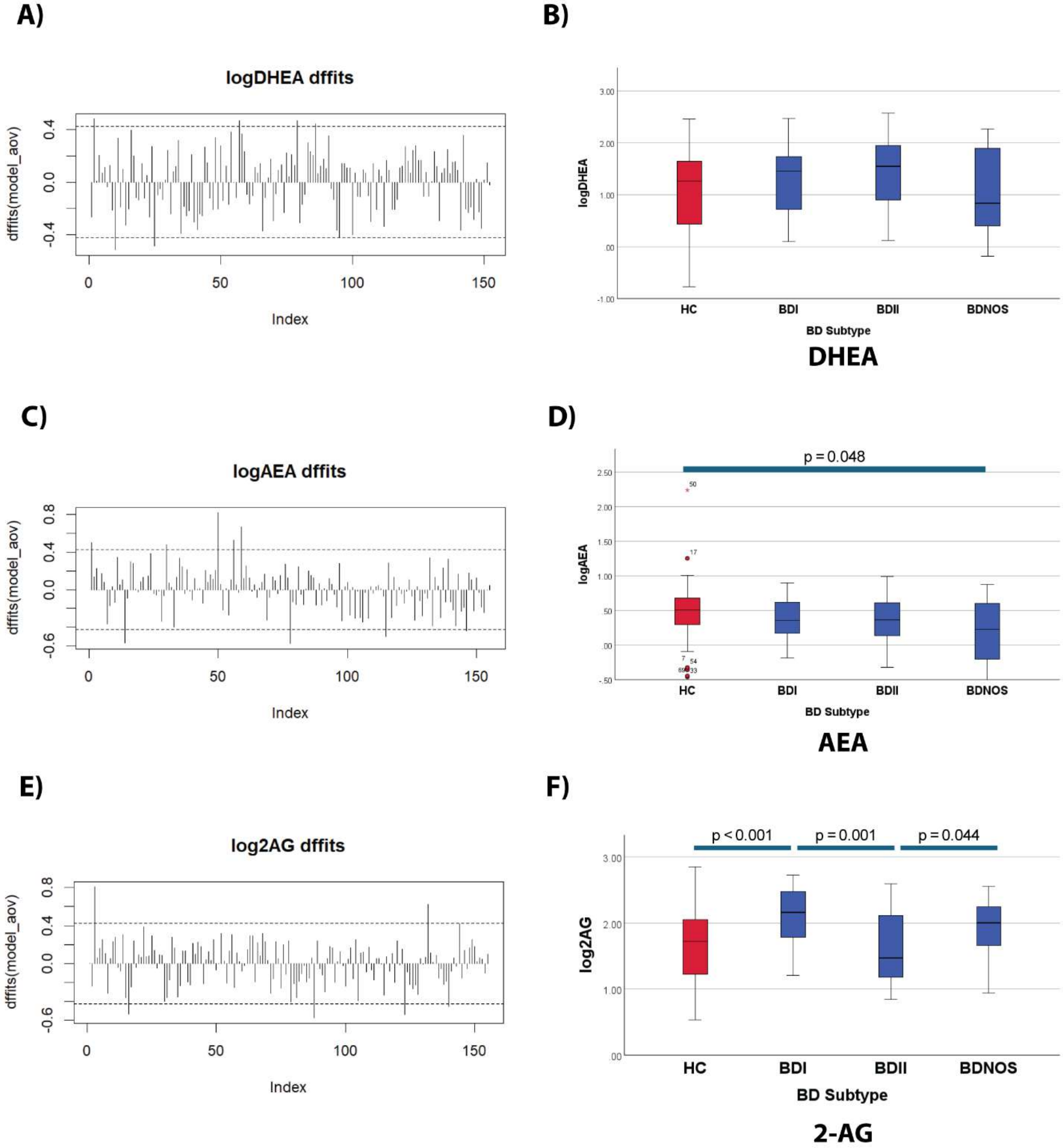

**Figure S1.**A) Results of difference in fits (DFFITS) for plasma DHEA levels after adjusting for age, sex, BMI and tanner stage. B) log-DHEA levels across HC and BD subtypes after removal of influential points as determined by DFFITS. C) Results of DFFITS for plasma AEA levels after adjusting for age, sex, BMI and tanner stage. D) log-AEA levels across HC and BD subtypes after removal of influential points as determined by DFFITS. E) Results of DFFITS for plasma 2-AG levels after adjusting for age, sex, BMI and tanner stage. F) log-2-AG levels across HC and BD subtypes after removal of influential points as determined by DFFITS. The threshold for influential points (indicated by the dotted line in A, C, E) in DFFITS was set as 2*sqrt(p/n), where p is the number of predictors, and n is the sample size. Points above or below the dashed line were considered influential, and removed for sensitivity analysis. Differences between groups were assessed by a Quade non-parametric ANCOVA (logDHEA, logAEA) or one-way ANCOVA(log2-AG), followed by Bonferroni corrected pairwise comparisons. Indicated p-values are Bonferroni corrected.

**Fig. S2. Endocannabinoid level comparison between youth with a diagnosis of BD and no self-reported cannabis use versus self-reported lifetime cannabis use.**

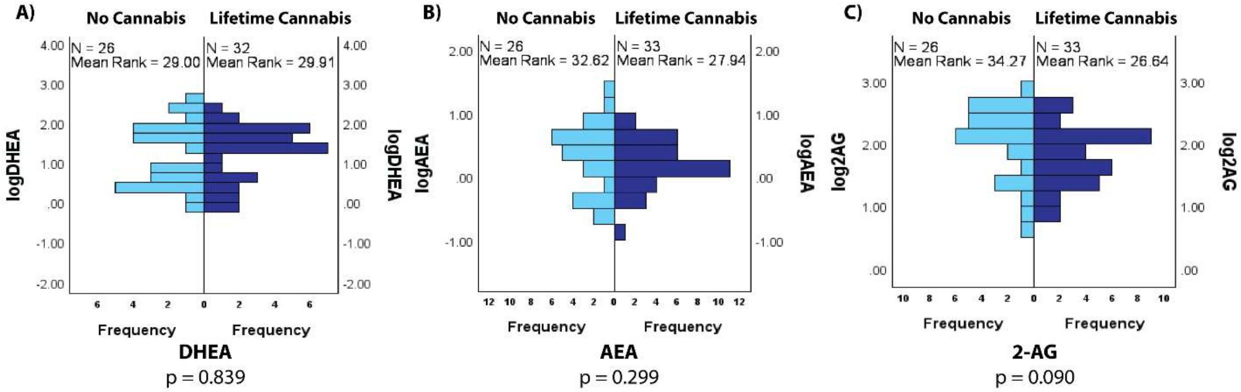

**Figure S2.** A) log-DHEA levels in youth with a diagnosis of BD and no lifetime cannabis use vs. lifetime cannabis use B) log-AEA levels in youth with a diagnosis of BD and no lifetime cannabis use vs. lifetime cannabis use C) log-2-AG levels in youth with a diagnosis of BD and no lifetime cannabis use vs. lifetime cannabis use. As plasma endocannabinoid levels were not normally distributed, a Mann-Whitney U test was used to evaluate differences between groups. Data is presented as a frequency histogram indicating the number of individuals with each range of plasma endocannabinoid levels.

**Fig. S3. Ancestry of patients in FACE-BD cohort.**

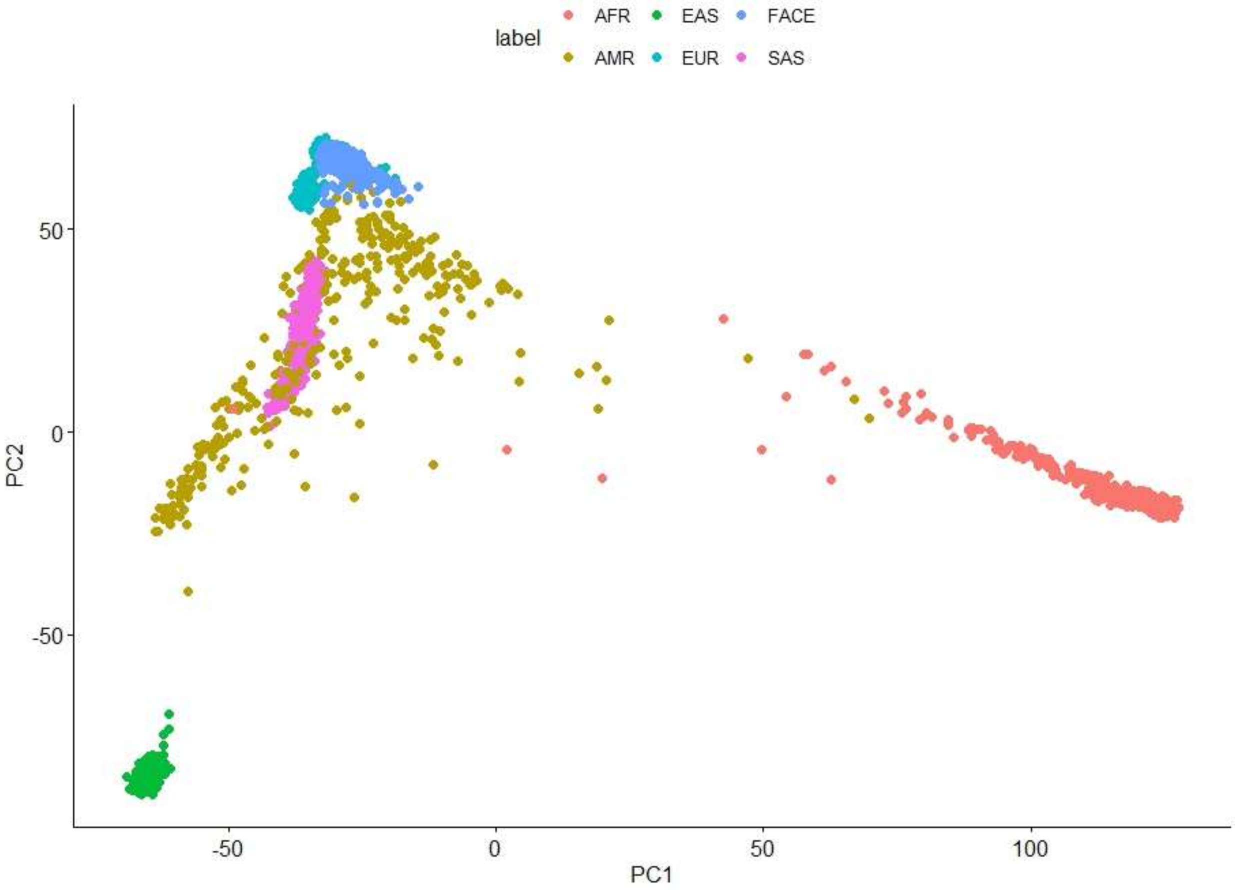

**Figure S3.** Principal components analysis projection estimating ancestry of individuals included in FACE-BD cohort.

**Fig. S4. Sample positive cell quantification for FOXA2 and NURR1.**

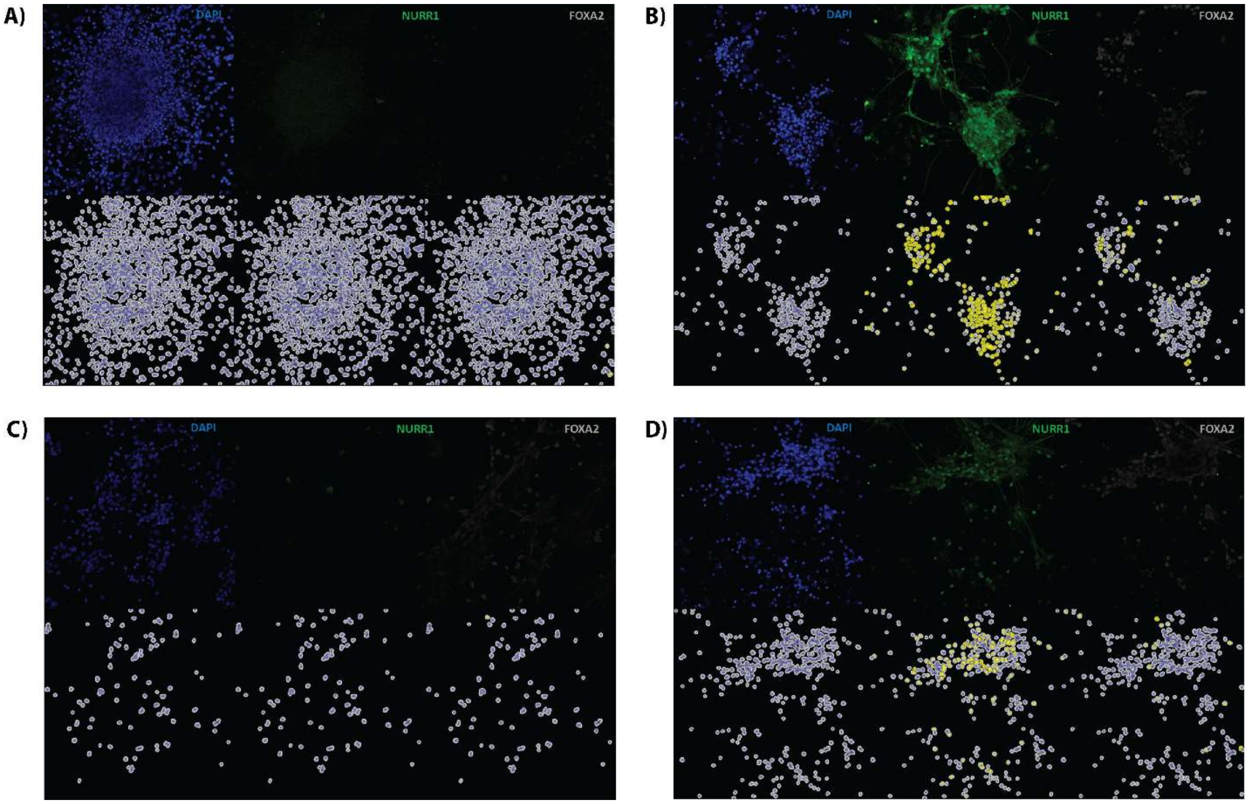

**Figure S4.** Examples of characterization of NURR1 and FOXA2 positive dopamine neurons at DIV30. Positive neurons were characterized using HALO software. FOXA2 and NURR1 staining was conducted in two batches, and FOXA2 background staining was higher in the second batch. Therefore, the threshold for a FOXA2 positive neuron was set differently between the two staining batches based on the secondary antibody-only negative control. NURR1 thresholds were kept the same between both staining batches. **A)** Negative control from first batch. **B)** Representative image of NURR1 and FOXA2 positive neurons from first batch. **C)** Negative control from second batch. **D)** Representative image of NURR1 and FOXA2 positive neurons from second batch. Each immunofluorescent panel is shown above quantification of that channel, with cells identified by DAPI stain. A yellow circle in the bottom panel indicates a positive stain for that channel/marker.

**Fig. S5. Sample positive cell quantification for TH, VGLUT2 and NEUN.**

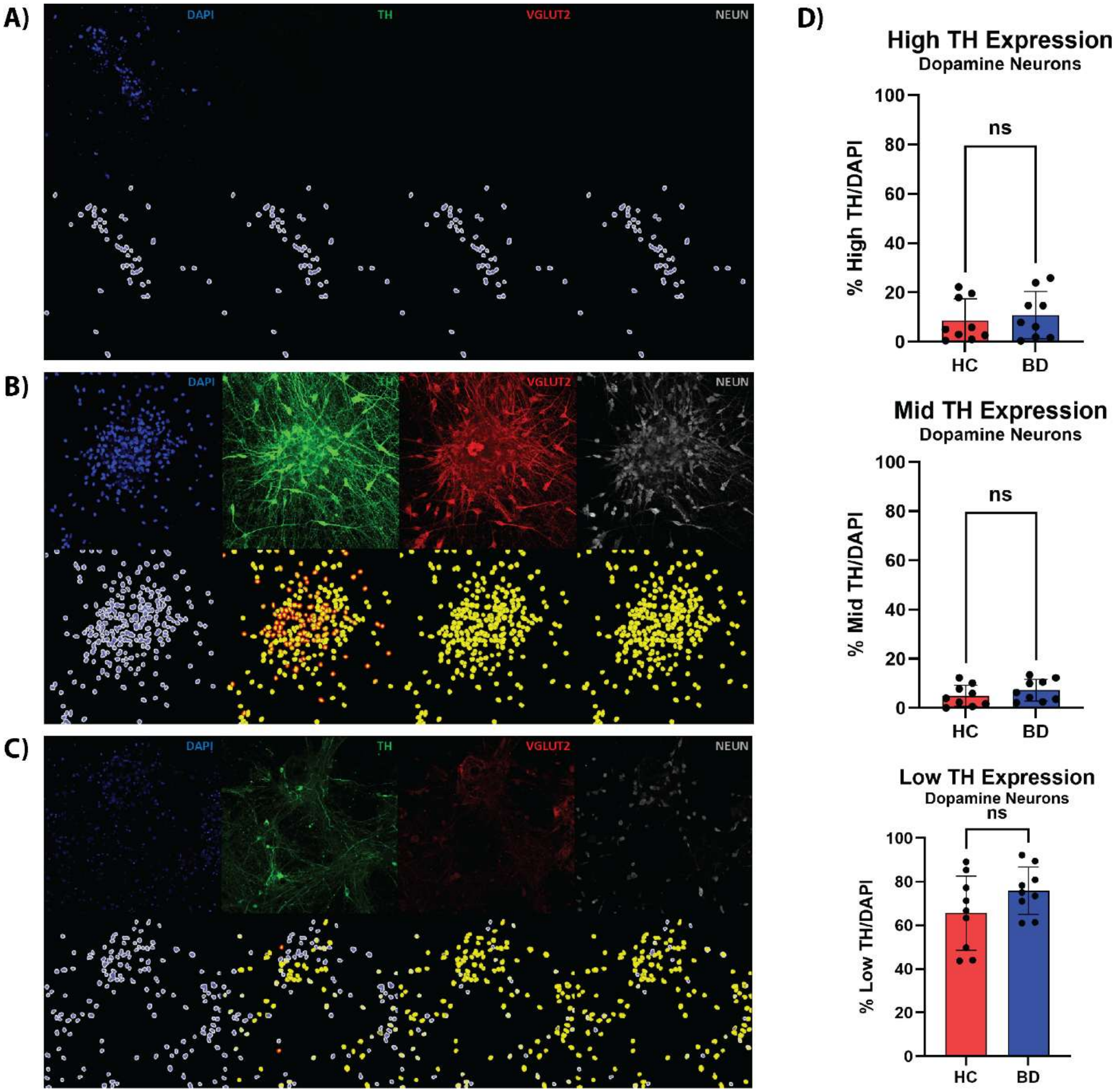

**Figure S5.** Examples of characterization of TH, VGLUT2 and NEUN positive dopamine neurons at DIV50. Positive neurons were characterized using HALO software. Staining was completed in one batch, and the thresholds were kept for all analyzed images. **A)** Negative control. **B)** Representative image of strong staining for TH and VGLUT2 positive neurons. **C)** Representative image of weaker staining for TH and VGLUT2. Each immunofluorescent panel is shown above quantification of that channel, with cells identified by DAPI stain. Multiple thresholds were set for TH positivity due to the range of fluorescent labeling. A yellow circle in the bottom panel indicates a positive stain for NEUN and VGLUT2. An orange circle indicates a cell with a medium amount of fluorescent signal (mid TH), and a red circle indicates a cell with a high amount of fluorescent signal (high TH). **D)** Quantification of number of cells with high, mid, and low amounts of fluorescent signal for TH. Data represents mean $\pm$ S.D. $n = 3$ images were taken per coverslip, with a total of $n = 3$ independent differentiations (biological replicates) per line.

**Fig. S6. Additional MEA metrics.**

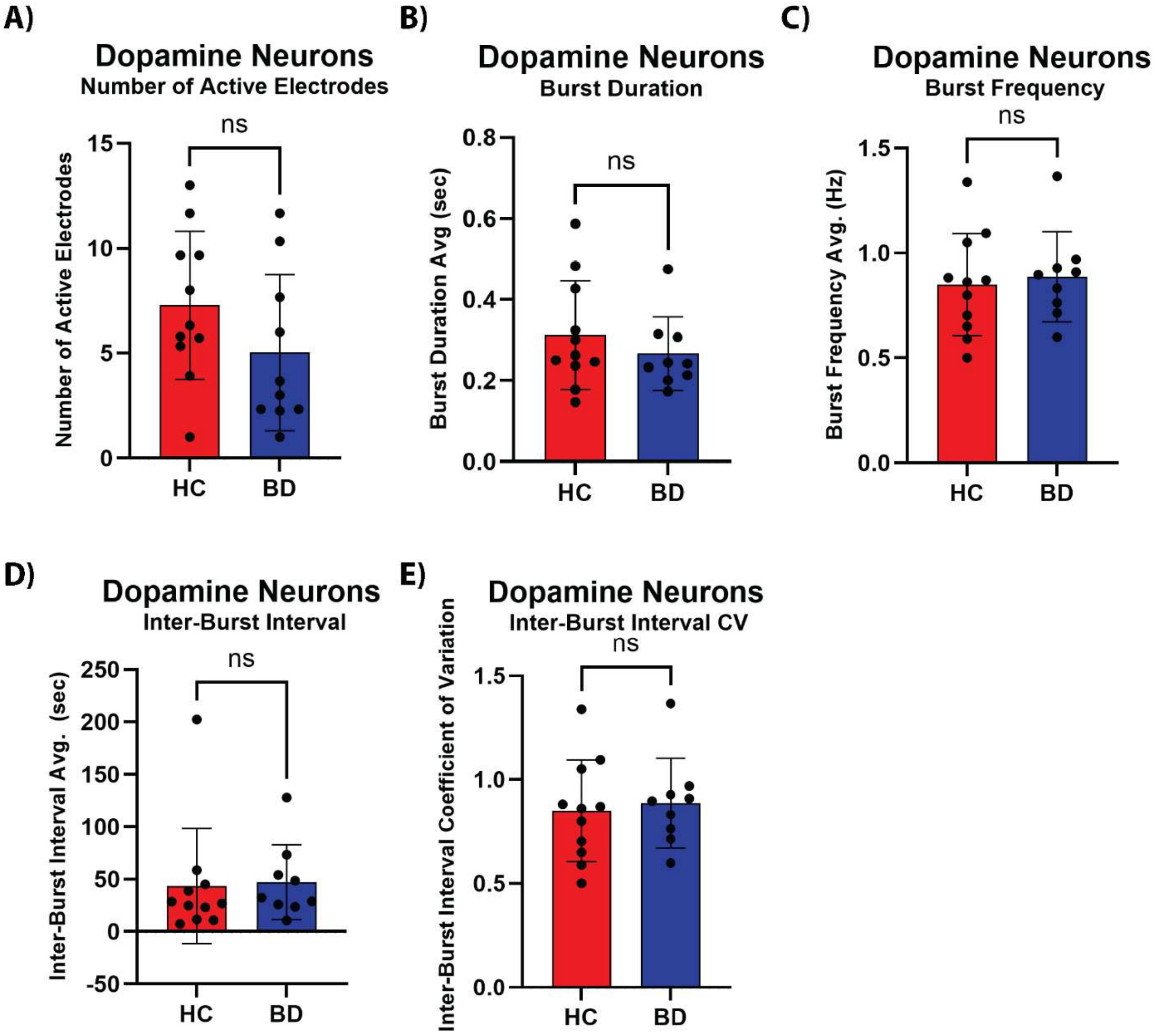

**Figure S6. A)** The average number of active electrodes per well across MEA recordings. **B)** The average burst duration (in seconds) in wells in which bursting was recorded. **C)** Average bursting frequency (Hz) in wells in which bursting was recorded. **D)** The average inter-burst interval (seconds) in wells in which bursting was recorded. **E)** The average inter-burst interval coefficient of variation in wells in which bursting was recorded. Data represents mean $\pm$ S.D. Data was recorded from neurons between DIV42-55. Points represent the average of 3-9 technical replicates (wells) per line, with n = 3-4 independent differentiations (biological replicates) per line.

**Fig. S7. Principial component analysis (PCA) to identify outliers in lipidomic experiments.**

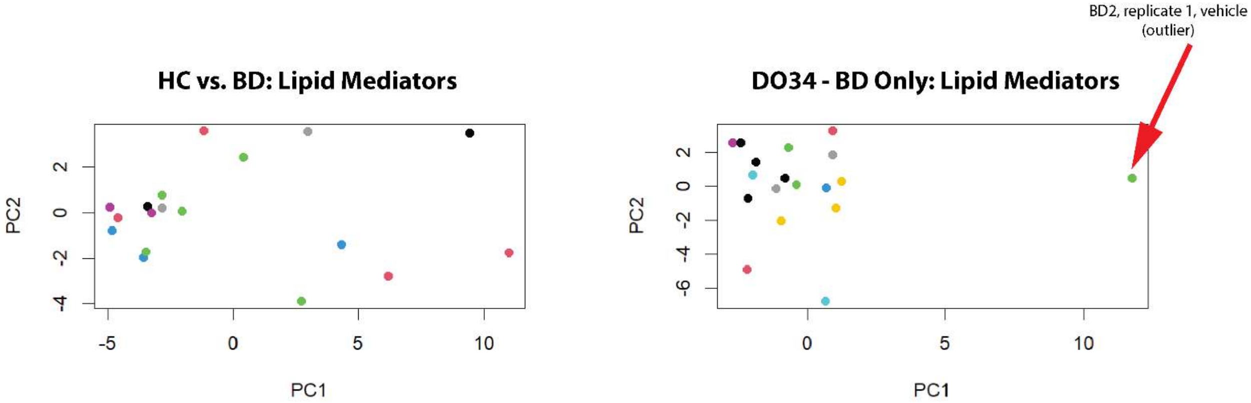

**Figure S7**. A principal component analysis was conducted including all detected lipids in dopamine neurons. HC vs. BD PCA includes results from untreated comparison of HC and BD derived dopamine neurons. DO34 – BD only PCA includes results from DMSO (vehicle) and DO34 treated BD dopamine neurons. One outlier was identified according to PC1; BD2, replicate 1. BD2 DMSO and DO34 treated neurons were removed for t-test comparison of arachidonic acid levels.

**Table S1.** Sensitivity analysis: parametric ANCOVA for youth-BD plasma endocannabinoids.

| | | **log(DHEA)** | | | | | |
|---|---|---|---|---|---|---|---|
| ***Covariates*** | **Df (factor,error)** | **F value** | **p value** | **Post-hoc** | **Shapiro-Wilk (res)** | **Levene's Test (F, df1, df2, sig)** | **Breusch-Pagan (Chi-squared, df, sig)** |
| **Age** | 3, 147 | 0.819 | 0.485 | - | **< 0.001** | 2.165, 3, 148, p = 0.095 | 2.074, 1, p = 0.150 |
| **Sex** | 3, 147 | 0.782 | 0.506 | - | **< 0.001** | 2.149, 3, 148, p = 0.097 | 1.753, 1, p = 0.186 |
| **Tanner Stage** | 3, 145 | 0.743 | 0.528 | - | **< 0.001** | 2.281, 3, 146, p = 0.082 | 1.963, 1, p = 0.161 |
| **BMI** | 3, 147 | 0.44 | 0.725 | - | **< 0.001** | 1.802, 3, 148, p = 0.149 | 5.826, 1, p = **0.016** |
| **Age + Sex** | 3, 146 | 0.797 | 0.498 | - | **< 0.001** | 2.125, 3, 148, p = 0.100 | 2.046, 1, p = 0.153 |
| **Age + Tanner** | 3, 144 | 0.767 | 0.514 | - | **< 0.001** | 2.251, 3, 146, p = 0.085 | 2.425,1, p = 0.119 |
| **Age + BMI** | 3, 146 | 0.494 | 0.687 | - | **< 0.001** | 1.760, 3, 148, p = 0.157 | 7.084, 1, p = **0.008** |
| **Age + Sex + Tanner** | 3, 143 | 0.761 | 0.518 | - | **< 0.001** | 2.213, 3, 146, p = 0.089 | 2.046, 1, p = 0.153 |
| **Age + Sex + BMI** | 3, 145 | 0.484 | 0.694 | - | **< 0.001** | 1.730, 3, 148, p = 0.163 | 6.790, 1, p = **0.009** |
| **Age + Sex + Tanner + BMI** | 3, 142 | 0.409 | 0.747 | - | **0.001** | 1.773, 3, 146, p = 0.155 | 4.918, 1, p = **0.027** |
| | | **log(AEA)** | | | | | |
| ***Covariates*** | **Df (factor,error)** | **F value** | **p value** | **Post-hoc** | **Shapiro-Wilk (res)** | **Levene's Test (F, df1, df2, sig)** | **Breusch-Pagan (Chi-squared, df, sig)** |
| **Age** | 3, 150 | 2.919 | **0.036** | HC vs. OSBRD (p = 0.022) | **0.009** | 0.779, 3, 151, p = 0.507 | 1.344, 1, p = 0.246 |
| **Sex** | 3, 150 | 2.811 | **0.041** | HC vs. OSBRD (p = 0.026) | **0.031** | 0.665, 3, 151, p = 0.581 | 0.096,1, p = 0.756 |
| **Tanner Stage** | 3, 148 | 2.528 | 0.06 | HC vs. OSBRD (p = 0.040) | **0.022** | 0.642, 3, 149, p = 0.589 | 0.349, 1, p = 0.549 |
| **BMI** | 3, 150 | 2.759 | **0.044** | HC vs. OSBRD (p = 0.028) | **0.024** | 0.643, 3, 151, p = 0.588 | 0.235, 1, p = 0.628 |
| **Age + Sex** | 3, 149 | 3.012 | **0.032** | HC vs. OSBRD (p = 0.019) | **0.011** | 0.765, 3, 151, p = 0.516 | 1.081, 1, p = 0.299 |
| **Age + Tanner** | 3, 147 | 2.785 | **0.043** | HC vs. OSBRD (p = 0.027) | **0.009** | 0.736, 3, 149, p = 0.532 | 1.194, 1, p = 0.275 |
| **Age + BMI** | 3, 149 | 2.957 | **0.034** | HC vs. OSBRD (p = 0.020) | **0.009** | 0.745, 3, 151, p = 0.527 | 1.470, 1, p = 0.225 |
| **Age + Sex + Tanner** | 3, 146 | 2.766 | **0.044** | HC vs. OSBRD (p = 0.028) | **0.012** | 0.731, 3, 149, p = 0.535 | 1.179, 1, p = 0.278 |

| | | | | | | | |
|---|---|---|---|---|---|---|---|
| **Age + Sex + BMI** | 3, 148 | 3.043 | **0.031** | HC vs. OSBRD (p = 0.018) | **0.011** | 0.742,3, 151, p = 0.529 | 1.193, 1, p = 0.275 |
| **Age + Sex + Tanner + BMI** | 3, 145 | 2.802 | **0.042** | HC vs. OSBRD (p = 0.026) | **0.012** | 0.677, 3, 149, p = 0.568 | 1.252, 1, p = 0.263 |
| | | **log(2-AG)** | | | | | |
| ***Covariates*** | **Df (factor ,error)** | **F value** | **p value** | **Post-hoc** | **Shapiro-Wilk (res)** | **Levene's Test (F, df1, df2, sig)** | **Breusch-Pagan (Chi-squared, df, sig)** |
| **Age** | 3, 150 | 4.344 | **0.006** | HC vs. BD-I (p = 0.006) | 0.11 | 0.823, 3, 151, p = 0.483 | 0.481, 1, p = 0.488 |
| **Sex** | 3, 150 | 4.369 | **0.006** | HC vs. BD-I (p = 0.006) | 0.096 | 0.785, 3, 151, p = 0.504 | 0.943, 1, p = 0.331 |
| **Tanner Stage** | 3, 148 | 4.986 | **0.003** | HC vs. BD-I (p = 0.003) | 0.094 | 0.570, 3, 149, p = 0.636 | 0.755, 1, p = 0.385 |
| **BMI** | 3, 151 | 4.479 | **0.005** | HC vs. BD-I (p = 0.005) | 0.113 | 0.636, 3, 151, p = 0.593 | 0.479, 1, p = 0.489 |
| **Age + Sex** | 3, 149 | 4.34 | **0.006** | HC vs. BD-I (p = 0.008) | 0.114 | 0.861, 3, 151, p = 0.463 | 0.631, 1, p = 0.427 |
| **Age + Tanner** | 3, 147 | 5.144 | **0.002** | HC vs. BD-I (p = 0.005), BD-I vs. BD-II (p = 0.036) | 0.101 | 0.725, 3, 149, p = 0.538 | 0.449, 1, p = 0.503 |
| **Age + BMI** | 3, 149 | 4.471 | **0.005** | HC vs. BD-I (p = 0.007) | 0.14 | 0.693, 3, 151, p = 0.557 | 0.199, 1, p = 0.656 |
| **Age + Sex + Tanner** | 3, 146 | 5.126 | **0.002** | HC vs. BD-I (p = 0.005), BD-I vs. BD-II (p = 0.037) | 0.093 | 0.632, 3, 149, p = 0.595 | 0.208.1, p = 0.649 |
| **Age + Sex + BMI** | 3, 148 | 4.461 | **0.005** | HC vs. BD-I (p = 0.007) | 0.148 | 0.730, 3, 151, p = 0.536 | 0.296, 1, p = 0.586 |
| **Age + Sex + Tanner + BMI** | 3, 145 | 5.287 | **0.002** | HC vs. BD-I (p = 0.004), BD-I vs. BD-II (p = 0.039) | 0.097 | 0.520, 3, 149, p = 0.669 | 0.041, 1, p = 0.839 |

**Table S1.** Sensitivity analysis assessing the inclusion of different covariates in HC and BD subtype stratified endocannabinoid level analysis in youth BD cohort. F-value is the test statistic associated with parametric ANCOVA. p-value is the p-value associated with the F-statistic. Post-hoc testing is Bonferroni corrected. The absence of an entry indicates no comparisons reached significance. Shapiro-wilk(res) shows the p-value associated with the distribution of residuals after inclusion of covariates; a p-value $< 0.05$ is considered significant and indicates that residuals are not normally distributed. Levene’s test indicates results from Levene’s test for equality of variances; a p-value $< 0.05$ is considered significant and indicates that variances are not equal between groups. Breusch-Pagan indicates results from Breusch-Pagan test to measure heteroskedasticity; a p-value $< 0.05$ is considered significant and indicates that heteroskedasticity is present in the linear regression model.

**Table S2.** Sensitivity analysis: Quade non parametric ANCOVA for youth-BD plasma endocannabinoids (logDHEA and logAEA).

| | | **log(DHEA)** | | | |
|---|---|---|---|---|---|
| ***Covariates*** | **Df (factor,error)** | **F value** | **p value** | **Post-hoc** | **Bonferroni-Corrected p-value** |
| **Age** | 3, 148 | 0.577 | 0.631 | - | - |
| **Sex** | 3, 148 | 0.565 | 0.639 | - | - |
| **Tanner Stage** | 3, 146 | 0.557 | 0.645 | - | - |
| **BMI** | 3, 148 | 0.248 | 0.863 | - | - |
| **Age + Sex** | 3, 148 | 0.551 | 0.648 | - | - |
| **Age + Tanner** | 3, 146 | 0.55 | 0.649 | - | - |
| **Age + BMI** | 3, 148 | 0.263 | 0.852 | - | - |
| **Age + Sex + Tanner** | 3, 146 | 0.551 | 0.648 | - | - |
| **Age + Sex + BMI** | 3, 148 | 0.249 | 0.862 | - | - |
| **Age + Sex + Tanner + BMI** | 3, 146 | 0.226 | 0.878 | - | - |
| | | **log(AEA)** | | | |
| ***Covariates*** | **Df (factor,error)** | **F value** | **p value** | **Post-hoc** | **Bonferroni-Corrected p-value** |
| **Age** | 3, 151 | 2.555 | 0.058 | HC vs. OSBRD ($t = 2.759$, $p = 0.007$) | $p = \mathbf{0.042}$ |
| **Sex** | 3, 151 | 2.323 | 0.077 | HC vs. OSBRD ($t = 2.614$, $p = 0.010$) | $p = 0.06$ |
| **Tanner Stage** | 3, 149 | 1.991 | 0.118 | HC vs. OSBRD ($t = 2.424$, $p = 0.017$) | $p = 0.102$ |
| **BMI** | 3, 151 | 2.259 | 0.084 | HC vs. OSBRD ($t = 2.590$, $p = 0.011$) | $p = 0.066$ |
| **Age + Sex** | 3, 151 | 2.561 | 0.057 | HC vs. OSBRD ($t = 2.762$, $p = 0.006$) | $p = \mathbf{0.036}$ |
| **Age + Tanner** | 3, 149 | 2.298 | 0.08 | HC vs. OSBRD ($t = 2.623$, $p = 0.010$) | $p = 0.06$ |
| **Age + BMI** | 3, 151 | 2.536 | 0.059 | HC vs. OSBRD ($t = 2.750$, $p = 0.007$) | $p = \mathbf{0.042}$ |
| **Age + Sex + Tanner** | 3, 149 | 2.247 | 0.085 | HC vs. OSBRD ($t = 2.593$, $p = 0.010$) | $p = 0.060$ |
| **Age + Sex + BMI** | 3, 151 | 2.543 | 0.058 | HC vs. OSBRD ($t = 2.753$, $p = 0.007$) | $p = \mathbf{0.042}$ |
| **Age + Sex + Tanner + BMI** | 3, 149 | 2.25 | 0.085 | HC vs. OSBRD ($t = 2.594$, $p = 0.010$) | $p = 0.060$ |

**Table S2.** Sensitivity analysis assessing the inclusion of different covariates in HC and BD subtype stratified endocannabinoid level analysis in youth BD cohort. F-value is the test statistic associated with Quade nonparametric ANCOVA. p-value is the p-value associated with the F-statistic. Post-hoc testing is not corrected for multiple comparisons. The absence of an entry indicates that no post-hoc comparisons reached significance. Bonferroni-corrected p-value was calculated by multiply the raw p-values by 6 (the number of comparisons made in each post-hoc test).

**Table S3.** Sensitivity testing for linear regression analysis including different combinations of predictors in individuals experiencing clinically significant manic symptoms at the time of blood draw (MRS $\geq$ 12).

| | **Current MRS (n = 28, MRS $\geq$ 12): log-2-AG** | | | |
|---|---|---|---|---|
| ***Predictors*** | **Unstandardized B** | **Beta (Standardized)** | **t** | **p value** |
| **log2AG** | 5.13 | 0.436 | 2.519 | **0.018** |
| **Age** | -0.683 | -0.183 | -0.969 | 0.341 |
| **Sex** | 0.29 | 0.016 | 0.085 | 0.933 |
| **BMI** | -0.179 | -0.155 | -0.815 | 0.422 |
| **Tanner Stage** | -1.697 | -0.213 | -1.114 | 0.275 |
| **log2AG + Age** [a] | 5.372 | 0.457 | 2.255 | **0.033** |
| **log2AG + Sex** [a] | 5.891 | 0.501 | 2.719 | **0.012** |
| **log2AG + BMI** [a] | 4.968 | 0.422 | 2.345 | **0.027** |
| **log2AG + Tanner** [a] | 4.475 | 0.393 | 1.748 | 0.093 |
| **log2AG + Age + Sex** [a] | 6.043 | 0.514 | 2.439 | **0.022** |
| **log2AG + Age + BMI** [a] | 5.267 | 0.448 | 2.161 | **0.04** |
| **log2AG + Age + Tanner** [a] | 4.561 | 0.4 | 1.67 | 0.108 |
| **log2AG + Age + Sex + BMI** [a] | 6.015 | 0.512 | 2.408 | **0.024** |
| **log2AG + Age + Sex + Tanner** [a] | 3.543 | 0.311 | 1.323 | 0.199 |
| **log2AG + Age + Sex + BMI + Tanner** [a] | 3.626 | 0.318 | 1.328 | 0.198 |
| | **Current MRS (n = 28, MRS $\geq$ 12): log-AEA** | | | |
| **logAEA** | 5.199 | 0.341 | 1.886 | 0.07 |
| **Age** | -0.683 | -0.183 | -0.969 | 0.341 |
| **Sex** | 0.29 | 0.016 | 0.085 | 0.933 |
| **BMI** | -0.179 | -0.155 | -0.815 | 0.422 |
| **Tanner Stage** | -1.697 | -0.213 | -1.114 | 0.275 |
| **logAEA + Age** [b] | 4.816 | 0.316 | 1.683 | 0.104 |
| **logAEA + Sex** [b] | 5.228 | 0.343 | 1.851 | 0.076 |
| **logAEA + BMI** [b] | 5.387 | 0.353 | 1.948 | 0.062 |
| **logAEA + Tanner** [b] | 4.22 | 0.291 | 1.553 | 0.133 |
| **logAEA + Age + Sex** [b] | 4.79 | 0.314 | 1.62 | 0.118 |
| **logAEA + Age + BMI** [b] | 5.133 | 0.337 | 1.768 | 0.089 |
| **logAEA + Age + Tanner** [b] | 4.165 | 0.288 | 1.475 | 0.153 |
| **logAEA + Age + Sex + BMI** [b] | 5.002 | 0.328 | 1.68 | 0.106 |
| **logAEA + Age + Sex + Tanner** [b] | 2.544 | 0.176 | 0.816 | 0.39 |
| **logAEA + Age + Sex + BMI + Tanner** [b] | 2.755 | 0.19 | 0.925 | 0.365 |

[a] Unstandardized B, Beta (standardized), t and p-values indicated are for log-2-AG.

[b] Unstandardized B, Beta (standardized), t and p-values indicated are for log-AEA.

**Table S4. FACE-BD: Covariates included for each clinical endpoint tested.**

| Clinical Endpoint | Covariates |
| --- | --- |
| Lifetime Manic Episodes | Disease years, Sex, BMI |
| Age of Onset | Sex |
| Lifetime Depressive Episodes | Disease years |
| Lifetime Mixed Episodes | Disease years, Sex |
| Lifetime Hypomanic Episodes | Disease years |
| Young Mania Rating Scale (YMRS) | Age |
| Montgomery-Åsberg Depression Rating Scale (MADRS) | None |

**Table S4.** Covariates included in ANCOVA analysis for association of *DAGLA* variant carrier status and clinical endpoints listed. Covariates included in linear models were assessed by measuring correlations between covariates of interest that were decided upon *a priori* (disease years/age, sex, BMI). Covariates included were those independent variables that had either a significant Pearson or Spearman correlation with the dependent variable (clinical endpoint).

**Table S5. Lifetime manic episodes: linear model results.**

| SNP | Type | N | Beta | SE | df | 95% CI | p-value | FDR |
|---|---|---|---|---|---|---|---|---|
| rs198426 | BD-I | 268 | 0.355 | 0.114 | 268 | 0.130 to 0.580 | 0.0020 | **0.0241** |
| rs198441 | BD-I | 268 | 0.374 | 0.116 | 268 | 0.146 to 0.601 | 0.0013 | **0.0241** |
| rs12805732 | BD-I | 268 | 0.354 | 0.122 | 268 | 0.115 to 0.594 | 0.0038 | **0.0307** |
| rs2017861 | BD-I | 268 | -0.171 | 0.123 | 268 | -0.412 to 0.071 | 0.1662 | 0.7976 |
| rs438274.420957 | BD-I | 268 | -0.168 | 0.119 | 268 | -0.402 to 0.066 | 0.1596 | 0.7976 |
| rs198457 | BD-I | 268 | -0.019 | 0.14 | 268 | -0.295 to 0.257 | 0.8935 | 0.9776 |
| rs198457 | BD-II | 264 | -0.006 | 0.134 | 264 | -0.269 to 0.257 | 0.9656 | 0.9776 |
| rs198457 | BD-NOS | 35 | 0.294 | 0.366 | 35 | -0.425 to 1.012 | 0.4224 | 0.9776 |
| rs2017861 | BD-II | 264 | 0.004 | 0.123 | 264 | -0.237 to 0.244 | 0.9776 | 0.9776 |
| rs2017861 | BD-NOS | 35 | 0.294 | 0.284 | 35 | -0.264 to 0.852 | 0.3005 | 0.9776 |
| rs438274.420957 | BD-II | 264 | 0.006 | 0.115 | 264 | -0.221 to 0.233 | 0.9575 | 0.9776 |
| rs438274.420957 | BD-NOS | 35 | -0.026 | 0.314 | 35 | -0.642 to 0.590 | 0.9347 | 0.9776 |
| rs198439. | BD-I | 268 | -0.088 | 0.117 | 268 | -0.319 to 0.142 | 0.4531 | 0.9776 |
| rs198439. | BD-II | 264 | 0.011 | 0.112 | 264 | -0.210 to 0.232 | 0.9213 | 0.9776 |
| rs198439. | BD-NOS | 35 | -0.09 | 0.321 | 35 | -0.720 to 0.540 | 0.7787 | 0.9776 |
| rs198424 | BD-I | 268 | -0.117 | 0.12 | 268 | -0.352 to 0.118 | 0.3275 | 0.9776 |
| rs198424 | BD-II | 264 | 0.007 | 0.116 | 264 | -0.220 to 0.234 | 0.9509 | 0.9776 |
| rs198424 | BD-NOS | 35 | -0.026 | 0.314 | 35 | -0.642 to 0.591 | 0.9344 | 0.9776 |
| rs12805732 | BD-II | 263 | 0.083 | 0.12 | 263 | -0.152 to 0.318 | 0.4893 | 0.9776 |
| rs12805732 | BD-NOS | 35 | 0.13 | 0.337 | 35 | -0.531 to 0.791 | 0.6992 | 0.9776 |
| rs198426 | BD-II | 264 | 0.053 | 0.112 | 264 | -0.166 to 0.272 | 0.6353 | 0.9776 |
| rs198426 | BD-NOS | 35 | 0.153 | 0.351 | 35 | -0.536 to 0.842 | 0.6634 | 0.9776 |

| | | | | | | | | |
|---|---|---|---|---|---|---|---|---|
| rs198441 | BD-II | 264 | 0.061 | 0.111 | 264 | -0.157 to 0.280 | 0.5821 | 0.9776 |
| rs198441 | BD-NOS | 35 | 0.099 | 0.351 | 35 | -0.591 to 0.789 | 0.7778 | 0.9776 |

**Table S5.** Type-specific associations between lifetime manic episodes and SNP allele dosage incorporated as an additive model, and adjusted for number of disease years, sex and BMI. N = sample size per linear regression, Beta = estimated change in number of lifetime manic episodes per additional effect allele, SE = standard error of the estimated effect, df = degrees of freedom, 95% CI = 95% confidence interval, p-value = unadjusted p-value, FDR = Benjamini-Hochberg adjusted p-value.

**Table S6. Patient demographics of samples used for iPSC generation.**

| | **HC** | **BD** |
|---|---|---|
| **Age** | 43.3 ± 9.03 | 44.33 ± 10.40 |
| **Sex** | Female | Female |
| **BMI** | 23.67 ± 0.99 | 29.71 ± 2.87 |
| | **BD Diagnosis Characteristics** | |
| **Lithium Responders** | N/A | 1 |
| **BD-I** | N/A | 2 |
| **BD-II** | N/A | 1 |

**Table S7. *DAGLA* variant carrier status in BD samples used for iPSC generation.**

| Line | rs12805732 | rs198457 | rs2017861 | rs198426 | rs438274 | rs420957 | rs198441 | rs198439 | rs198424 |
|---|---|---|---|---|---|---|---|---|---|
| **HC 2** | | | | | | | | +/+ | |
| **HC 3** | | | | | | | | +/+ | |
| **HC 4** | -/+ | -/+ | -/+ | -/+ | -/+ | -/+ | -/+ | -/+ | -/+ |
| **BD 1** | +/+ | +/+ | +/+ | +/+ | +/+ | +/+ | +/+ | | +/+ |
| **BD 2** | -/+ | -/+ | -/+ | +/+ | +/+ | +/+ | +/+ | | +/+ |
| **BD 3** | -/+ | -/+ | -/+ | -/+ | -/+ | -/+ | -/+ | -/+ | -/+ |

**Table S7.** +/- indicates that the individual carries one copy of the reference allele and one copy of the alternative allele. +/+ indicates that the individual carries two copies of the alternative allele. No marking indicates that both allele copies are the reference allele.

**Table S8. Average ΔCt ± S.D. values for HC and BD neurons in all genes tested in dopamine and serotonin gene expression array.**

| | HC | BD | Notes |
|---|---|---|---|
| **ADCY1** | 5.85 ± 1.13 | 6.63 ± 2.64 | |
| **ADCY2** | 5.85 ± 1.79 | 6.59 ± 2.82 | |
| **ADCY3** | 5.22 ± 0.46 | 5.39 ± 0.82 | |
| **ADCY5** | 7.99 ± 0.68 | 8.46 ± 1.81 | |
| **ADRB1** | 13.40 ± 1.32 | 12.06 ± 1.80 | |
| **ADRB2** | 9.26 ± 1.20 | 9.49 ± 0.98 | |
| **AKT1** | 4.48 ± 0.50 | 4.38 ± 0.68 | |
| **AKT2** | 3.92 ± 0.74 | 4.08 ± 0.36 | |
| **AKT3** | 4.23 ± 0.90 | 4.47 ± 1.16 | |
| **ALOX12** | 10.57 ± 0.78 | 10.54 ± 1.20 | |
| **APP** | -0.54 ± 0.79 | -0.44 ± 0.92 | |
| **ARRB1** | 4.98 ± 0.81 | 5.15 ± 1.40 | |
| **ARRB2** | 4.58 ± 0.47 | 5.02 ± 1.23 | |
| **BDNF** | 7.57 ± 2.09 | 6.61 ± 1.90 | |
| **CASP3** | 3.74 ± 0.57 | 4.06 ± 0.54 | |
| **CDK5** | 4.99 ± 0.71 | 5.10 ± 1.00 | |
| **COMT** | 2.59 ± 1.10 | 3.15 ± 0.63 | |
| **CREB1** | 4.76 ± 0.71 | 4.86 ± 0.65 | |
| **CYP2D6** | 5.51 ± 0.74 | 5.07 ± 1.27 | |
| **DBH** | 7.65 ± 1.09 | 7.30 ± 1.53 | |
| **DDC** | 6.85 ± 1.85 | 6.65 ± 2.09 | |
| **DRD1** | 8.02 ± 2.44 | 8.81 ± 2.45 | |
| **DRD2** | 6.36 ± 1.08 | 6.02 ± 1.88 | |
| **DRD3** | 15.77 ± 2.16 | 15.48 ± 1.28 | Not detected in 1 BD sample |
| **DRD4** | 7.69 ± 0.87 | 7.97 ± 0.82 | |
| **DRD5** | 9.89 ± 1.21 | 10.45 ± 1.79 | |
| **DUSP1** | 3.84 ± 0.60 | 3.31 ± 0.56 | |
| **EPHB1** | 5.32 ± 1.25 | 5.89 ± 2.31 | |
| **FOS** | 3.32 ± 0.85 | 2.94 ± 0.48 | |
| **GDNF** | 10.87 ± 1.03 | 10.80 ± 1.02 | Not detected in 1 BD sample |
| **GFAP** | 5.62 ± 3.94 | 8.29 ± 3.61 | |
| **GRK2 (ADRBK1)** | 3.71 ± 0.72 | 3.86 ± 0.55 | |
| **GRK3 (ADRBK2)** | 4.58 ± 0.79 | 4.71 ± 1.43 | |
| **GRK4** | 6.20 ± 0.78 | 6.37 ± 1.26 | |
| **GRK5** | 5.35 ± 0.60 | 5.36 ± 0.69 | |
| **GRK6** | 5.06 ± 0.16 | 5.26 ± 0.54 | |
| **GSK3A** | 3.81 ± 0.70 | 4.01 ± 0.96 | |
| **GSK3B** | 3.09 ± 0.44 | 3.18 ± 0.99 | |

| | | | |
|---|---|---|---|
| **HTR1A** | 10.87 ± 2.03 | 13.32 ± 2.44 | Not detected in 2 samples/group |
| **HTR1B** | 9.92 ± 0.97 | 9.75 ± 1.51 | |
| **HTR1D** | 9.35 ± 1.74 | 9.91 ± 1.13 | |
| **HTR1E** | 7.96 ± 1.14 | 8.78 ± 1.79 | |
| **HTR1F** | 13.53 ± 1.59 | 15.40 ± 1.26 | Not detected in 1 sample/group |
| **HTR2A** | 6.95 ± 1.12 | 7.49 ± 1.76 | |
| **HTR2B** | 8.27 ± 2.34 | 7.76 ± 1.14 | |
| **HTR2C** | 7.37 ± 2.00 | 7.68 ± 2.43 | |
| **HTR3A** | 10.12 ± 1.15 | 10.14 ± 3.04 | |
| **HTR3B** | 13.96 ± 1.27 | 13.36 ± 2.15 | Not detected in 2 samples/group |
| **HTR4** | 10.88 ± 1.42 | 12.20 ± 2.12 | |
| **HTR5A** | 8.40 ± 1.74 | 9.12 ± 3.13 | |
| **HTR6** | 11.18 ± 1.07 | 10.99 ± 2.36 | |
| **HTR7** | 9.17 ± 1.75 | 8.91 ± 2.84 | |
| **ITPR1** | 5.87 ± 0.67 | 5.65 ± 0.61 | |
| **MAOA** | 5.72 ± 1.19 | 6.56 ± 1.58 | |
| **MAOB** | 4.04 ± 2.21 | 4.19 ± 1.74 | |
| **MAPK1** | 3.19 ± 0.72 | 3.38 ± 0.80 | |
| **NR4A1** | 5.84 ± 1.44 | 5.46 ± 0.91 | |
| **NR4A3** | 5.94 ± 1.98 | 6.24 ± 0.98 | |
| **PDE10A** | 3.23 ± 0.62 | 3.34 ± 1.05 | |
| **PDE4A** | 8.96 ± 1.36 | 9.70 ± 2.61 | |
| **PDE4B** | 2.86 ± 1.11 | 3.18 ± 0.66 | |
| **PDE4C** | 7.57 ± 0.86 | 7.74 ± 2.02 | |
| **PDE4D** | 4.63 ± 1.07 | 4.59 ± 0.81 | |
| **PDYN** | 10.60 ± 1.84 | 9.90 ± 1.92 | Not detected in 1 BD sample |
| **PIK3CA** | 5.22 ± 0.90 | 5.12 ± 0.84 | |
| **PIK3CG** | N/A | N/A | Not detected in 4 samples/group |
| **PLA2G5** | N/A | N/A | Not detected in 4 samples/group |
| **PLCB1** | 6.05 ± 1.24 | 5.93 ± 1.15 | |
| **PLCB2** | 10.41 ± 1.59 | 10.54 ± 1.37 | |
| **PLCB3** | 5.51 ± 0.49 | 5.31 ± 0.66 | |
| **PPP1R1B** | 7.01 ± 1.47 | 7.46 ± 1.04 | |
| **PRKACA** | 3.19 ± 0.76 | 3.30 ± 1.06 | |
| **PTGS2** | 8.85 ± 1.19 | 7.40 ± 1.18 | |
| **SLC18A1** | 7.36 ± 2.46 | 6.50 ± 2.37 | |
| **SLC18A2** | 7.5 ± 1.27 | 6.44 ± 1.56 | |
| **SLC6A3** | 12.19 ± 1.88 | 12.50 ± 2.04 | |
| **SLC6A4** | 10.61 ± 1.69 | 10.37 ± 1.60 | |
| **SNCA** | 3.87 ± 1.02 | 4.17 ± 1.53 | |
| **SNCAIP** | 4.19 ± 1.46 | 4.56 ± 1.06 | |
| **SYN2** | 5.16 ± 0.74 | 5.55 ± 2.27 | |
| **TDO2** | 7.51 ± 2.05 | 7.30 ± 1.87 | |

| | | |
|---|---|---|
| **TH** | 4.44 ± 1.30 | 4.55 ± 2.77 |
| **TPH1** | 3.96 ± 3.05 | 3.14 ± 3.07 |
| **TPH2** | 9.59 ± 1.38 | 9.56 ± 2.22 |

**Table S8.** ΔCt values calculated as Cq (gene of interest) – Cq (average of 5 housekeeping genes). Data represents n = 1 technical replicate per gene, with n = 3 independent differentiations per cell line. Data in table is presented without the removal of any outliers.

**Table S9. Arachidonic acid lipid mediators which were detectable in dopamine neuron samples.**

| Analyte |
| --- |
| 15(S)-HpEPE |
| 8(S) - HETrE |
| 13(S)-HpOTrE |
| 20-carboxy Leukotriene B4 |
| 15(S)-HETrE |
| 9(S)-HOTrE |
| 13(S)-HpOTrE(y) |
| 9-Nitrooleate |
| 9-OxoODE |
| 5,6-dehydro Arachidonate |
| Delta12-PGJ2 |
| 13,14-dihydro-19(R)-hydroxy PGE1 |
| 2,3-dinor-8-iso PGF2$\alpha$ |
| 13-epi-12-oxo Phytodienoic Acid |
| 5,6-DHET |
| 6,15-diketo-13,14-dihydro PGF1$\alpha$ |
| 2,3-dinor Thromboxane B1 |
| 2,3-dinor PGE1 |
| 13(S)-HOTrE |
| 5,6-DHET lactone |
| 8,9-DHET |
| 2,3-dinor-11B-PGF2$\alpha$ |
| 11,12-DHET |
| 20-hydroxy Leukotriene |
| 13(S)-HOTrE(gamma) |
| Carboxylic Thrombaxane A2 |
| 14,15-DHET |
| 5(S),6(S)-DiHETE |
| 2,3-dinor-6-keto PGF1$\alpha$ |
| 19(R)-hydroxy PGA2 |
| 19(R)-hydroxy PGE1 |
| 5(S),15(S)-DiHETE |
| 15(R),19(R)-hydroxyPGE1 |
| 5-iPF2a-VI |
| 8-iso-15-keto PGE2 |
| 8(S),15(S)-DiHETE |
| 19(R)-hydroxy PGE2 |
| 19(R)-hydroxy PGF1$\alpha$ |

| |
|---|
| 8-iso-13,14-dihrdro-15-keto PGF2α |
| 12-epi Leukotriene B3 |
| 15(R),19(R)-hydroxy PGE2 |
| 8-iso-15keto PGF2α |
| 12-epi Leukotriene B4 |
| 20-hydroxy PGE2 |
| Leukotriene F4 |
| 5(S),6(R)-Lipoxin A4 |
| 5-OxoETE |
| 5(S)-HpETE |
| 20-hydroxy PGF2α |
| 12-OxoETE |
| 11b-PGE2 |
| tetranor-12(R)-HETE |
| () 12-HpETE |
| 15(R),19(R)-hydroxy PGF2α |
| 15-OxoETE |
| PGK1 |
| tetranor-PGEM |
| 19(R)-hydroxy PGF2α |
| PGH2 |
| 16,16-dimethylPGE2 |
| 6-trans Leukotriene B4 |
| PGK2 |
| PGE2-p benzamidophenylester |
| TXB2 |
| PGE2 |
| 8-Iso |
| PGF2α |
| 6-Keto PGF1α |
| PGD2 |
| 11DHy-TXB2 |
| LXA4 |
| LTB4 |
| PGJ2 |
| 12-HETE |
| AA |
| 5-HETE |
| 8-HETE |
| 9-HETE |
| 11-HETE |
| 15-HETE |

| |
| --- |
| 5,6-EET |
| 8,9EET |
| 11,12-EET |
| 14,15-EET |
| D17-6Keto-PGF1α |
| TXB3 |
| 8-Iso-PGF3α |
| PGF3α |
| PGE3 |
| PGD3 |
| 5-HEPE |
| 8HEPE |
| 11-HEPE |
| 12S-HEPE |
| 15S-HEPE |
| 17S-HDoHE |
| 17R-Resolvin |
| Resolvin-D1 |
| Resolvin-D2 |
| 10(S),17(S)-DiHDoHE(Protectin) |
| LTB5 |
| 8(9)-EpETE |
| 17(18)-EpETE |
| DHA |
| EPA |
| Resolvin E1 |
| 9-HEPE |
| 18-HEPE |
| LXA-5 |
| 4-HDoHE |
| 7-HDoHE |
| 14-HDoHE |
| 7(R)Marisin1 |
| 13-HDoHE |
| 20-HDoHE |
| 11-HEDE |
| 15-HEDE |
| 15(S)-HpEDE |
| 15-OxoEDE |
| 19,20-DiHDPA |
| 16(17)-EpDPE |
| 19(20)-EpDPE |
| 8-HDoHE |

| |
|---|
| 10-HDoHE |
| 11-HDoHE |
| 9,10-DiHOME |
| 14,15-DiHETE |
| 11-dehydroTXB3 |
| 17-trans-PGF3α |
| 9(S)-HpODE |
| 17,18-diHETE |
| 14(15)-EpETE |
| 10-Nitrooleate |
| 13(S)-HpODE |
| PGA3 |
| PGH1 |

**Table S9.** Arachidonic acid lipid mediators which were detectable in dopamine neuron samples. Green indicates that lipid was detected in 2 million cells using mass spectrometry, red indicate that lipid was not detected.

**Table S10. Media mixture ratio during differentiation days 5-10.**

| **Day, Ratio** (Knockout DMEM/N2B27) |
| --- |
| **Day 5 –** 90% / 10% |
| **Day 6 –** 75% / 25% |
| **Day 7 –** 50% / 50% |
| **Day 8 –** 40% / 60% |
| **Day 9 –** 30% / 70% |
| **Day 10 –** 10% / 90% |
| **Day 11** – 0% / 100% |

**Table S11. Antibodies used for immunofluorescence.**

| Primary Antibodies - Host | Product/Catalogue Number | Dilution Factor |
| --- | --- | --- |
| NURR1 - *Mouse* | PP-N1404-0C | 1:200 |
| FOXA2 - *Goat* | AF2400 | 1:100 |
| TH - *Mouse* | MAB318 | 1:500 |
| VGLUT2 - *Rabbit* | 135403 | 1:500 |
| NEUN – *Guinea Pig* | ABN90 | 1:250 |
| **Secondary Antibodies** | | |
| Anti-mouse 488 | A21202 | 1:500 |
| Anti-rabbit 555 | A31572 | 1:500 |
| Anti-goat 647 | A21447 | 1:500 |
| Anti-guinea pig 647 | A21450 | 1:500 |

**Data S1. (separate file)**
Supplementary_Data File_Powlowski.xlsx
